# Maternal adherence to vegetarian and plant-based diets during pregnancy and offspring cord blood DNA methylation: meta-analysis of epigenome-wide association studies

**DOI:** 10.64898/2026.12.03.26369519

**Authors:** Peiyuan Huang, Maria Carolina Borges, Kate Northstone, Christian M. Page, Anne-Lise Brantsæter, Richard Lundberg-Ulfsdotter, Kushan De Silva, Elisa Gallo, Joana Llauradó Pont, Sheryl Rifas-Shiman, Emma Casey, Terry Zhou, Anke Huels, Camille Lassale, Emily Oken, Marie-France Hivert, Magnus Domellöf, Christina E. West, Sophia Harlid, Stephanie J. London, Janine F. Felix, Gemma C. Sharp

## Abstract

**Background:** Vegetarian and plant-based diets have become increasingly prevalent in recent years, but their role in maternal and offspring health remains unclear. DNA methylation (DNAm) has been proposed as a mechanism linking prenatal exposures, including maternal diet, to offspring health. We aimed to examine offspring cord blood DNAm in relation to maternal adherence to vegetarian and plant-based diets during pregnancy.

**Methods:** Nine datasets from six cohorts in the Pregnancy And Childhood Epigenetics (PACE) Consortium contributed to this study. Using cohort-specific food frequency questionnaires, we defined five exposure variables: a primary exposure for vegetarianism (pesco-vegetarians, lacto-ovo-vegetarians, or vegans [“vegetarians”; N=159] vs. non-vegetarians [N=2,531]), an exploratory secondary exposure for full-vegetarianism (lacto-ovo-vegetarians or vegans [“full vegetarians”; N=70] vs. non-vegetarians [N=2,101]), and three continuous plant-based diet indices (N=5,777): overall (PDI), healthful (hPDI), and unhealthful (uPDI). Cord blood DNAm was measured on Illumina 450K or EPIC arrays. Cohort-level linear regression results, adjusted for cell-type composition, batch, and covariates, were combined by fixed-effects meta-analysis. Differentially methylated regions (DMRs) were identified from cohort-specific results and meta-analysed at region level. Top findings were followed up using functional analyses and lookups in publicly available resources.

**Results:** Across the five exposures, 44 CpGs reached p<1×10^−5^, with no CpG or annotated gene shared between exposures; four passed a 5% false discovery rate (FDR): one for the primary vegetarianism exposure (cg23084016, *ALOX5*), none for the secondary full-vegetarianism exposure, one for PDI (cg16173762, unannotated), none for hPDI, and two for uPDI (cg14972155, *ESM1*; cg26974062, *TXNIP*/*NBPF20*/*NBPF10*). At the 5% FDR threshold, region-level analysis identified 26, 202, 58, 70, and 351 DMRs across these five exposures, respectively, of which 17 met a Bonferroni-adjusted threshold. Twenty-seven genes, including *NFYA* and *CTSZ*, mapped to DMRs for more than one exposure. Functional analyses and lookups showed no strong signals for biological processes or pathways with perinatal health implications.

**Conclusions:** A few CpG-level and numerous regional cord blood DNAm signals were associated with maternal vegetarian and plant-based diets during pregnancy. Large, consistent associations were not observed, but power was limited, particularly for vegetarianism, and small effects cannot be excluded; replication in larger samples with robust exposure measurements is warranted.

## Background

Interest in diets dominated by plant foods has grown in recent years, reflected in dietary recommendations such as the EAT-Lancet Commission’s planetary health diet[1]. Vegetarian and plant-based diets, while often used interchangeably, represent distinct constructs. Vegetarian diets are defined by the exclusion of animal-derived foods, from the avoidance of meat or fish to complete abstention[2], whereas plant-based diets refer to the degree of adherence to patterns emphasising plant-derived foods while minimising, but not necessarily excluding, animal-based items[3].

In adults, vegetarian diets have been associated with lower risk of diabetes, ischaemic heart disease, and cancer[2,4]. Similarly, greater adherence to plant-based diet indices has been associated with lower risk of type 2 diabetes, cardiovascular disease, cancer, and all-cause mortality. These associations are stronger with the dietary indices that emphasise healthful plant foods[5]. However, evidence regarding associations of vegetarian or plant-based diets during pregnancy with maternal or child health remains inconclusive. Systematic reviews have identified lower offspring birthweight as the most frequently reported outcome associated with maternal vegetarian diets, while evidence regarding maternal anaemia, gestational diabetes mellitus (GDM), gestational hypertension, and preterm birth remains inconclusive[6,7]. For adherence to plant-based dietary patterns, a recent narrative review reports lower risks of GDM and hypertensive disorders of pregnancy, with mixed evidence regarding maternal anaemia and low birth weight in the offspring[8].

Compared with omnivorous diets, vegetarian diets have been associated with lower vitamin B_12_ and higher homocysteine concentrations[4]. These nutrients are involved in one-carbon metabolism and may thus influence fetal DNA methylation (DNAm)[9], as this pathway supplies the methyl groups used in DNAm and depends on dietary folate and other B vitamins, choline, betaine, and methionine[9,10]. Under the Developmental Origins of Health and Disease (DOHaD) framework, the intrauterine environment shapes long-term health trajectories through fetal programming[11,12], and DNAm has been proposed as a potential mechanism linking maternal exposures to later offspring health[13]. In addition, DNAm may act as a biomarker of prenatal exposures without necessarily mediating their effects on health[14]. Previous epigenome-wide association studies (EWAS) have reported associations of maternal body mass index (BMI) with offspring cord blood DNAm[15]; in addition, maternal plasma folate[16], vitamin B_12_ concentrations[17], iron status[18], caffeine intake[19], and Mediterranean diet adherence[20] have also been associated with differential methylation in offspring cord blood. To our knowledge, no study has systematically investigated whether vegetarian or plant-based dietary patterns during pregnancy are associated with differential cord blood DNAm in the offspring on an epigenome-wide scale.

In this study, we aimed to examine offspring cord blood DNAm in relation to maternal adherence to vegetarian and plant-based diets during pregnancy. Using harmonised EWAS results from multiple birth cohorts participating in the Pregnancy And Childhood Epigenetics (PACE) Consortium[21], we conducted an epigenome-wide meta-analysis, with the study design summarised in **Figure 1**.

**Figure 1.**
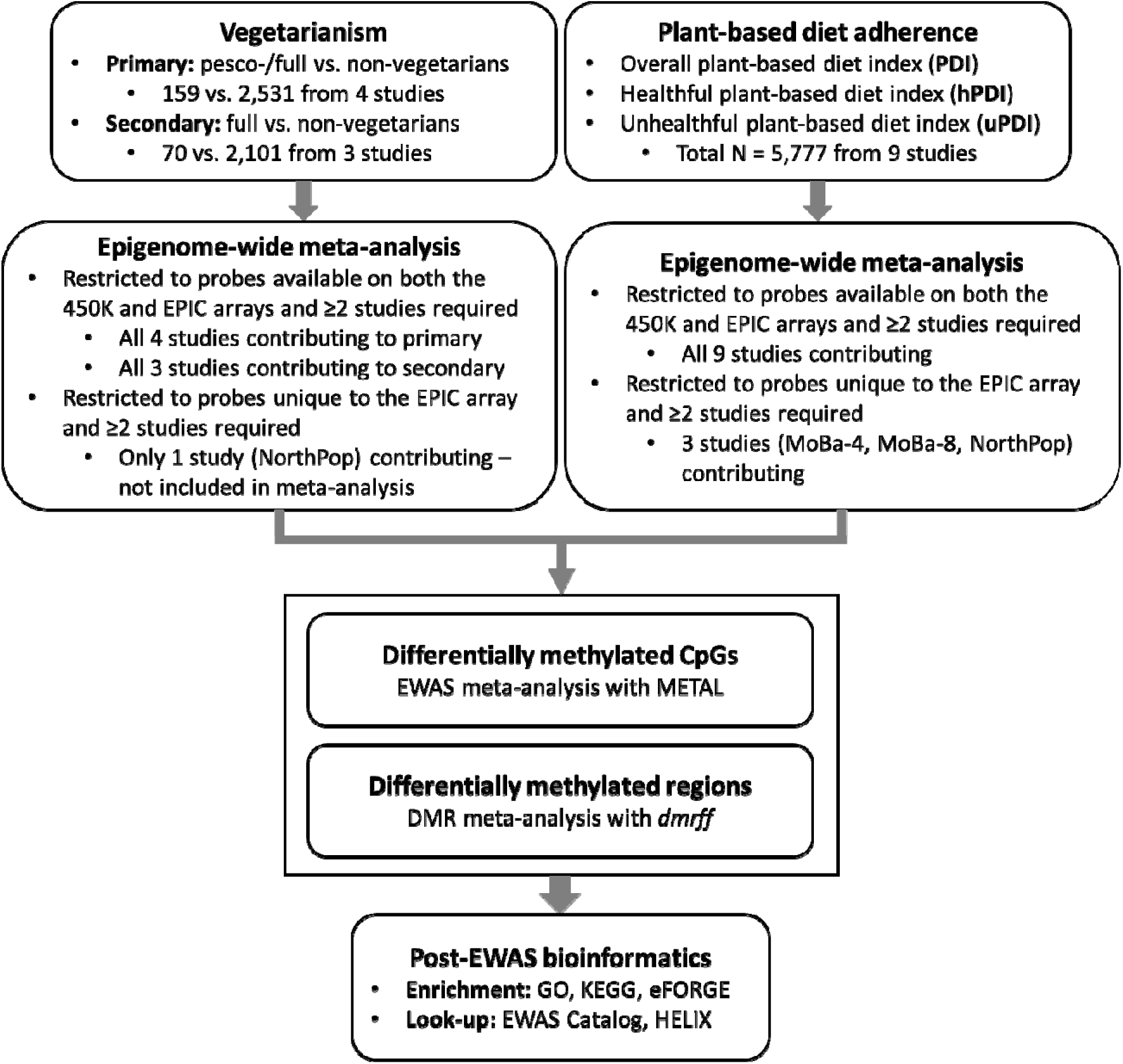
Overview of the study design. PDI, plant-based diet index. hPDI, healthful plant-based diet index. uPDI, unhealthful plant-based diet index. CpG, cytosine-phosphate-guanine. MoBa, Norwegian Mother, Father, and Child Cohort Study. FDR, false discovery rate. EWAS, epigenome-wide association study. DMR, differentially methylated region. GO, Gene Ontology. KEGG, Kyoto Encyclopedia of Genes and Genomes. eFORGE, experimentally derived Functional element Overlap analysis of ReGions from EWAS. HELIX, the Human Early Life Exposome consortium.

## Methods

### Study population and contributing cohorts

This study was conducted as part of the PACE Consortium[21], including nine datasets from six population-based birth/pre-birth cohorts that contributed data on both cord blood DNAm and maternal diet during pregnancy. These cohorts were the Avon Longitudinal Study of Parents and Children (ALSPAC, United Kingdom)[22,23], the Generation R Study (the Netherlands)[24], INfancia y Medio Ambiente (INMA, Spain)[25], the Norwegian Mother, Father, and Child Cohort Study (MoBa, Norway; including four non-overlapping subsets: MoBa-1, MoBa-2, MoBa-4, and MoBa-8; see details of each dataset at: https://github.com/folkehelseinstituttet/mobagen/wiki/Methylation#individual-datasets)[26–28], NorthPop Birth Cohort Study (NorthPop, Sweden)[29], and Project Viva (United States)[30] (**Table 1**).

**Table 1.**
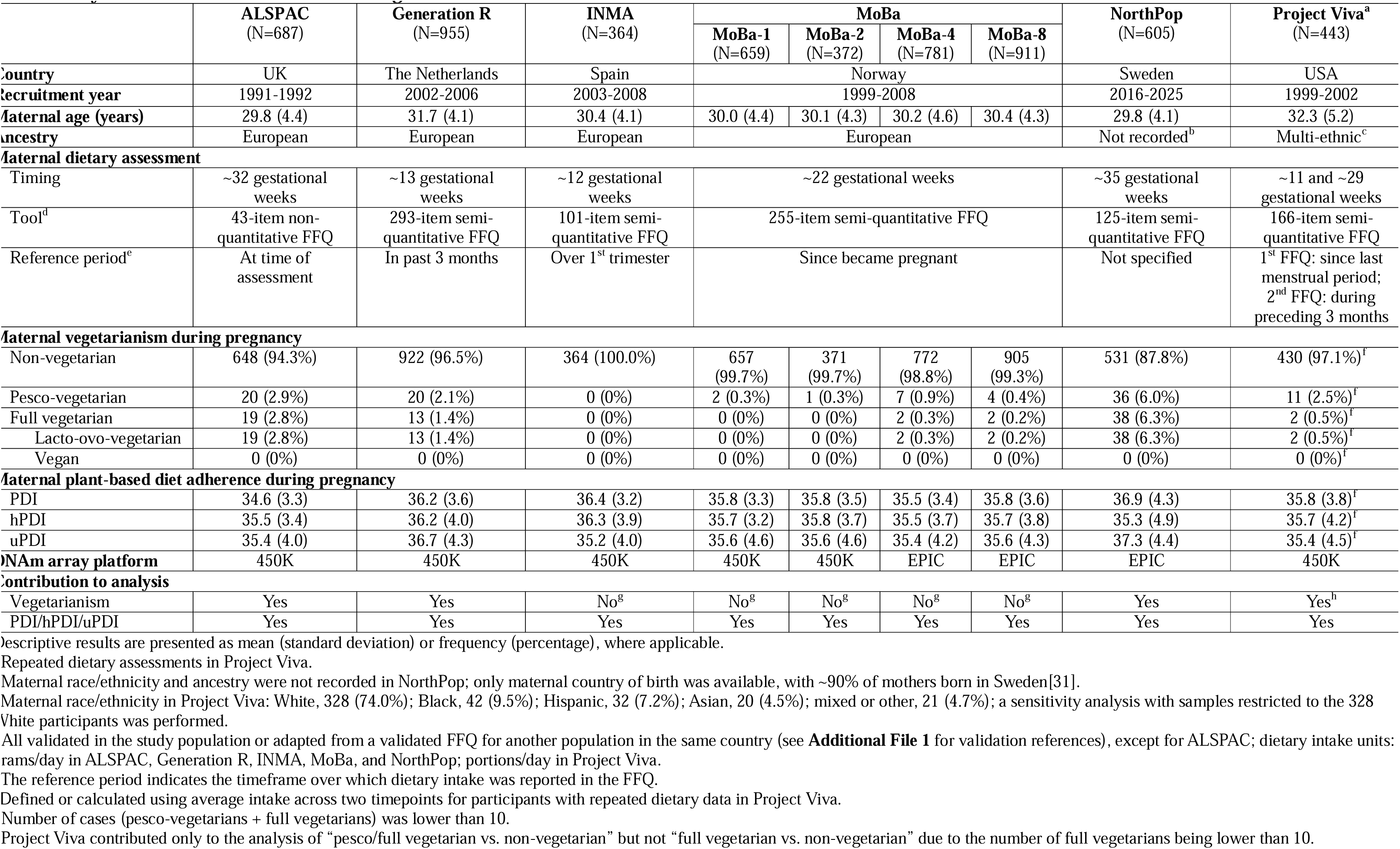
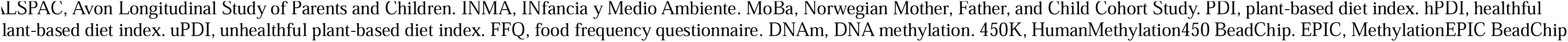
Key characteristics of the contributing studies.

|  | **ALSPAC**<br>(N=687) | **Generation R**<br>(N=955) | **INMA**<br>(N=364) | **MoBa** |  |  |  | **NorthPop**<br>(N=605) | **Project Viva<sup>a</sup>**<br>(N=443) |
|  |  |  |  | **MoBa-1**<br>(N=659) | **MoBa-2**<br>(N=372) | **MoBa-4**<br>(N=781) | **MoBa-8**<br>(N=911) |  |  |
|---|---|---|---|---|---|---|---|---|---|
| **Country** | UK | The Netherlands | Spain | Norway |  |  |  | Sweden | USA |
| **Recruitment year** | 1991-1992 | 2002-2006 | 2003-2008 | 1999-2008 |  |  |  | 2016-2025 | 1999-2002 |
| **Maternal age (years)** | 29.8 (4.4) | 31.7 (4.1) | 30.4 (4.1) | 30.0 (4.4) | 30.1 (4.3) | 30.2 (4.6) | 30.4 (4.3) | 29.8 (4.1) | 32.3 (5.2) |
| **Ancestry** | European | European | European | European |  |  |  | Not recorded<sup>b</sup> | Multi-ethnic<sup>c</sup> |
| **Maternal dietary assessment** |  |  |  |  |  |  |  |  |  |
| Timing | ~32 gestational weeks | ~13 gestational weeks | ~12 gestational weeks | ~22 gestational weeks |  |  |  | ~35 gestational weeks | ~11 and ~29 gestational weeks |
| Tool<sup>d</sup> | 43-item non-quantitative FFQ | 293-item semi-quantitative FFQ | 101-item semi-quantitative FFQ | 255-item semi-quantitative FFQ |  |  |  | 125-item semi-quantitative FFQ | 166-item semi-quantitative FFQ |
| Reference period<sup>e</sup> | At time of assessment | In past 3 months | Over 1<sup>st</sup> trimester | Since became pregnant |  |  |  | Not specified | 1<sup>st</sup> FFQ: since last menstrual period; 2<sup>nd</sup> FFQ: during preceding 3 months |
| **Maternal vegetarianism during pregnancy** |  |  |  |  |  |  |  |  |  |
| Non-vegetarian | 648 (94.3%) | 922 (96.5%) | 364 (100.0%) | 657 (99.7%) | 371 (99.7%) | 772 (98.8%) | 905 (99.3%) | 531 (87.8%) | 430 (97.1%)<sup>f</sup> |
| Pesco-vegetarian | 20 (2.9%) | 20 (2.1%) | 0 (0%) | 2 (0.3%) | 1 (0.3%) | 7 (0.9%) | 4 (0.4%) | 36 (6.0%) | 11 (2.5%)<sup>f</sup> |
| Full vegetarian | 19 (2.8%) | 13 (1.4%) | 0 (0%) | 0 (0%) | 0 (0%) | 2 (0.3%) | 2 (0.2%) | 38 (6.3%) | 2 (0.5%)<sup>f</sup> |
| Lacto-ovo-vegetarian | 19 (2.8%) | 13 (1.4%) | 0 (0%) | 0 (0%) | 0 (0%) | 2 (0.3%) | 2 (0.2%) | 38 (6.3%) | 2 (0.5%)<sup>f</sup> |
| Vegan | 0 (0%) | 0 (0%) | 0 (0%) | 0 (0%) | 0 (0%) | 0 (0%) | 0 (0%) | 0 (0%) | 0 (0%)<sup>f</sup> |
| **Maternal plant-based diet adherence during pregnancy** |  |  |  |  |  |  |  |  |  |
| PDI | 34.6 (3.3) | 36.2 (3.6) | 36.4 (3.2) | 35.8 (3.3) | 35.8 (3.5) | 35.5 (3.4) | 35.8 (3.6) | 36.9 (4.3) | 35.8 (3.8)<sup>f</sup> |
| hPDI | 35.5 (3.4) | 36.2 (4.0) | 36.3 (3.9) | 35.7 (3.2) | 35.8 (3.7) | 35.5 (3.7) | 35.7 (3.8) | 35.3 (4.9) | 35.7 (4.2)<sup>f</sup> |
| uPDI | 35.4 (4.0) | 36.7 (4.3) | 35.2 (4.0) | 35.6 (4.6) | 35.6 (4.6) | 35.4 (4.2) | 35.6 (4.3) | 37.3 (4.4) | 35.4 (4.5)<sup>f</sup> |
| **DNAm array platform** | 450K | 450K | 450K | 450K | 450K | EPIC | EPIC | EPIC | 450K |
| **Contribution to analysis** |  |  |  |  |  |  |  |  |  |
| Vegetarianism | Yes | Yes | No<sup>g</sup> | No<sup>g</sup> | No<sup>g</sup> | No<sup>g</sup> | No<sup>g</sup> | Yes | Yes<sup>h</sup> |
| PDI/hPDI/uPDI | Yes | Yes | Yes | Yes | Yes | Yes | Yes | Yes | Yes |

Descriptive results are presented as mean (standard deviation) or frequency (percentage), where applicable.
[illegible] Repeated dietary assessments in Project Viva.
[illegible] Maternal race/ethnicity and ancestry were not recorded in NorthPop; only maternal country of birth was available, with ~90% of mothers born in Sweden[31].
[illegible] Maternal race/ethnicity in Project Viva: White, 328 (74.0%); Black, 42 (9.5%); Hispanic, 32 (7.2%); Asian, 20 (4.5%); mixed or other, 21 (4.7%); a sensitivity analysis with samples restricted to the 328 White participants was performed.
[illegible] All validated in the study population or adapted from a validated FFQ for another population in the same country (see **Additional File 1** for validation references), except for ALSPAC; dietary intake units: [illegible]rams/day in ALSPAC, Generation R, INMA, MoBa, and NorthPop; portions/day in Project Viva.
[illegible] The reference period indicates the timeframe over which dietary intake was reported in the FFQ.
[illegible] Defined or calculated using average intake across two timepoints for participants with repeated dietary data in Project Viva.
[illegible] Number of cases (pesco-vegetarians + full vegetarians) was lower than 10.
[illegible] Project Viva contributed only to the analysis of “pesco/full vegetarian vs. non-vegetarian” but not “full vegetarian vs. non-vegetarian” due to the number of full vegetarians being lower than 10.
ALSPAC, Avon Longitudinal Study of Parents and Children. INMA, INfancia y Medio Ambiente. MoBa, Norwegian Mother, Father, and Child Cohort Study. PDI, plant-based diet index. hPDI, healthful [illegible]lant-based diet index. uPDI, unhealthful plant-based diet index. FFQ, food frequency questionnaire. DNAm, DNA methylation. 450K, HumanMethylation450 BeadChip. EPIC, MethylationEPIC BeadChip

At the cohort-specific EWAS analysis stage, a detailed analysis plan with an example R script (see https://github.com/peiyuan-ran-huang/MatVegDiet_PACE_EWAS) was provided to each participating cohort. All studies received relevant ethical approvals and obtained written informed consent from participating mothers. A detailed description of each participating cohort, including dietary assessment methods, DNAm measurement and quality control, ethical approvals, and acknowledgements is provided in **Additional File 1**.

### Assessment of maternal dietary exposures

Maternal dietary exposures were assessed using cohort-specific food frequency questionnaires (FFQs) administered at varying time points during pregnancy, typically in mid-to-late pregnancy. All participating cohorts collected information on the frequency and/or quantity of intake for a wide range of food items, enabling harmonised derivation of dietary variables across cohorts (see **Table 1** and **Additional File 1** for details).

We investigated two types of maternal dietary exposures: vegetarianism[32], defined categorically based on the reported intake of key animal-derived food groups, and plant-based diet indices (PDI)[3], computed continuously based on relative intake of plant- and animal-based food groups. Detailed information on vegetarianism definitions and PDI scoring is provided in **Supplementary Table 1**.

For vegetarianism, using intake frequencies of four animal-based food groups (meat, fish/seafood, eggs, and dairy), pregnant women were categorised into: “full vegetarians” – comprising lacto-ovo-vegetarians (no meat or fish, but eggs and/or dairy) and vegans (none of meat, fish, eggs or dairy); “pesco-vegetarians” – those who reported consuming fish but not meat; and “non-vegetarians” – those who consumed meat regardless of fish intake. To account for potential misclassification due to the differing granularity of FFQs across cohorts, “no consumption” of a given food group was defined as an intake frequency of less than once per month. Given the very low proportion of full vegetarians (<3%) in most cohorts with available data, we combined full vegetarians and pesco-vegetarians into a broadly defined vegetarian group and compared them with non-vegetarians. This comparison (pesco-/full vegetarian vs. non-vegetarian) served as our primary exposure for vegetarianism. The narrower contrast (full vegetarian vs. non-vegetarian) was analysed as a secondary exposure for exploratory purposes.

In addition, we derived the following three continuous dietary indices to quantify adherence to different types of plant-based dietary patterns, adapted from the approach originally proposed by Satija et al.[3] (see **Supplementary Table 1**): 1) overall plant-based diet index (PDI) which scored higher intake of all plant foods positively, and animal foods negatively; 2) healthful plant-based diet index (hPDI) which scored higher intake of healthy plant foods positively, and less healthy plant foods and animal foods negatively; and 3) unhealthful plant-based diet index (uPDI) which scored higher intake of less healthy plant foods positively, and healthy plant foods and animal foods negatively. All PDIs were calculated from the harmonised daily intake (in grams [g]/day or portions/day) of 18 pre-defined food groups (see example food items in each group across different cohorts in **Supplementary Table 2**), classified as healthful plant-based, less healthful plant-based, or animal-based groups. Each food group was divided into cohort-specific tertiles, with scores of 1 to 3 assigned accordingly. Food groups which scored negatively had their tertiles reversed. The value of each index was computed as the sum of scores across all 18 food groups, ranging from 18 to 54, with a higher index indicating greater adherence to that type of plant-based dietary pattern.

### DNA methylation measurement and quality control

Cord blood DNAm was measured using the Illumina Infinium HumanMethylation450 BeadChip (450K) or MethylationEPIC v1.0 BeadChip (EPIC), depending on cohort and/or their subsamples (**Table 1**). DNAm levels were represented as β-values, calculated as the ratio of methylated probe intensity to the sum of methylated and unmethylated probe intensities.

Different studies applied cohort-specific preprocessing pipelines, including background correction, normalisation, and probe filtering (see **Additional File 1** for details). We supplied a harmonised analysis plan, which recommended cohorts to exclude control probes, probes located on sex chromosomes, and probes with poor detection p-values. Probes identified as cross-hybridising or polymorphic were retained during cohort-level analyses and subsequently removed during meta-analysis, using published probe exclusion lists[33,34]. Outlier methylation values, defined as those falling outside the range of [(25th percentile - 3*interquartile range (IQR)) to (75th percentile + 3*IQR)], were excluded using the Tukey method[35].

Estimation of blood cell composition in cord blood was performed using the combined cord blood reference panel to estimate proportions of CD8+ T cells, CD4+ T cells, natural killer cells, B cells, monocytes, granulocytes, and nucleated red blood cells (nRBCs)[36].

To control for technical variation and batch effects, surrogate variable analysis (SVA)[37] was used to generate study-specific surrogate variables, which were included as covariates in all models.

### Covariates

All analyses were adjusted for a core set of covariates as specified in the harmonised analysis plan. Offspring sex and surrogate variables derived via SVA were included in all models to account for technical variation (i.e., the “no-cell” model). In minimally adjusted models, estimated proportions of seven cord blood cell types (CD8+ T cells, CD4+ T cells, natural killer cells, B cells, monocytes, granulocytes, and nRBCs) were additionally included to account for cellular heterogeneity. Partially adjusted models further adjusted for key maternal characteristics: maternal age (in years), maternal educational attainment (higher vs. lower), parity (≥1 vs. 0; not included in NorthPop as all participants were primiparous), and maternal smoking during pregnancy (any vs. none). Fully adjusted models included additional adjustment for maternal pre-pregnancy or early pregnancy body mass index (BMI; in kg/m^2^), total energy intake during pregnancy (kcal/day), and use of any dietary supplements during pregnancy (any vs. none). Results from fully adjusted models were considered the main findings of this study. Covariates followed harmonised specifications, with cohort-specific definitions described in **Additional File 1**.

Gestational age at birth was not included as a covariate in any model due to its potential role as a downstream consequence of maternal dietary exposures.

### Statistical analyses

#### Epigenome-wide association analyses in each cohort

Within each participating cohort, an EWAS analysis was performed to examine the association between each maternal dietary exposure and cord blood DNAm at individual cytosine-phosphate-guanine (CpG) sites. The analyses were conducted following a harmonised analysis plan with an example R script provided to the appointed analysts of each cohort, ensuring consistency in modelling, covariate adjustment, and cell type estimation across cohorts.

Linear regression models were fitted using the *limma* package in R[38], regressing offspring methylation β-values on each dietary exposure separately, with adjustment for covariates as described above. The least-squares instead of the robust estimation was used, as extreme β-values were excluded prior to the analysis using the Tukey method[35]. For binary exposures, the mean methylation difference was estimated between the two comparison groups; for continuous exposures, the difference in methylation per one-point increase in the dietary index score was estimated.

All models were applied as complete case analyses, requiring non-missing data for the exposure, outcome, and all covariates. For the binary exposure variables (i.e., pesco-/full vegetarian vs. non-vegetarian and full vegetarian vs. non-vegetarian), EWAS analyses were performed only in studies with at least 10 exposed cases.

#### EWAS meta-analysis

Study-specific EWAS summary statistics were combined using inverse-variance weighted fixed-effects meta-analysis, performed with the software METAL[39]. For quality assurance, an independent shadow meta-analysis was conducted by a co-author from INMA. For each maternal dietary exposure and model, we combined estimates across all available cohorts. For the two vegetarianism exposures, the primary (pesco-/full vegetarian vs. non-vegetarian) was contributed by four studies (ALSPAC, Generation R, NorthPop, Project Viva); the secondary (full vegetarian vs. non-vegetarian) by three, with Project Viva having fewer than 10 full vegetarians and thus excluded from this analysis. For the plant-based diet indices (PDI, hPDI, and uPDI), results were contributed by all nine studies, including three using the EPIC array (MoBa-4, MoBa-8, and NorthPop).

Meta-analysis was restricted to CpGs that were available in at least two contributing studies (**Figure 1**). For probes available on both the 450K and EPIC arrays (i.e., “common probes”), this included results from all studies, with 380,546 to 380,573 CpGs analysed per exposure. For probes unique to the EPIC array (i.e., “EPIC-specific probes”), meta-analysis was conducted only for the plant-based diet indices, using data from MoBa-4, MoBa-8, and NorthPop (N of EPIC-specific CpGs = 357,885). EPIC-specific probes were not meta-analysed for vegetarianism exposures, as only one study (NorthPop) contributed data.

Effect estimates, along with standard errors (SE) and p-values, were meta-analysed for each CpG site. Between-study heterogeneity was assessed using the I^2^ statistic. Multiple testing correction was applied using the 5% Benjamini-Hochberg false discovery rate (FDR) method[40], calculated separately for common and EPIC-specific probes within each exposure-model combination[41].

To assess potential systematic inflation or deflation of test statistics, we calculated genomic inflation factors (λGC) and generated quantile-quantile (QQ) plots for each exposure-model combination. Manhattan and volcano plots were also produced to visualise the epigenome-wide distribution and magnitude of association signals.

#### EWAS sensitivity analyses

We conducted the following sensitivity analyses to assess the robustness of our EWAS findings. First, we performed leave-one-out meta-analyses using the R package *metafor*[42], repeating the fully adjusted model for each exposure while sequentially excluding one study/dataset at a time. This approach allowed for the evaluation of whether any single study/dataset disproportionately influenced the overall meta-analysis results.

Second, for all CpGs with p-values < 1×10^−5^ in the partially or fully adjusted models, we visually compared effect estimates and 95% confidence intervals in forest plots across the four models (no-cell, minimally adjusted, partially adjusted, and fully adjusted). This comparison was conducted to assess the extent to which additional adjustment for maternal BMI, total energy intake, and dietary supplementation, variables that may lie on the causal pathway, altered any observed associations. This was motivated by the possibility that vegetarian and plant-based dietary patterns represent long-standing lifestyle choices, such that BMI and supplement use could act as mediators rather than confounders.

Third, as Project Viva was a multi-ethnic cohort, we repeated the fully adjusted model’s meta-analyses for pesco-/full vegetarian vs. non-vegetarian and the three PDIs with Project Viva samples restricted to those from non-Hispanic White participants (N = 328). We compared these with our main analyses by correlating effect estimates across CpGs on both arrays, and by comparing the results of CpGs with p-values < 1×10^−5^ in the main analyses.

#### Differentially methylated region analysis

We used the *dmrff* package in R[43] to identify differentially methylated regions (DMRs) associated with each maternal dietary exposure, following a two-step meta-analytic framework previously used in the PACE Consortium. First, DMRs were identified within each cohort using the *dmrff.pre* function, which scans the genome for sets of two or more spatially proximate CpGs (within 500 base pairs) that show consistent directions of association and nominal p-values < 0.05 in the EWAS meta-analysis results. These candidate regions were then scored using region-level statistics that incorporate pairwise correlations between CpGs and effect size precision. DMR analysis was only applied to the fully adjusted models.

For this step, ALSPAC and Project Viva used cohort-specific individual-level methylation matrices to estimate pairwise CpG correlations. All other cohorts used tissue-matched external reference matrices from samples of European ancestry, selected according to their array types: the Accessible Resource for Integrated Epigenomic Studies (ARIES)[23] cord blood DNAm data for the 450K array (accessed via ALSPAC), and a publicly available DNAm dataset from 470 cord blood samples from infants of European ancestry born to women in Southampton Women’s Survey[44,45] for the EPIC array (accessed on https://www.ncbi.nlm.nih.gov/geo/query/acc.cgi?acc=GSE154915). These reference panels were used to approximate correlation structures between nearby CpGs in the absence of cohort-specific data.

In the second step, region-level meta-analyses were conducted using the *dmrff.meta* function, which combines DMR-level statistics from each cohort using inverse-variance weighted fixed-effects meta-analysis. Meta-analysis was restricted to regions identified in at least two contributing studies. A region was defined as a DMR if it had at least two CpG sites with consistent direction of effect and an FDR-adjusted p-value < 0.05. Top DMRs with Bonferroni-adjusted p-values < 0.05 (based on the number of tested regions per exposure-model combination) were highlighted as the most robust results. DMR results across exposures were visualised using a circos plot generated in R with the *circlize* package[46].

#### Post-EWAS functional and bioinformatic analyses

We performed several functional and bioinformatic follow-up analyses for the fully adjusted models to better characterise the epigenetic signals identified in our study. First, we conducted Gene Ontology (GO) and Kyoto Encyclopedia of Genes and Genomes (KEGG) pathway enrichment analyses using the *gometh* function in the *missMethyl* R package[47]. To avoid the potential influence of the clustering of CpGs within a DMR on enrichment results, analyses were performed separately for two sets of CpGs per exposure: 1) top CpGs (nominal p-value < 1× 10^−5^); and 2) CpGs included in the top DMRs (FDR-adjusted p-value < 0.05).

Second, we used eFORGE v2.0[48] to assess whether the top single CpGs and CpGs within the top DMRs were enriched for regulatory elements across 39 cell types from 23 different tissue types. eFORGE evaluates overlap with DNase I hypersensitive sites (DHS) using datasets from the “Consolidated Roadmap Epigenomics – DHS” project. Results were considered robust if the FDR-corrected q-value for enrichment was < 0.05.

In addition, we queried the EWAS Catalog[49] using the *ewascatalog* R package to identify previously found associations of our top CpGs and CpGs within our top DMRs with other relevant pregnancy and perinatal traits. We also conducted a lookup in the Human Early Life Exposome (HELIX) project’s publicly available autosomal *cis-*expression quantitative trait methylation (*cis-*eQTM) resource[50], which contains *cis-*CpG-gene expression associations derived from whole-blood DNA methylation (450K) and gene expression (transcriptome array, i.e., RNA) in 832 children of European ancestry aged 6-11 years (mean age 8.1 years). For each of our top CpGs and CpGs within our top DMRs, we extracted significant *cis-*eQTMs (FDR < 0.05) where available. This lookup could provide a functional interpretation of the observed methylation signals in terms of gene regulation.

## Results

### Cohort characteristics and variable distributions

Across the nine studies from six participating cohorts, four (total N = 2,690) contributed data on vegetarianism, and all nine studies (total N = 5,777) contributed data on PDIs (**Table 1** and **Figure 1**). Among the studies included in the analysis for vegetarianism, the proportion of pesco- and full vegetarians ranged from 2.9% (Project Viva) to 12.2% (NorthPop), with that of full vegetarians ranging from 0.5% to 6.3% in the same cohorts. Daily food intakes by vegetarian subgroups across studies are shown in **Supplementary Table 3**.

All three PDIs showed approximately normal distributions across cohorts (**Supplementary Figure 1**). hPDI was positively correlated with overall PDI (Pearson r = 0.20 to 0.44 across studies) and inversely correlated with uPDI (Pearson r = -0.22 to -0.55). The correlation between overall PDI and uPDI was largely weak (Pearson r close to 0 in most studies).

Maternal age ranged from 29.8 to 32.3 years across cohorts, and participants in all cohorts except Project Viva (multi-ethnic) and NorthPop (ancestry not recorded) were of European ancestry (**Table 1**). Distributions of other covariates are shown in **Supplementary Table 4**.

### Quality control and EWAS meta-analysis

QQ plots showed no evidence of systematic inflation or deflation of test statistics in the EWAS meta-analysis and cohorts, with λ close to 1 across all exposures and models (**Supplementary Figure 2**). Manhattan and volcano plots of EWAS meta-analysis results are shown in **Supplementary Figure 3**, highlighting the top signals across exposures.

To evaluate the consistency of EWAS meta-analysis results across the five exposures and four models, we examined pairwise correlations of effect estimates for all CpGs (**Supplementary Figure 4**). For a given exposure, results from different models were highly correlated (Pearson r > 0.90 in most cases). Correlation patterns of effect estimates for all CpGs between exposures also followed expected trends – effect estimates for the two vegetarianism exposures (pesco-/full vs. non-vegetarian and full vs. non-vegetarian) were moderately correlated (r = 0.63-0.65 across models), while correlations between vegetarianism and the PDIs were generally weaker. In particular, associations for vegetarianism and uPDI showed almost no correlation (r close to 0), whereas associations for vegetarianism exposures were weakly correlated with those for overall PDI and hPDI (r = ∼0.2). Pairwise correlations of EWAS effect estimates among the three PDIs largely mirrored their underlying exposure correlations (as shown in **Supplementary Figure 1**), with hPDI showing a moderate positive correlation with overall PDI and a negative correlation with uPDI, and a weak positive correlation observed between overall PDI and uPDI.

Across all five exposures, a total of 44 CpG sites reached p-values < 1×10^−5^ in the fully adjusted models, with no overlap of CpGs or annotated genes between exposures (**Supplementary Table 5**). Among them, only a few passed the 5% FDR threshold (**Table 2**): one CpG for pesco/full vs. non-vegetarian (cg23084016, available on both arrays, annotated to *ALOX5*), one CpG for overall PDI (cg16173762, EPIC-specific, annotated gene: none), and two CpGs for uPDI (cg14972155, available on both arrays, annotated to *ESM1*; cg26974062, EPIC-specific, annotated to *TXNIP*, *NBPF20*, *NBPF10*). No CpGs surpassed the 5% FDR threshold for the full vs. non-vegetarian or hPDI analyses.

**Table 2.** Differentially methylated CpGs in offspring cord blood associated with maternal adherence to vegetarian or plant-based diets at the 5% false discovery rate level.

| **CpG name** | **Chr** | **Pos** | **RefGene symbol<sup>a</sup>** | **RefGene region<sup>a</sup>** | **Relation to CpG island** | **Effect<sup>b</sup>** | **SE** | **Direction<sup>c</sup>** | **I<sup>2</sup>** | **P-value** | **FDR p-value<sup>d</sup>** | **Array** |
|---|---|---|---|---|---|---|---|---|---|---|---|---|
| **Pesco-/full vegetarian vs. non-vegetarian** |  |  |  |  |  |  |  |  |  |  |  |  |
| cg23084016 | 10 | 45916904 | *ALOX5* | Body | S_Shelf | 1.50e-02 | 2.83e-03 | ++++ | 72.2% | 1.09e-07 | 0.042 | 450K & EPIC |
| **Full vegetarian vs. non-vegetarian** |  |  |  |  |  |  |  |  |  |  |  |  |
| None |  |  |  |  |  |  |  |  |  |  |  |  |
| **Overall plant-based diet index (PDI)** |  |  |  |  |  |  |  |  |  |  |  |  |
| cg16173762 | 20 | 31269742 |  |  | OpenSea | -9.94e-04 | 1.86e-04 | --- | 0.0% | 8.65e-08 | 0.031 | EPIC only |
| **Healthful plant-based diet index (hPDI)** |  |  |  |  |  |  |  |  |  |  |  |  |
| None |  |  |  |  |  |  |  |  |  |  |  |  |
| **Unhealthful plant-based diet index (uPDI)** |  |  |  |  |  |  |  |  |  |  |  |  |
| cg14972155 | 5 | 54281198 | *ESM1* | 1stExon | OpenSea | 1.09e-03 | 2.02e-04 | +++++++++ | 0.0% | 6.52e-08 | 0.025 | 450K & EPIC |
| cg26974062 | 1 | 145440734 | *TXNIP; NBPF20; NBPF10* | Body; Body; Body | OpenSea | -2.14e-03 | 3.82e-04 | --- | 22.4% | 2.09e-08 | 0.007 | EPIC only |

<sup>a</sup> Gene annotations were derived from the UCSC Reference Gene (RefGene) track (hg19). The RefGene symbol column lists the gene symbols whose genomic coordinates overlap the probe. The RefGene region column indicates the relative position of the probe with respect to that transcript.
<sup>b</sup> Effect estimates are differences in DNA methylation β-value (proportion, 0-1) between pesco- or full vegetarians and non-vegetarians (as the reference group), or per 1-point increase in the overall, healthful, or unhealthful plant-based diet index.
<sup>c</sup> For each cohort contributing to the meta-analysis, “+” and “-” indicate the positive and negative effect direction, respectively. Studies are ordered as follows: ALSPAC, Generation R, INMA, MoBa-1, MoBa-2, MoBa-4, MoBa-8, NorthPop, and Project Viva. Four studies (ALSPAC, Generation R, NorthPop, and Project Viva; 450K ∩ EPIC) contributed to the meta-analysis for pesco-/full vegetarian vs. non-vegetarian; three studies (ALSPAC, Generation R, and NorthPop; 450K ∩ EPIC) contributed to the meta-analysis for full vegetarian vs. non-vegetarian; three studies (MoBa-4, MoBa-8, and NorthPop) contributed to the meta-analysis of probes unique to the EPIC array.
<sup>d</sup> False discovery rate-adjusted p-values were calculated separately by array type.
CpG, cytosine-phosphate-guanine. Chr, chromosome. Pos, position. SE, standard error. FDR, false discovery rate. PDI, plant-based diet index. hPDI, healthful plant-based diet index. uPDI, unhealthful plant-based diet index. None (i.e., no top hits found at this significance level). UCSC, University of California, Santa Cruz. ALSPAC, Avon Longitudinal Study of Parents and Children. INMA, INfancia y Medio Ambiente. MoBa, Norwegian Mother, Father, and Child Cohort Study.

### EWAS sensitivity analyses

Leave-one-out meta-analyses showed that the direction of association at all top CpGs remained unchanged when a single study/dataset was omitted, although the magnitude of some estimates varied (**Supplementary Figure 5**). For cg23084016, omitting NorthPop, which contributed nearly half of the vegetarians, strengthened the effect estimate, suggesting that the between-study heterogeneity at this CpG (I^2^ = 72.2%; **Table 2**) reflected differences in the magnitude rather than the direction (all above the null; **Table 2**) of association. For CpGs with p-values < 1×10^−5^, effect estimates were stable across models with increasing covariate adjustment (**Supplementary Figure 6**), suggesting that additional adjustment for maternal BMI, energy intake, and supplementation had minimal impact on the observed associations.

In the meta-analyses with Project Viva restricted to White participants, effect estimates across all CpGs available on both arrays were highly correlated with those from the main analyses (Pearson r = 0.96 to 0.98 across the dietary exposures). Of these, effect estimates for all 24 CpGs available on both arrays with p-values < 1×10^−5^ in the main analyses remained largely unchanged (**Supplementary Figure 7**).

### DMR meta-analysis

At a 5% FDR threshold, we identified 26 DMRs for pesco-/full vs. non-vegetarian, 202 for full vs. non-vegetarian, 58 for overall PDI, 70 for hPDI, and 351 for uPDI, most of which were located at the promoter area of a gene (**Figure 2** and **Supplementary Table 6**). Of these, 17 DMRs met the more stringent Bonferroni-adjusted significance threshold: 2 for pesco-/full vs. non-vegetarian, 6 for full vs. non-vegetarian, 5 for overall PDI, 3 for hPDI, and 1 for uPDI.

**Figure 2.**
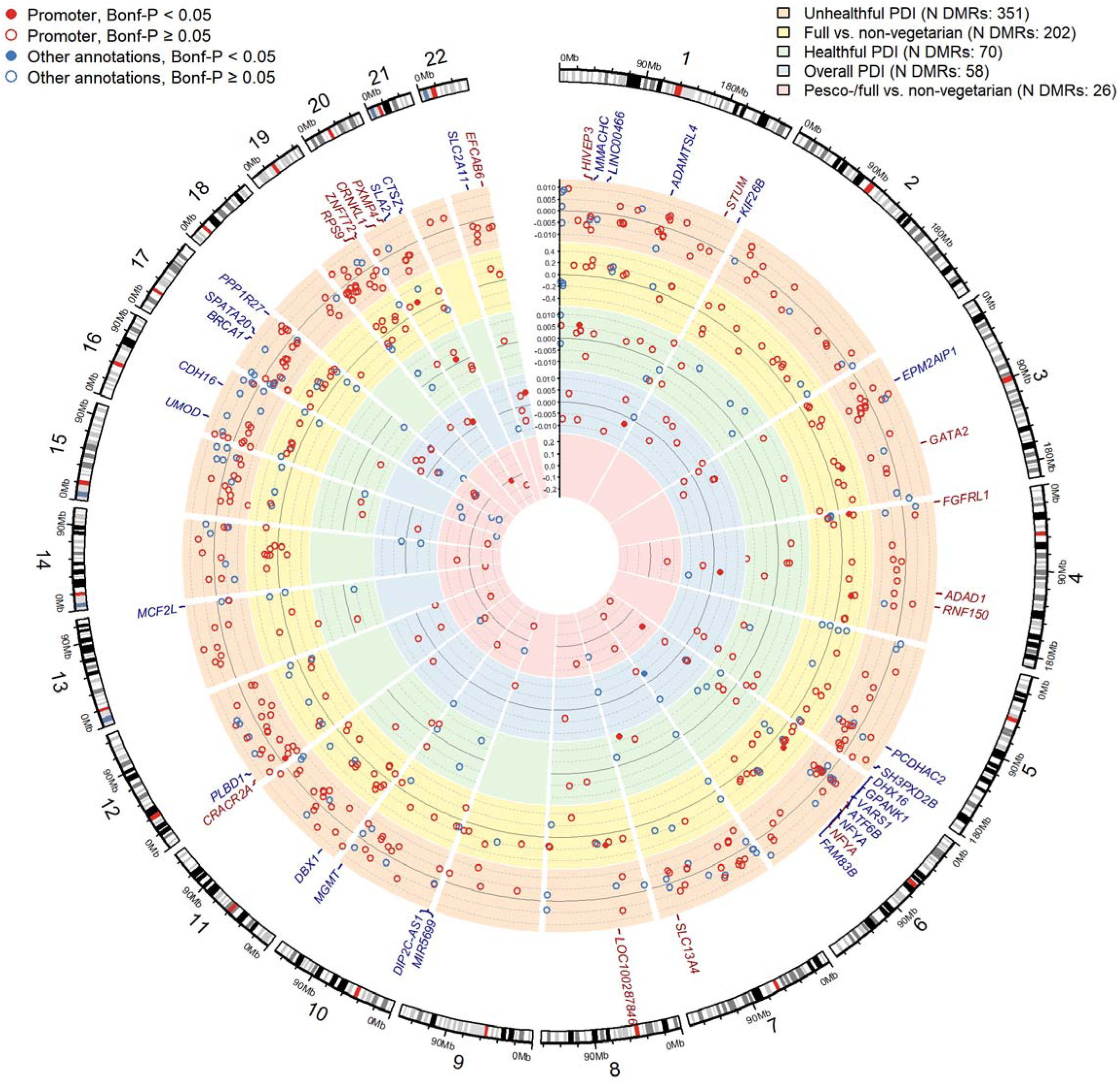
Circos plot for differentially methylated regions in offspring cord blood associated with maternal adherence to vegetarian or plant-based diets at the 5% false discovery rate level. Concentric tracks, from outermost to innermost, are ordered by decreasing top DMR count (see the figure legend on top right): uPDI (351 DMRs), full vegetarians vs. non-vegetarians (202 DMRs), hPDI (70 DMRs), overall PDI (58 DMRs), and pesco-/full vegetarians vs. non-vegetarians (26 DMRs). Points mark the genomic midpoints of each DMR with FDR-adjusted p-value < 0.05. Colours indicate genomic annotation (see the figure legend on top left): red = promoter region (±3 kb of TSS); blue = other annotations (e.g., 5′UTR, exon, intron, 3′UTR, etc.); shape and fill denote statistical significance (see the figure legend on top left): filled circle (●) = Bonferroni-adjusted p-value < 0.05; open circle (○) = Bonferroni-adjusted p-value ≥ 0.05. Gene labels placed outside the concentric tracks correspond to DMRs with Bonferroni-adjusted p-value < 0.05 (in dark red) or overlapping genes across exposures (in dark blue). DMR, differentially methylated region. PDI, plant-based diet index. hPDI, healthful plant-based diet index. uPDI, unhealthful plant-based diet index. FDR, false discovery rate. CpG, cytosine-phosphate-guanine. TSS, transcription start site. UTR, untranslated region.

While no DMR or annotated gene was shared across all five exposures, 27 genes were mapped to DMRs for more than one exposure (**Figure 2** and **Supplementary Figure 8**). For example, *NFYA* was annotated to DMRs identified in both vegetarianism exposures, with Bonferroni-significant higher methylation at its promoter observed among vegetarians compared with non-vegetarians. *CTSZ* was annotated to DMRs for three exposures (pesco-/full vs. non-vegetarians, full vs. non-vegetarians, and hPDI) with all showing lower methylation at the promoter, although none of these DMRs passed the Bonferroni-adjusted threshold.

### Functional analyses and lookups

No GO term or KEGG pathway reached the 5% FDR threshold for any exposure, and the top-ranked terms for top CpGs (nominal p-value < 1×10^−5^) and for CpGs in top DMRs (FDR-adjusted p-value < 0.05) showed little overlap across exposures (**Supplementary Table 7**). Among all exposures in the eFORGE analysis, only two showed significant enrichment of DMR CpGs in DNase I hypersensitive sites (FDR < 0.05): 1) full vs. non-vegetarian, with enrichment in blood, fetal organs (e.g., heart, kidney, lung, muscle, and stomach) and stem cells; and 2) uPDI, with enrichment in similar fetal organs (plus ovary and skin) and stem cells (**Supplementary Figure 9**).

EWAS Catalog queries identified some top CpGs or top DMR CpGs for each of the five exposures that had previously been associated with several perinatal nutritional or cardiometabolic traits (e.g., maternal BMI, maternal glycaemia, gestational diabetes, preeclampsia, birthweight, etc.; see **Supplementary Table 8**). Among these, two neighbouring top CpGs for uPDI annotated to *TXNIP*, cg26974062 and cg02988288, had previously been associated with maternal glycaemia in pregnancy, and two other top CpGs for uPDI, cg14972155 (*ESM1*) and cg01434559, with maternal plasma folate. For the HELIX *cis-*eQTM lookup, a range of CpGs identified in our DMR analysis showed significant gene expression associations in child blood across all five dietary exposures (**Supplementary Table 9**), including genes such as *MGMT* for pesco-/full vegetarianism, *DCBLD1* and *NRBP1* for full vegetarianism, *MRPL53* for PDI, *DNAJC15* for hPDI, and *ACCS* and *SHMT1* for uPDI[50].

## Discussion

### Principal findings

In this multi-cohort epigenome-wide meta-analysis, we observed a small number of CpG-level and numerous region-level associations at the 5% FDR level between maternal adherence to vegetarian or plant-based dietary patterns and offspring cord blood DNAm, but with limited overlap across dietary exposures. Post-EWAS functional enrichment analyses and bioinformatic lookups did not identify strong signals for biological processes or pathways with clear health implications, although some overlaps were found with previously studied perinatal nutritional or cardiometabolic traits. These results may reflect limited and heterogeneous DNAm signatures of maternal vegetarian and plant-based diets in newborn cord blood, low statistical power to detect small effects, or both.

### Comparison with other studies and biological interpretation

Our findings align with recent EWASes of maternal dietary or nutritional factors showing limited numbers of relatively small CpG-level signals in cord blood for self-reported, behaviourally defined complex exposures. For example, maternal adherence to a Mediterranean diet yielded only one Bonferroni-significant CpG (cg23757341, annotated to *WNT5B*) without pathway enrichment[20]. Similarly, a PACE meta-analysis of maternal caffeine and caffeine-containing beverage intakes reported just one to two CpGs and 12 to 22 DMRs, with limited concordance across beverage sources[19]. Consistent with these findings, a French EWAS of 573 mother-child pairs also found no significant associations of pre-pregnancy dietary patterns reflecting one-carbon metabolism (i.e., those rich in B vitamins, choline, betaine, and methionine) with placental DNAm levels at individual CpG sites, and identified only a few DMRs[10].

By contrast, EWAS meta-analyses of objectively measured maternal nutrient biomarkers, such as circulating iron, folate, and vitamin B_12_, have reported stronger signals, possibly because measurements of circulating levels avoid self-reporting error and more closely reflect prenatal nutrient exposure. Maternal iron status (serum ferritin) in early pregnancy was associated with three CpGs, two of which persisted into childhood[18]. Maternal plasma folate and plasma/serum vitamin B_12_ levels were related to over 400 and over 100 CpGs, respectively, at the 5% FDR level[16,17]. However, previous EWASes of self-reported maternal diet, alongside findings from the present study, do not provide firm evidence to support strong and consistent DNAm signature in offspring cord blood associated with maternal dietary patterns, although small effects cannot be excluded.

In our study, the few FDR-significant CpGs at the probe level showed small effect sizes and, in at least one case (cg23084016, annotated to *ALOX5*), substantial between-study heterogeneity (I^2^ > 70%), whereas other top hits (e.g., cg14972155, annotated to *ESM1*; cg26974062, annotated to *TXNIP/NBPF20/NBPF10*) were more homogeneous. These patterns suggest that any DNAm changes related to these dietary behaviours may be weak or context-specific, although low statistical power, imprecise dietary reporting, and differences in diet composition across populations may also have limited the detection. Among the single-CpG findings, the association of higher uPDI with lower methylation at the EPIC-specific cg26974062 (at the 5% FDR level) and the neighbouring top CpG cg02988288 (at the p < 1×10^−5^ level) (both annotated to *TXNIP*), is of note. *TXNIP* encodes thioredoxin-interacting protein, which is upregulated by elevated glucose and involved in glucose homeostasis and oxidative stress[51]. Lower cord blood DNAm at both CpGs has been associated with higher maternal BMI[51] and higher maternal glycaemia in pregnancy[52]; associations of lower DNAm at both CpGs in peripheral blood with type 2 diabetes and other metabolic traits (e.g., metabolic syndrome) in adults have also been reported[52,53]; in addition, lower cord blood DNAm at cg26974062 has also been associated with an integrated measure of higher maternal glucose and insulin[54]. As our models were adjusted for maternal BMI but not for maternal glycaemia, we could not assess whether this association is explained by, or operates through, maternal glycaemia. Evidence linking unhealthful plant-based diets to maternal glycaemia is also limited in the literature; in a large prospective cohort in the United States, pre-pregnancy uPDI was not associated with the risk of gestational diabetes, whereas higher PDI and hPDI were associated with lower risk[55].

We also identified various DMRs for all exposures, with 27 genes mapped to DMRs for more than one exposure. Among these, *NFYA* (mapped to DMRs for both vegetarianism exposures and passed the Bonferroni-adjusted threshold) encodes NF-YA, the sequence-specific subunit of the CCAAT-binding transcription factor NF-Y, whose target genes include cell-cycle and metabolic genes; NF-YA expression is associated with cell proliferation, and NF-YA is widely overexpressed in tumours[56]. *CTSZ* (mapped to DMRs for both vegetarianism exposures and hPDI, although none passed the Bonferroni-adjusted threshold) encodes cathepsin Z, also known as cathepsin X, a lysosomal cysteine carboxypeptidase that is most abundant in immune cells such as monocytes and macrophages, where it is involved in cell adhesion, migration, and inflammatory signalling; dysregulated cathepsin Z expression and activity have been associated with cancer and neurodegenerative disorders[57]. These regional findings may help prioritise loci for follow-up, although overlap across correlated exposures does not constitute independent replication. In the HELIX lookup of whole-blood *cis-*eQTMs in children aged 6-11 years, top uPDI DMR CpGs were associated with transcript levels of SHMT1, which encodes a folate-dependent enzyme of one-carbon metabolism, although this does not show that expression differed in the newborns studied here. Despite functional analyses and bioinformatic lookups yielding some evidence for biological implications of our EWAS findings, such lookups may reflect the underlying “exposure landscape” of the literature, i.e., traits and exposures that have been studied more extensively are overrepresented and therefore more likely to appear by chance, and should thus be treated as hypothesis-generating rather than confirmatory[48–50].

While epigenetic programming is often proposed as an underlying mechanism mediating prenatal exposures and offspring health in later life according to the Developmental Origins of Health and Disease (DOHaD) theory[11,12], a mediation framework requires evidence that exposures robustly relate to the proposed mediator. However, in this study, we failed to find strong evidence that maternal adherence to vegetarian or plant-based diets was associated with cord blood DNAm, and thus, little support for DNAm as a mediator. This pattern is consistent with many cord blood EWASes of pregnancy exposures, where reproducible exposure-DNAm associations are sparse outside of well-established positive controls (e.g., maternal smoking)[14]. Moreover, large-scale genetic-epigenetic integration indicates that only a minority of DNAm-trait links appear to be causal in either direction, providing limited evidence that blood DNAm broadly drives downstream phenotypes[58], although the absence of strong signals may reflect limited power, tissue mismatch, or incomplete coverage of 450K/EPIC arrays[59].

Notably, NorthPop contributed nearly half of the participants classified as vegetarian and represented a more contemporary northern European population (recruited from 2016), a substantially higher prevalence of vegetarianism, and a very low rate of maternal smoking than the other contributing cohorts. While this could contribute to between-cohort heterogeneity, our leave-one-out analyses suggested that the main findings were not driven by NorthPop.

### Strengths and limitations

This work is, to our knowledge, the first large, multi-cohort EWAS meta-analysis with a focus specifically on maternal vegetarian and plant-based dietary behaviours in pregnancy. All the participating cohorts followed a harmonised analysis framework within the PACE Consortium, with standardised exposure/covariate definitions, coordinated quality control, and centralised meta-analysis, which improved statistical power and enhanced comparability of results across cohorts[21]. The use of pre-defined, harmonised plant-based diet indices, which score food group intakes by tertiles of intake, enabled consistent ranking of individuals by dietary pattern adherence, which is what FFQs capture most reliably. By evaluating both categorical vegetarianism and continuous indicators of plant-based diet adherence, we were able to explore whether any DNAm signals converged across conceptually related exposures.

There are several limitations in this study as well. First, statistical power for vegetarianism, particularly full vegetarianism, was constrained by the very low number of vegetarian cases, limiting the power of detection. Second, dietary assessment heterogeneity (e.g., different FFQs and dietary measurement timing across cohorts) likely introduced non-differential misclassification that attenuates association estimates[60]. Third, the coverage of 450K and even EPIC remains incomplete; while enhancer representation improved in EPIC relative to 450K, only ∼27% of proximal and ∼7% of distal regulatory elements are represented and many elements are captured by a single probe, limiting detection and replication of regulatory signals[59]. Fourth, as with all other observational studies, residual confounding cannot be excluded. Moreover, for the DMR analysis, our current meta-analytic pipeline did not incorporate cohort-specific CpG-CpG correlation matrices for all cohorts, as recommended by the *dmrff* R package to maintain detection power and error control[43]. Finally, as post-EWAS functional annotations and EWAS Catalog[49] lookups may be susceptible to structural biases (i.e., being overrepresented by frequently studied traits), these outputs should therefore be treated as hypothesis-generating only.

## Conclusions

In conclusion, this epigenome-wide meta-analysis of six international birth/pre-birth cohorts detected a few CpG-level and numerous regional cord blood DNAm signals in relation to maternal vegetarian or plant-based diet adherence during pregnancy. While large and consistent associations of these dietary patterns with cord blood DNAm were not observed, statistical power was limited, particularly for vegetarianism, and small effects cannot be excluded; the signals warrant replication in larger samples with more robust exposure measurements.

## Supporting information

Additional File 1 - Cohort-specific description and methods

## Declarations

### Ethics approval and consent to participate

All participating cohorts received ethical approval, and informed consent was obtained from the participants. In ALSPAC, ethical approval was obtained from the ALSPAC Ethics and Law Committee and the Local Research Ethics Committees (NHS Haydock REC: 10/H1010/70), and informed consent for the use of all data collected was obtained following the recommendations of the ALSPAC Ethics and Law Committee at the time. Generation R was approved by the Medical Ethics Committee of Erasmus MC, University Medical Center Rotterdam (MEC-198.782.2001.31), and written informed consent was obtained for all participants. INMA was approved by the Hospital Ethics Committees in each participating region, and informed consent was obtained from all participants. The establishment of MoBa and initial data collection were based on a licence from the Norwegian Data Protection Agency and approval from the Regional Committees for Medical and Health Research Ethics, and the current study was approved by the Regional Committees for Medical and Health Research Ethics of South/East Norway (ref: 2018/1256). NorthPop was approved by the Regional Ethical Review Board in Umeå, Sweden (2014/224-31), and written informed consent was obtained from both parents. In Project Viva, the study protocols were approved by the Institutional Review Boards of each participating institution, and written informed consent was obtained from the mothers. Further details are provided in **Additional File 1**.

### Consent for publication

Not applicable; this study does not contain any individual person’s data.

### Availability of data and materials

The full meta-analysis summary statistics are openly available in Zenodo at https://doi.org/10.5281/zenodo.24763883. Cohort-level data are not publicly available because of participant confidentiality and cohort-specific data access policies; they are available from the respective cohorts upon reasonable request, subject to local regulations. Code for performing this EWAS meta-analysis is available at: https://github.com/peiyuan-ran-huang/MatVegDiet_PACE_EWAS.

### Authors’ contributions

PH and GCS conceived the study. PH, GCS, and MCB designed the study, including the analysis plan. KN, JFF, CL, CMP, ALB, SH, MD, CEW, SRS, EO, and MFH contributed to data acquisition in the participating cohorts. PH, CMP, RLU, KDS, EG, JLP, SRS, EC, and TZ analysed the data. PH, GCS, MCB, KN, ALB, AH, CL, EO, MFH, MD, CEW, SH, SJL, and JFF interpreted the results. PH and GCS drafted the manuscript, and all authors critically reviewed it for important intellectual content. GCS, MCB, KN, SJL, and JFF supervised the work. PH, GCS, MCB, KN, AH, CL, EO, MFH, MD, CEW, SH, SJL, and JFF acquired funding. KN (ALSPAC), JFF (Generation R), MD and CEW (NorthPop), and EO and MFH (Project Viva) lead participating cohorts, and SJL and JFF lead the PACE Consortium. All authors read and approved the final manuscript.

## Acknowledgements

We thank all participants and staff of each participating cohort; cohort-specific acknowledgements are provided in **Additional File 1**. We are grateful to the Drakenstein Child Health Study (DCHS), which provided EWAS results for vegetarian diets that were not included in our final meta-analysis because of the small number of all categories of vegetarians. We also thank Dr Leanne Küpers for conducting the EWAS in the Generation R Study. Finally, we are also grateful to Prof Walter Willett and Prof Teresa Fung from Harvard TH Chan School of Public Health for their support in deriving the plant-based diet indices in our cohorts, and Dr Giulia Mancano for her help at the planning stage of this project.

## Additional Files

Additional File 1 – Cohort-specific description and methods.

Additional File 2 – Supplementary Tables 1-9.

Additional File 3 – Supplementary Figures 1-9.

