## Additional File 1 - Cohort-specific description and methods for "Maternal adherence to vegetarian and plant-based diets during pregnancy and offspring cord blood DNA methylation: meta-analysis of epigenome-wide association studies"

### Avon Longitudinal Study of Parents and Children (ALSPAC)

(EWAS analyst: Peiyuan Huang)

*Cohort description*

ALSPAC is a prospective population-based birth cohort study based in the Southwest of England. Pregnant women resident in Avon, UK, with expected dates of delivery from 1^st^ April 1991 to 31^st^ December 1992 were invited to take part in the study. The initial number of pregnancies enrolled is 14,541.[1–3] Of these initial pregnancies, there was a total of 14,676 fetuses, resulting in 14,062 live births and 13,988 children who were alive at one year of age. The study website contains details of all the data that is available through a fully searchable data dictionary and variable search tool (<http://www.bristol.ac.uk/alspac/researchers/our-data>).

Ethical approval for the study was obtained from the ALSPAC Ethics and Law Committee and the Local Research Ethics Committees (NHS Haydock REC: 10/H1010/70). Informed consent for the use of all data collected was obtained from participants following the recommendations of the ALSPAC Ethics and Law Committee at the time. Participants can contact the study team at any time to retrospectively withdraw consent for their data to be used. Study participation is voluntary and during all data collection sweeps, information was provided on the intended use of data.

*DNA methylation data*

As part of the Accessible Resources for Integrated Epigenomic Studies (ARIES, http://www.ariesepigenomics.org.uk/) project[4], DNA methylation was generated for 1018 mother-offspring pairs from the ALSPAC cohort, using the Infinium HumanMethylation450 BeadChip array (Illumina Inc., San Diego, United States). ARIES participants were selected based on the availability of DNA samples at two time points for the mother (antenatal and at follow-up when the offspring were adolescents) and at three time points for the offspring (neonatal, childhood [age 7], and adolescence [age 17]). The current study used offspring cord blood at birth. Consent for biological samples has been collected in accordance with the Human Tissue Act (2004).

Methods for methylation measurements in ALSPAC have been described previously. Briefly, cord blood was collected according to standard procedures. DNA methylation assays and data pre-processing were performed at the University of Bristol as part of the ARIES project. DNA was extracted using standard protocol and was bisulfite-converted using the Zymo EZ DNA MethylationTM kit (Zymo, Irvine, CA). DNA methylation was then measured using the Infinium HM450 BeadChip assay (Illumina Inc., San Diego, CA), according to the standard protocol. Arrays were scanned using an Illumina iScan. An initial review of data quality was assessed using GenomeStudio (version 2011.1). A semi-random approach (sampling criteria were in place to ensure that all time points were represented on each array) was used to distribute ARIES samples across slides to minimise the possibility of potential confounding by batch. Data were normalised using the *meffil* R package[5] using the functional normalisation approach.

*Maternal dietary data*

In ALSPAC, maternal dietary intake during pregnancy was assessed using a 43-item food frequency questionnaire (FFQ) mailed to participants at approximately 32 weeks of gestation. This FFQ did not quantify portion sizes but queried the frequency of consumption of various food items. Nutrient intakes (e.g., total energy, macronutrients, micronutrients) were estimated by applying standard UK portion sizes and nutrient composition data to the reported frequencies.[6–8]

This FFQ was not formally validated as a complete instrument. However, selected items, particularly fish and oily fish consumption, have shown validity against nutritional biomarkers, and an adapted version of the questionnaire was subsequently validated against repeated 24-hour dietary recalls in pregnant women.[9,10]

*Covariates*

Offspring sex assigned at birth and maternal age at delivery were obtained from obstetric records; maternal age was used as a continuous variable in years. Unless stated otherwise, the remaining covariates, other than dietary intake, were self-reported by questionnaire in early pregnancy. Maternal education was dichotomised as below A-levels (non-compulsory exams taken at the age of 18 years) (lower) vs. A-levels and above (higher). Parity was ascertained at 18 weeks of gestation as the number of previous live births and was coded as none vs. at least one. Maternal smoking during pregnancy, reported in early and again in late (~32 weeks) pregnancy, was defined as no smoking or quitting in the first trimester vs. sustained smoking throughout pregnancy. Maternal body mass index (BMI) was calculated from self-reported height and pre-pregnancy weight, reported at ~12 weeks of gestation. Maternal total energy intake was estimated in kcal/day from the FFQ described above, by applying standard UK portion sizes and nutrient composition data to the reported frequencies. Maternal dietary supplementation was defined as no supplement use by 18 weeks of gestation vs. use of at least one of iron, zinc, calcium, folic acid, multivitamins or “other” by 18 weeks of gestation.

*Funding*

The UK Medical Research Council and Wellcome (Grant ref: 217065/Z/19/Z) and the University of Bristol provide core support for ALSPAC. DNA methylation data in the ALSPAC cohort were generated as part of the UK BBSRC-funded (BB/I025751/1 and BB/I025263/1) Accessible Resource for Integrated Epigenomic Studies (ARIES, http://www.ariesepigenomics.org.uk).

*Acknowledgement*

We are extremely grateful to all the families who took part in this study, the midwives for their help in recruiting them, and the whole ALSPAC team, which includes interviewers, computer and laboratory technicians, clerical workers, research scientists, volunteers, managers, receptionists and nurses. The ARIES DNA methylation data used in this analysis were generated in the Bristol Bioresource Laboratory Illumina Facility, University of Bristol.

### Generation R

(EWAS analyst: Leanne K. Küpers)

*Cohort description*

The Generation R Study is a prospective population-based cohort in Rotterdam, the Netherlands[11,12]. All pregnant women residing in Rotterdam with a delivery date between April 2002 and January 2006 were invited to participate. The Medical Ethical Committee of Erasmus MC, University Medical Center Rotterdam, approved the study, and informed consent was obtained for all participating children. In total, 9,778 mothers were enrolled in the Generation R study. The present analyses were limited to mothers of Dutch national origin, since nutrition generally differs between ethnic groups, and the FFQ was validated for the assessment of dietary intake in a Dutch population. The study was conducted in accordance with the guidelines proposed in the World Medical Association Declaration of Helsinki and was approved (MEC-198.782.2001.31) by the Medical Ethics Committee at Erasmus MC, University Medical Center Rotterdam, The Netherlands. Written consent was obtained for all participants.

*DNA methylation data*

DNA extracted (using the salting-out method) from blood samples taken at birth (cord blood) was used for this analysis. 500 ng DNA per sample underwent bisulfite conversion using the EZ-96 DNA Methylation kit (Shallow) (Zymo Research Corporation, Irvine, USA). Samples were plated onto 96-well plates in no specific order. Samples were processed with the Illumina Infinium HumanMethylation450 BeadChip (Illumina Inc., San Diego, USA). Preparation and normalisation of the HumanMethylation450 BeadChip array data were performed according to the CPACOR workflow[13] using R. In detail, the .idat files were read using the *minfi* package. Probes that had a detection p-value above background (based on the sum of methylated and unmethylated intensity values) ≥ 1E-16 were set to missing per array. Next, the intensity values were stratified by autosomal and non-autosomal probes and quantile normalised for each of the six probe type categories separately: type II red/green, type I methylated red/green and type I unmethylated red/green. Beta values were calculated as the proportion of methylated intensity value on the sum of methylated+unmethylated+100 intensities. Arrays with observed technical problems, such as failed bisulfite conversion, hybridisation or extension, as well as arrays with a mismatch between the sex of the proband and the sex determined by the X and Y chromosome probe intensities, were removed from subsequent analyses. Additionally, only arrays with a call rate > 95% per sample were processed further. Probes on the X and Y chromosomes were excluded from the dataset. The final dataset contained information on 458,563 CpGs.

*Maternal dietary data*

In Generation R, maternal dietary data were collected using a modified version of a validated semi-quantitative 293-item FFQ[14]. Maternal nutritional intake was registered around the median 13.5 weeks of gestation, 95% range 10.1-21.8 weeks, with the past three months as the reference period.

*Covariates*

Offspring sex was obtained from midwife and hospital registries. Maternal age at delivery was reported by the mother in a questionnaire and was used as a continuous variable in years. Maternal education was self-reported, and the highest level attained was dichotomised as below higher education (lower) vs. higher education and above (higher). Parity was ascertained by questionnaire during pregnancy and was coded as no previous delivery vs. at least one previous delivery. Maternal smoking during pregnancy was self-reported and was defined as no smoking or quitting in the first trimester vs. sustained smoking throughout pregnancy. Maternal BMI was calculated from self-reported height and weight; pre-pregnancy BMI was used where available, otherwise BMI in early pregnancy (before 16 weeks of gestation) was used. Maternal total energy intake was estimated in kcal/day from the FFQ described above, using the Dutch food composition table. Supplementation was defined as no supplement use vs. use of at least folic acid (periconceptionally or at or before 10 weeks of gestation), or of vitamins or compounds in the past six months.

*Funding*

The general design of the Generation R Study is made possible by financial support from the Erasmus MC, Erasmus University Rotterdam, the Netherlands Organization for Health Research and Development and the Ministry of Health, Welfare and Sport. The DNA methylation data were funded by a grant from the Netherlands Genomics Initiative (NGI)/Netherlands Organisation for Scientific Research (NWO) Netherlands Consortium for Healthy Aging (NCHA; project nr. 050-060-810), by funds from the Genetic Laboratory of the Department of Internal Medicine, Erasmus MC, and by a grant from the National Institute of Child Health and Human Development (R01HD068437).

This project received funding from the European Joint Programming Initiative “A Healthy Diet for a Healthy Life” (JPI HDHL, NutriPROGRAM project, ZonMw the Netherlands no.529051022 and PREcisE project ZonMw the Netherlands no.529051023).

*Acknowledgement*

The Generation R Study is conducted by Erasmus MC, University Medical Center Rotterdam in close collaboration with the School of Law and Faculty of Social Sciences of the Erasmus University Rotterdam, the Municipal Health Service Rotterdam area, Rotterdam, the Rotterdam Homecare Foundation, Rotterdam and the Stichting Trombosedienst & Artsenlaboratorium Rijnmond (STAR-MDC), Rotterdam. We gratefully acknowledge the contribution of children and parents, general practitioners, hospitals, midwives and pharmacies in Rotterdam. The study protocol was approved by the Medical Ethical Committee of Erasmus MC, Rotterdam. Written informed consent was obtained for all participants. The generation of the DNA methylation array data for the Generation R Study was executed by the Genomics Core Facility at Erasmus MC, the Netherlands.

### INfancia y Medio Ambiente (INMA)

(EWAS analyst: Joana Llauradó)

*Cohort description*

Population-based birth cohorts were established as part of the INMA (INfancia y Medio Ambiente [Environment and Childhood]) Project in several regions of Spain following a common protocol (<http://www.proyectoinma.org/> ). This project aims to study the associations between pre- and postnatal environmental exposures and growth, health, and development from early fetal life until adolescence and has been described previously in detail[15]. Pregnant women were enrolled during the 1^st^ trimester of pregnancy at public primary health care centres or public hospitals. Detailed measurements were performed using ultrasound and physical examinations, and biological samples were collected. Informed consent was obtained from all participants, and the study was approved by the Hospital Ethics Committees in each participating region. Blood DNA methylation data were assessed with the Infinium HumanMethylation450 BeadChip in the INMA Sabadell subcohort, at birth, 4 years, and 9y. In the current study, INMA contributed to the methylation data assessed at birth. Data are available for 385 out of the 742 children enrolled in the subcohort. Children with good DNA quality, with follow-up information, with genetic data (when possible), and mostly of European ancestry were selected.

*DNA methylation data*

Cord blood was extracted using the Chemagen kit (Perkin Elmer). DNA concentration was determined by a NanoDrop spectrophotometer (Thermo Scientific) and with the Quant-iT PicoGreen dsDNA Assay Kit (Life Technologies). Blood methylation data were produced in two laboratories: the Genome Analysis Facility of the University Medical Center Groningen (UMCG) in Holland as part of the MeDALL project, and the Bellvitge Biomedical Research Institute (IDIBELL) in Barcelona as part of the BREATHE project. Both laboratories randomised the samples in batches and followed the Illumina protocol for the Infinium HumanMethylation450 BeadChip. Briefly, 500 ng of DNA was bisulfite-converted using the EZ 96-DNA methylation kit, and DNA methylation was measured through hybridisation on the BeadChips. BeadChips were scanned with an Illumina iScan, and image data were uploaded into the Methylation Module of Illumina’s analysis software GenomeStudio, and converted into β-values. Two blood samples with overall low quality (*MethylAid* package)[16] and three blood samples discordant for sex (*shinyMethyl* package)[17] were removed. After applying a stringent detection p-value of 1.10E-16[13], 18 blood samples with a call rate < 98% were excluded. A further 7,136 probes with a call rate < 95% were also removed. Probes with a high detection p-value, probes on the sex chromosomes, and control probes were removed. Probes with cross-hybridising problems and probes designed to detect genetic polymorphisms were flagged but not removed, as these were excluded centrally at the meta-analysis stage. Data was normalised with the functional normalisation method[18], with prior background correction with Noob implemented in the *minfi* package[19].

*Maternal dietary data*

In INMA, maternal dietary data were collected using a biomarker-validated 101-item FFQ with standard units and serving sizes specified for each food item[20]. Maternal nutritional intake was registered in the first trimester, at around 12 weeks of gestation, with the first trimester as the reference period.

*Covariates*

Offspring sex was obtained from obstetric records. Maternal age at delivery was self-reported by the mother and was used as a continuous variable in years. Maternal education was collected by questionnaire and was returned as an ordinal variable (until primary/ESO = 1, secondary = 2, and university = 3). Parity was ascertained at 12 weeks of gestation and was coded as no previous delivery vs. at least one previous delivery. Maternal smoking during pregnancy was collected by questionnaire and was defined as no smoking during pregnancy vs. any smoking during pregnancy. Maternal BMI was calculated from measured height and self-reported pre-pregnancy weight, collected by questionnaire at enrolment at 12 weeks of gestation. Maternal total energy intake was estimated in kcal/day from the first-trimester FFQ described above, using the US Department of Agriculture food composition tables and other published sources. Maternal dietary supplementation was defined as no supplement use vs. use of any vitamin supplements during pregnancy.

*Funding*

This study was funded by grants from Instituto de Salud Carlos III (Red INMA G03/176; CB06/02/0041; PI041436; PI081151 incl. FEDER funds), Generalitat de Catalunya-CIRIT 1999SGR 00241, Fundació La marató de TV3 (090430), EU Commission (261357-MeDALL: Mechanisms of the Development of ALLergy), and European Research Council (268479-BREATHE: BRain dEvelopment and Air polluTion ultrafine particles in scHool childrEn). We acknowledge support from the Spanish Ministry of Science and Innovation and the State Research Agency through the “Centro de Excelencia Severo Ochoa 2019-2023” Program (CEX2018-000806-S), and support from the Generalitat de Catalunya through the CERCA Program.

*Acknowledgement*

We particularly thank all the cohort participants for their generous collaboration. A full roster of the INMA Project Investigators can be found at: <http://www.proyectoinma.org/presentacioninma/listado-investigadores/en_listado-investigadores.html>.

### Norwegian Mother, Father, and Child Cohort Study (MoBa)

(EWAS analyst: Christian M Page)

*Cohort description*

MoBa is a population-based pregnancy cohort study conducted by the Norwegian Institute of Public Health. Participants were recruited from all over Norway from 1999 to 2008. Women consented to participation in 41% of pregnancies. The cohort includes approximately 114,500 children, 95,200 mothers and 75,200 fathers. The current study is based on version 12 of the quality-assured data files released for research in 2019. The establishment of MoBa and initial data collection were based on a license from the Norwegian Data Protection Agency and approval from the Regional Committees for Medical and Health Research Ethics. The MoBa cohort is currently regulated by the Norwegian Health Registry Act. The current study was approved by the Regional Committees for Medical and Health Research Ethics of South/East Norway (ref: 2018/1256).[21–23]

*DNA methylation data*

Details of the DNA methylation measurements and quality control for the MoBa-1 participants were previously described, and the same protocol was implemented for the MoBa-2 participants[24]. Briefly, umbilical cord blood samples were collected at birth and frozen at -80°C. All biological material was obtained from the Biobank of the MoBa study. Bisulfite conversion was performed using the EZ-96 DNA Methylation kit (Zymo Research Corporation, Irvine, CA). In MoBa-1 and MoBa-2, DNA methylation was measured at 485,577 CpGs in cord blood using Illumina's Infinium HumanMethylation450 BeadChip; in MoBa-4 and MoBa-8, DNA methylation was measured in cord blood using the Illumina Infinium MethylationEPIC BeadChip. Raw intensity (.idat) files were handled in R using the *minfi* package to calculate the methylation level at each CpG as the beta-value (β = intensity of the methylated allele (M)/(intensity of the unmethylated allele (U) + intensity of the methylated allele (M) + 100)), and the data were exported for quality control and processing. Control probes (N = 65) and probes on the X and Y chromosomes were excluded. Remaining CpGs with > 10% missing in methylation data were also removed. Samples indicated by Illumina to have failed or to have an average detection p-value across all probes < 0.05, and samples with a sex mismatch, were also removed. The two different probe designs were accounted for by applying the intra-array normalisation strategy Beta Mixture Quantile dilation (BMIQ). A total of 659, 372, 781, and 911 mother-infant pairs from MoBa-1, MoBa-2, MoBa-4, and MoBa-8, respectively, were included in the present analysis. Detailed information about MoBa DNA methylation datasets is provided at: <https://github.com/folkehelseinstituttet/mobagen/wiki/Methylation#individual-datasets>.

*Maternal dietary data*

In MoBa, maternal dietary intake during pregnancy was assessed using a detailed, self-reported, semi-quantitative FFQ administered at approximately 22 weeks of gestation (MoBa Q2). This FFQ was specifically developed and validated for pregnant women in MoBa and used from 2002 through 2008. It included ~255 food and beverage items and queried consumption over the first half of pregnancy. Standard portion sizes were used, and nutrient intakes (e.g., total energy, macro- and micronutrients) were estimated using the Norwegian Food Composition Table (version 2005). The FFQ has been validated against dietary records and biomarkers in blood and 24-h urine in a subsample of MoBa participants.[25–28]

*Covariates*

Offspring sex and maternal age at delivery were obtained by linkage to the Medical Birth Registry of Norway (MBRN); maternal age was used as a continuous variable in years. Unless stated otherwise, the remaining covariates, other than dietary intake, were self-reported in the first MoBa questionnaire (Q1) at ~15-17 weeks of gestation. Maternal education was dichotomised as lower than a university degree vs. a university degree or higher. Parity, also ascertained from the MBRN, was the number of previous live births and was coded as none vs. at least one. Maternal smoking during pregnancy, reported in Q1 and again in Q3 (~30 weeks), was defined as no smoking or quitting in the first trimester vs. sustained smoking throughout pregnancy. Maternal BMI was calculated from self-reported pre-pregnancy weight and height. Maternal total energy intake was estimated in kcal/day from the FFQ described above, using the Norwegian Food Composition Table (version 2005). Maternal dietary supplementation was defined as no supplement use by 15 weeks of gestation vs. use of at least one of 22 vitamin and mineral supplements as reported in Q1 (~15-17 weeks).

*Funding*

The Norwegian Mother, Father and Child Cohort Study was supported by the Norwegian Ministry of Health and Care Services and the Ministry of Education and Research. For this work, MoBa 1 and 2 were supported by the Intramural Research Program of the NIH, National Institute of Environmental Health Sciences (Z01-ES-49019) and the Norwegian Research Council/BIOBANK (grant no 221097). This work was partly supported by the Research Council of Norway through its Centres of Excellence funding scheme, project number 262700.

*Acknowledgement*

We are grateful to all the participating families in Norway who took part in this ongoing cohort study. We thank Jakob Mjånes and Elin Alsaker of the National Institute of Public Health (Bergen, Norway), Dr Frank Day of NIEHS and Dr Jianping Jin of Westat (Durham, NC) for expertise in data management and computational assistance.

### NorthPop

(EWAS analyst: Richard Lundberg-Ulfsdotter & Kushan Kumara De Silva Ranakombu)

*Cohort description*

Between May 2016 and September 2025, all pregnant women in Västerbotten county were invited to participate in the NorthPop Birth Cohort Study (NorthPop) together with their partner and child (current pregnancy)[29]. Families are followed longitudinally until the child is 7 years old, with ethical permission for follow-up for an additional eight years via national registers for participants who have provided consent. The data collection includes web-based questionnaires and biological samples. During pregnancy, questionnaires are answered by the mother and the partner. A series of questionnaires is administered when the child is 4 months, 9 months, 18 months, 2 years, 3 years, and 7 years old. Umbilical cord blood is collected in EDTA vacutainer tubes and separated into plasma, buffy coat and erythrocyte fractions using centrifugation. In the current study, DNA was extracted from 200 µL buffy coat samples using the FlexiGene DNA kit (Qiagen), according to the standard protocol, and then eluted and stored in Tris-EDTA buffer. Concentration and purity were determined using NanoDrop (Thermo Fisher Scientific). All samples were handled and stored until analysis at Biobanken Norr, Umeå, Sweden. A total of 605 newborns with DNA methylation data from primipara singleton pregnancies were included. Ancestry is not recorded in NorthPop. The NorthPop study was approved by the Regional Ethical Review Board in Umeå, Sweden, 2014/224-31. Written informed consent was obtained from both parents.

*DNA methylation data*

Methylation profiling was performed with the Infinium MethylationEPIC BeadChip, and the results were analysed with GenomeStudio 2011.1 from Illumina Inc. All samples included for analysis in this project passed Illumina’s “probe call rate” > 0.98 limit. The ENmix package was used to pre-process the methylation data. Before preprocessing, SNP-related probes, probes with a call rate P-value<0.01 and probes with missing values in more than 20% of samples were removed. Background correction of methylation signal intensities was made with the ENmix algorithm. We applied inter-array normalisation with the quantile method and probe-type bias adjustment using the RCP (Regression on Correlated Probes) method. Finally, cell counts were estimated using a cord blood reference in *minfi* and FlowSorted.Blood.EPIC packages.

*Maternal dietary data*

In NorthPop, dietary data were collected from the pregnant women through a validated web-based self-reported food frequency questionnaire (FFQ) administered at 35 weeks of gestation[30,31]. The FFQ included 125 food items, of which the majority were reported in five different frequencies: never or rarely, 1-3 times/week, 4-6 times/week, 1-2 times/day, or ≥3 times/day. Beverages were reported in seven frequencies: never or rarely, 1-3 glasses/month, 1-3 glasses/week, 4-6 glasses/week, 1-2 glasses/day, 3-4 glasses/day, and ≥5 glasses/day, except milk and milk replacement for which participants reported the total amount/day consumed in deciliter (dl). For bread, slices/day were reported together with information on the type of bread most often consumed. Participants were asked to rank consumed bread types from 1 (most often consumed) to a maximum of 6 (least often consumed). As the FFQ did not include plant-based alternatives to yoghurt or ice cream, a few women who self-reported a vegan diet were classified as lacto-ovo-vegetarians.

*Covariates*

Offspring sex was obtained from maternity care records. Maternal age at delivery was derived from personal identity numbers and used as a continuous variable in years. Maternal education was extracted from the Swedish longitudinal integrated database for health insurance and labour market studies (LISA) and was dichotomised into a lower level (pre-secondary education shorter than 9 years; pre-secondary education of 9 years; upper secondary education of a maximum of 2 years; secondary education of 3 years) and a higher level (post-secondary education shorter than 3 years; post-secondary education of 3 years or longer, excluding doctoral education; postgraduate education). Parity was excluded as a covariate because all women included in this analysis were nulliparous (i.e., no previous delivery at the time of pregnancy). Maternal smoking was obtained from the Swedish Pregnancy Register as tobacco use at gestational weeks 30-32, coded as any versus none. Maternal BMI was obtained from the Swedish Pregnancy Register, calculated from weight measured at the first antenatal visit. Maternal total energy intake was estimated in kcal/day from the FFQ described above using food composition data. Maternal dietary supplementation was obtained from the pregnancy questionnaire, which asked which of 24 listed supplement types had been taken during the preceding six months, and from supplement preparations recorded in the Swedish Pregnancy Register. It was coded as no supplement use vs. use of at least one supplement at any time point during pregnancy.

*Funding*

The NorthPop infrastructure receives funding from Västerbotten County Council and Umeå University (MD and CEW) and has received infrastructure grants from The Kempe Foundations (JCSMK23-0155) and FORTE (2024-01645). DNA extraction, methylation profiling and data analyses were funded by grants from the Swedish Asthma and Allergy Foundation (grant number: F2018-0027 (SH)), the Swedish Research Council (grant number 2019-01187 (SH)), the Swedish Heart-Lung Foundation (grant number 2020-0473 (SH)) and FORMAS (grant number 2021-01098 (SH)). The funding bodies had no role in study design, data collection and analysis, nor in the preparation of the manuscript.

*Acknowledgement*

We acknowledge all participating families in the NorthPop study; the NorthPop project team for recruitment, follow-up, and blood samplings of study participants; and the personnel at Biobanken Norr, Västerbotten county council. Methylation profiling was performed by the SNP&SEQ Technology Platform in Uppsala (www.genotyping.se). The facility is part of the National Genomics Infrastructure (NGI) in Sweden and the Science for Life Laboratory. The SNP&SEQ Platform is also supported by the Swedish Research Council and the Knut and Alice Wallenberg Foundation.

### Project Viva

(EWAS analyst: Peiyuan Huang & Sheryl L. Rifas-Shiman)

*Cohort description*

Project Viva[32] is a prospective pre-birth cohort study based in eastern Massachusetts, USA. Between April 1999 and July 2002, pregnant women were recruited at their initial prenatal visits (before 22 weeks of gestation) from eight obstetrical offices of Atrius Harvard Vanguard Medical Associates, a multispecialty group practice. Eligibility criteria included carrying a singleton pregnancy, planning to reside in the area until delivery, and the ability to complete study materials in English. Of 2,341 eligible women, 2,128 had live births. The study was designed to examine prenatal diet and other early-life exposures in relation to maternal, pregnancy, and child health outcomes. Relevant data collection for the present study included in-person visits during pregnancy in the late first (median 9.9 weeks of gestation) and second (median 27.9 weeks of gestation) trimesters, at delivery, and during infancy. At each visit, written informed consent was obtained from the mothers. The study protocols were approved by the Institutional Review Boards of each participating institution.

*DNA methylation data*

Cord blood samples collected at birth were centrifuged within 24 hours of collection. Genomic DNA was extracted from nucleated cells using commercially available PureGene Kits (Fisher, Catalog Nos. A407-4, A416-4; Qiagen, Catalog Nos. 158908, 158912, 158924) and frozen at -80 degrees C. Extracted DNA underwent bisulfite conversion using the Zymo EZ DNA Methylation kit (Zymo Research), and epigenome-wide methylation was measured using the Illumina HM450K microarray. Data were preprocessed using the *minfi* package in R[19]. Failed samples, replicates, non-CpG probes, and probes on X and Y chromosomes were removed. Data were checked for gender mismatch using X and Y chromosomes. CpG sites with low detection p-values were identified and flagged. Raw methylation values were Noob adjusted (background and dye bias adjusted), and methylation values were normalised using a beta-mixture quantile normalisation method.

*Maternal dietary data*

In Project Viva, maternal dietary intake during pregnancy was assessed via a 166-item semi-quantitative FFQ, adapted from the validated Harvard/Willett FFQ for pregnant populations. FFQs were administered twice, in early pregnancy and mid-pregnancy (completed at approximately 11 and 29 weeks of gestation), and food-group intakes from the two FFQs were averaged. The time reference for the 1^st^ FFQ was since the last menstrual period, and for the 2^nd^ FFQ was during the preceding 3 months. Both FFQs included questions on food groups, beverages, and supplement use. Estimated daily energy and nutrient intakes (e.g., total energy, macronutrients, micronutrients) were calculated by multiplying the frequency of intake by standard portion sizes and nutrient composition values using the Harvard nutrient database.[32–34]

*Covariates*

Offspring sex was collected at the delivery interview and, where missing, from medical records. Maternal age at delivery was obtained from medical records and was used as a continuous variable in years. Unless stated otherwise, the remaining covariates, other than dietary intake, were self-reported at the initial prenatal visit. Maternal education was dichotomised as less than a college degree (lower) vs. at least a college degree (higher). Parity was the number of previous live births and was coded as none vs. at least one. Maternal smoking during pregnancy, reported in the first (9-11 weeks) and second (26-28 weeks) trimesters, was defined as no smoking in pregnancy vs. any smoking in pregnancy. Maternal BMI was calculated from self-reported pre-pregnancy weight and height. Maternal total energy intake was estimated in kcal/day from the two FFQs described above, using the Harvard nutrient database, with dietary intakes taken as the mean of the two questionnaires for women with repeated dietary data. Maternal dietary supplementation was defined as no supplement use in early or mid-pregnancy vs. use of at least one of vitamin A, vitamin C, vitamin E, vitamin B6, folate, calcium, iron or zinc in either period.

Maternal race/ethnicity was self-identified. Of the 443 participants included in the present analyses, 328 (74.0%) were non-Hispanic White, 42 (9.5%) Black, 32 (7.2%) Hispanic, 20 (4.5%) Asian, and 21 (4.7%) of mixed or other race/ethnicity. No participants were excluded on the basis of maternal race/ethnicity. In a sensitivity analysis, the EWAS was repeated in non-Hispanic White participants only (N = 328).

*Funding*

Project Viva received grants from the US National Institutes of Health (R01 HD034568, UH3 OD023286, R01 HL111108, R01 NR013945).

*Acknowledgement*

We thank the participants and staff of Project Viva.
