## Supplementary Figures 1-9 for "Maternal adherence to vegetarian and plant-based diets during pregnancy and offspring cord blood DNA methylation: meta-analysis of epigenome-wide association studies"

**Table of contents**

| Supplementary Figure 1 | Histograms and correlograms for plant-based diet indices in each cohort. |
| --- | --- |
| Supplementary Figure 2 | Quantile-quantile plots and lambdas for EWAS results by exposure and model in the meta-analysis and each cohort. |
| Supplementary Figure 3 | Manhattan and volcano plots for EWAS meta-analysis results of the fully-adjusted model, separately for probes available on both 450K and EPIC arrays and probes unique to the EPIC array. |
| Supplementary Figure 4 | Correlation of EWAS meta-analysis results across exposures and models, separately for probes available on both 450K and EPIC arrays and probes unique to the EPIC array. |
| Supplementary Figure 5 | Leave-one-out analysis results for top CpGs at the 5% FDR level. |
| Supplementary Figure 6 | Comparison across different models for CpGs with nominal p-value < 1×10^-5^ from the partially and fully adjusted models. |
| Supplementary Figure 7 | Comparison of EWAS meta-analysis results with and without restricting Project Viva to White participants. |
| Supplementary Figure 8 | Heatmap of overlapping genes annotated to top DMRs at the 5% FDR level across five exposures. |
| Supplementary Figure 9 | Cell- and tissue-specific DNase-I-hypersensitive-site enrichment for top CpGs and DMRs. |

**ALSPAC**

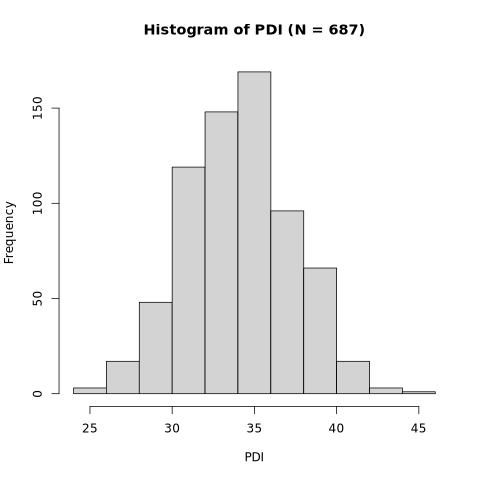

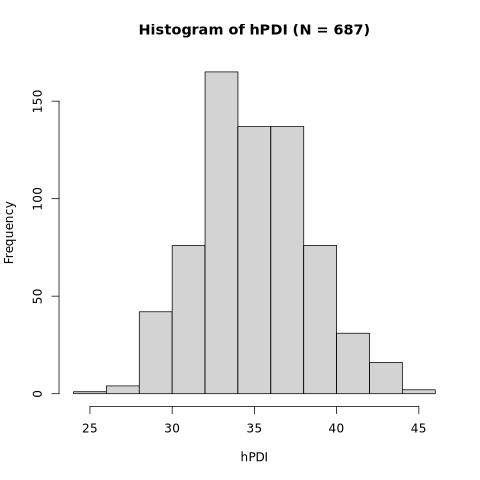

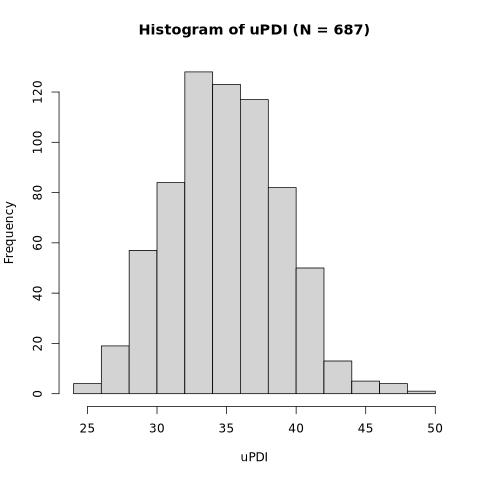

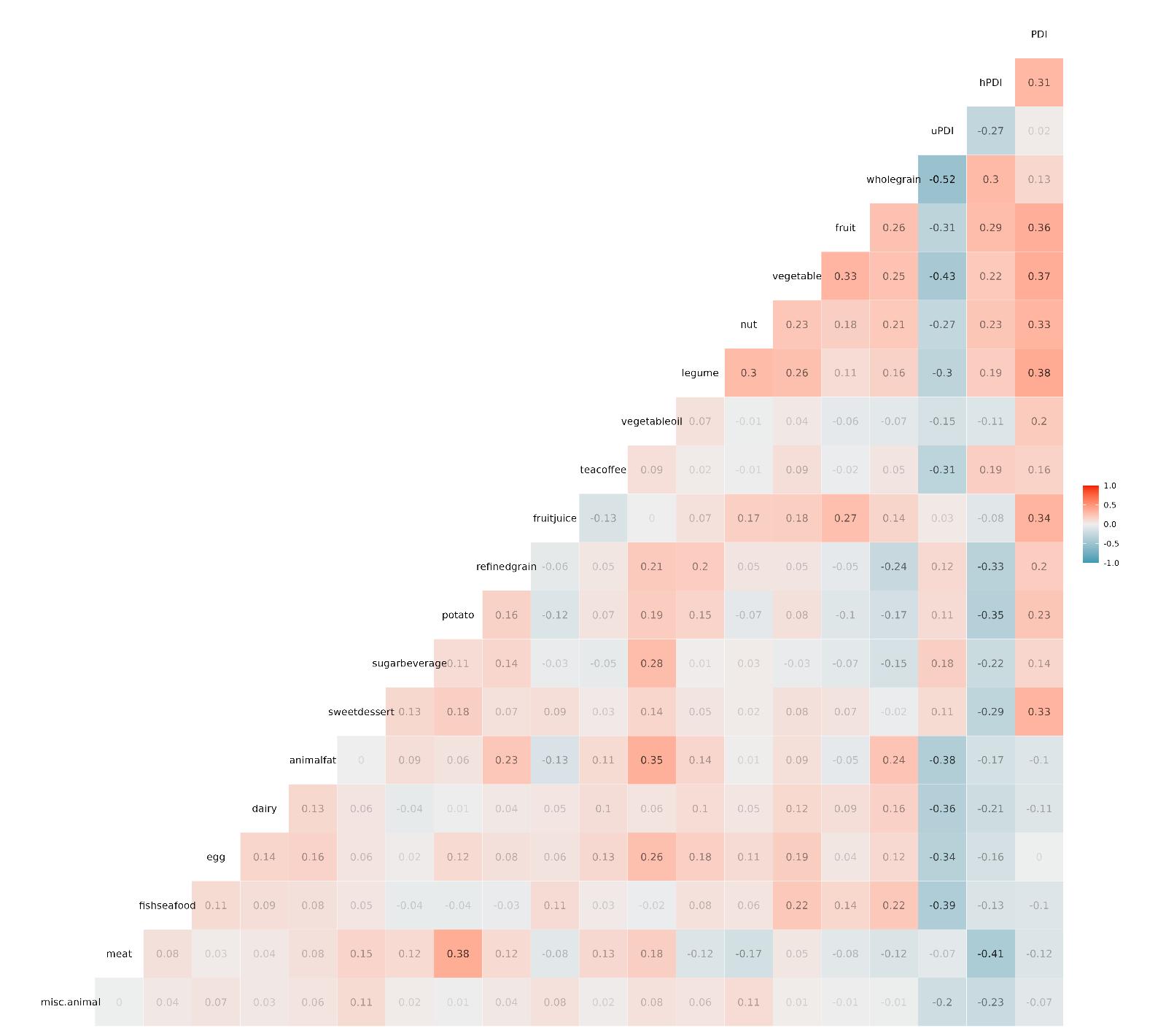

**Generation R**

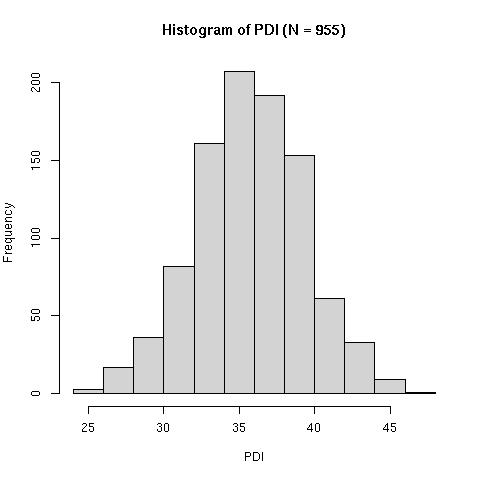

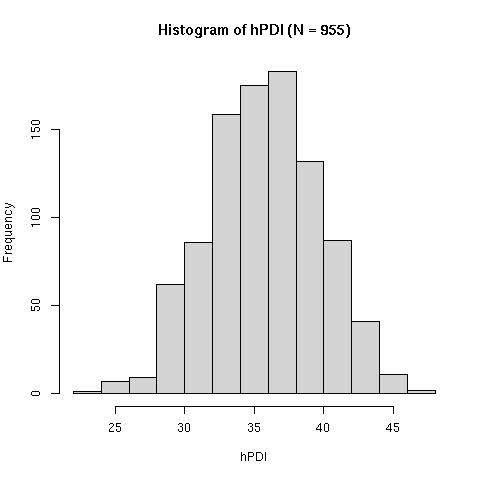

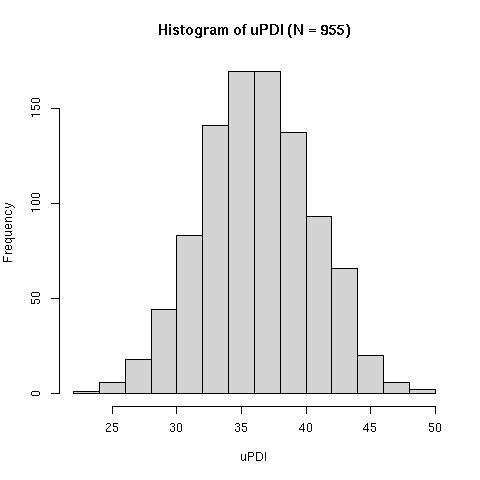

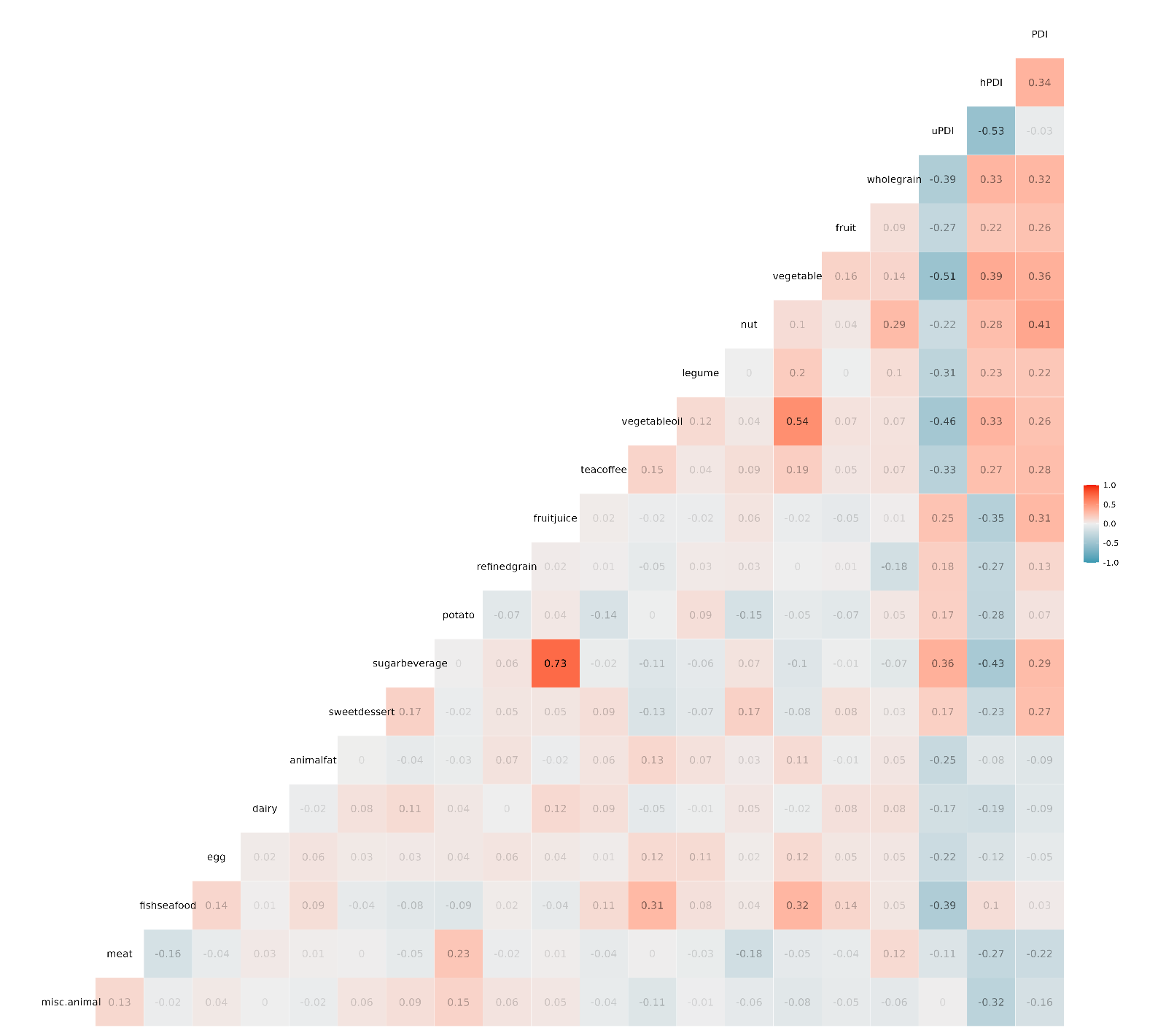

**INMA**

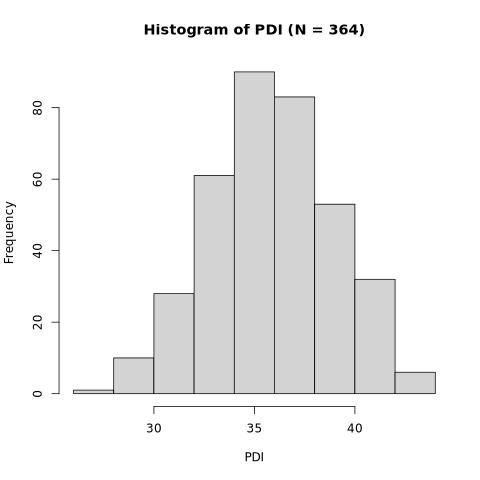

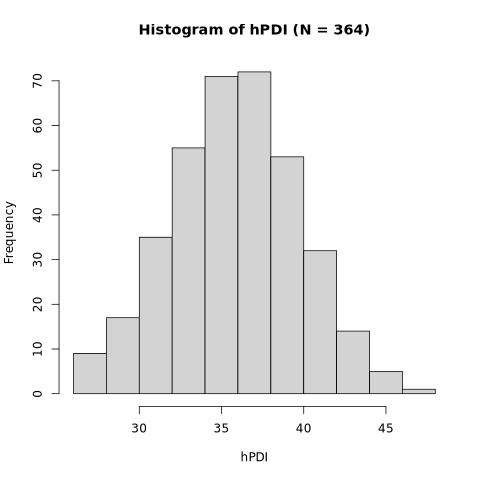

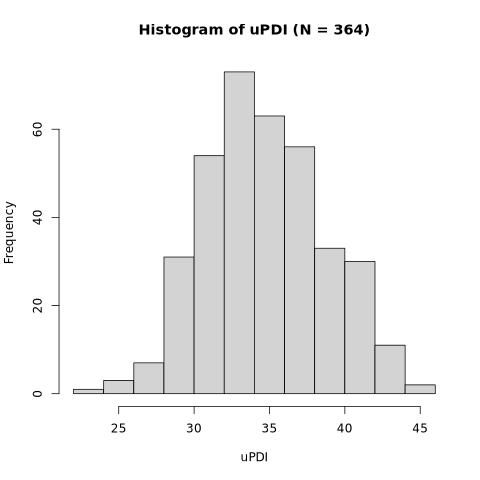

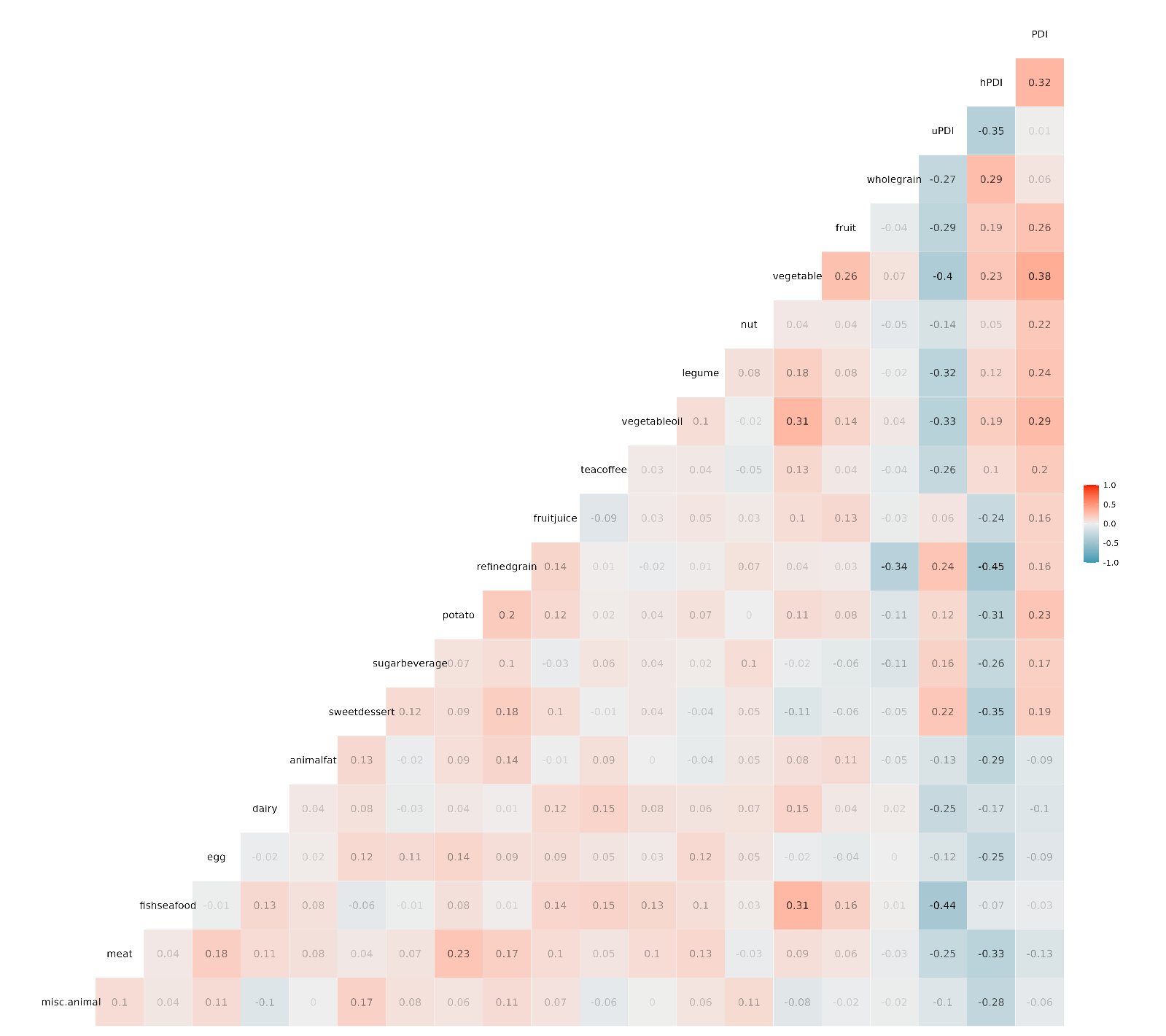

**MoBa-1**

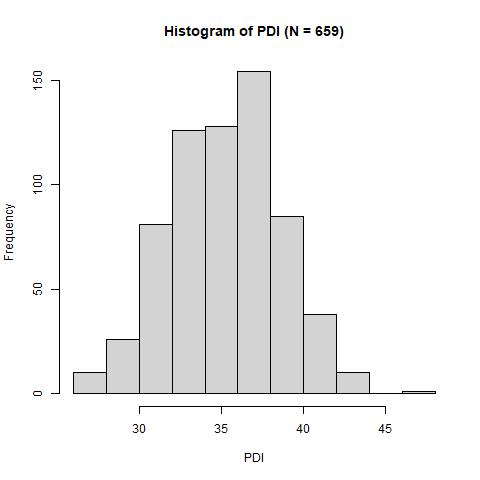

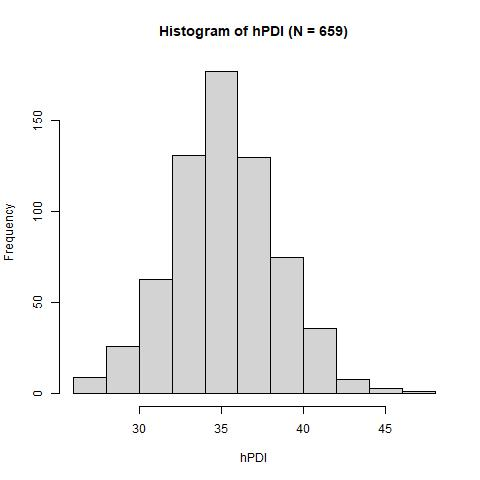

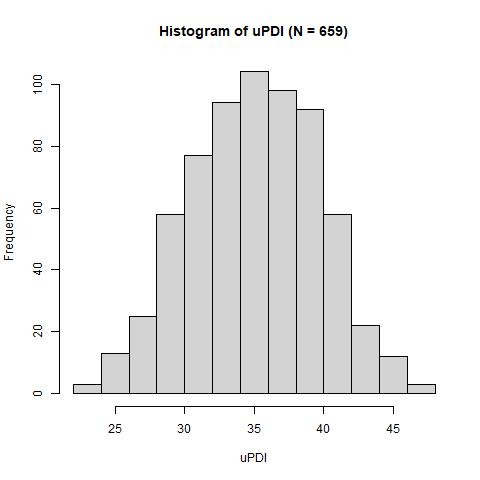

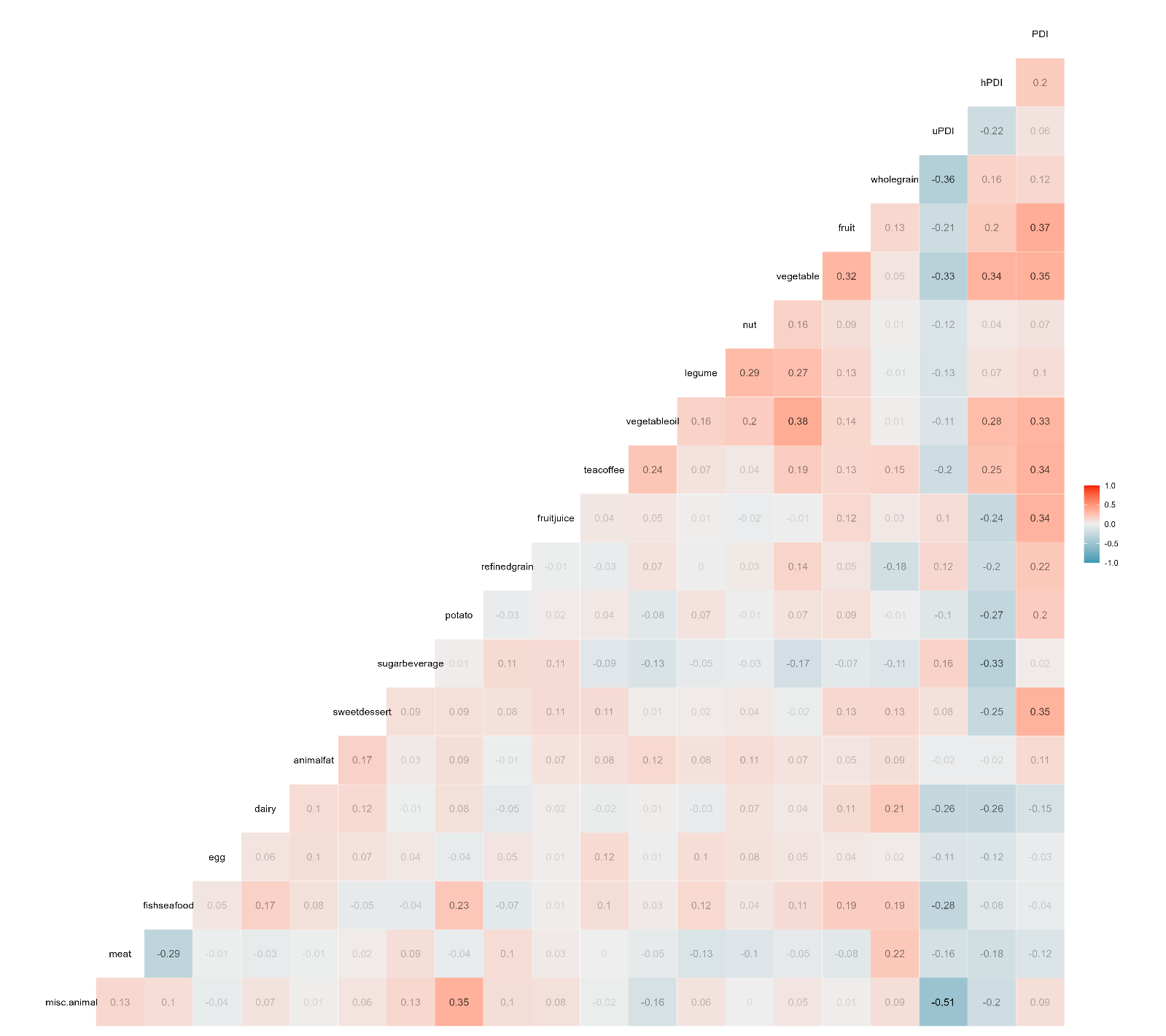

**MoBa-2**

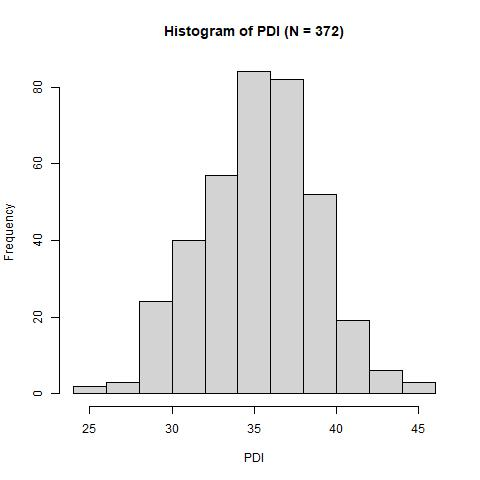

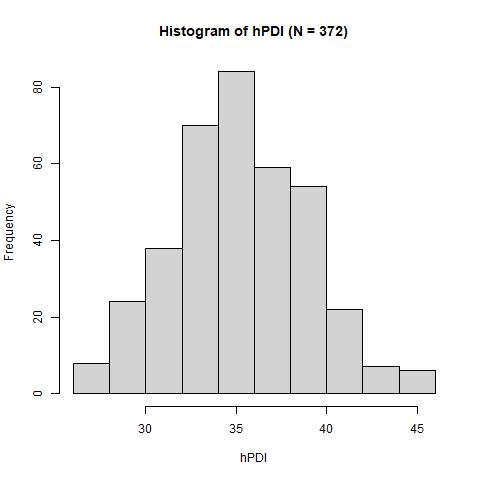

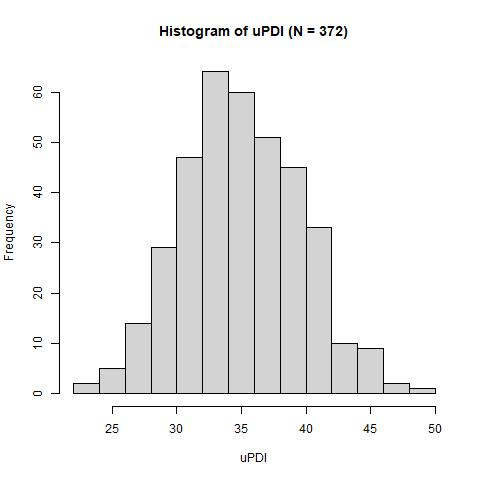

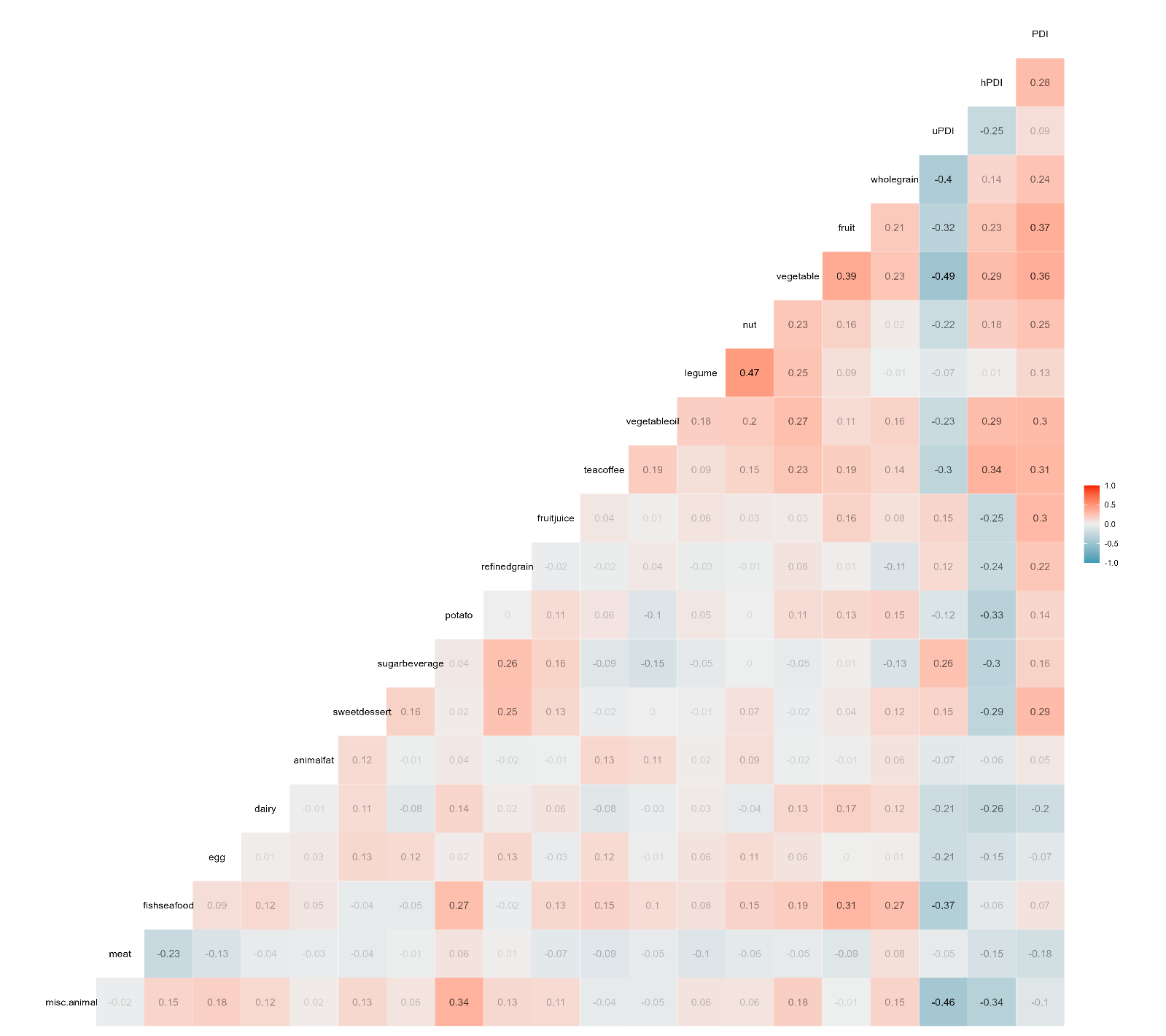

**MoBa-4**

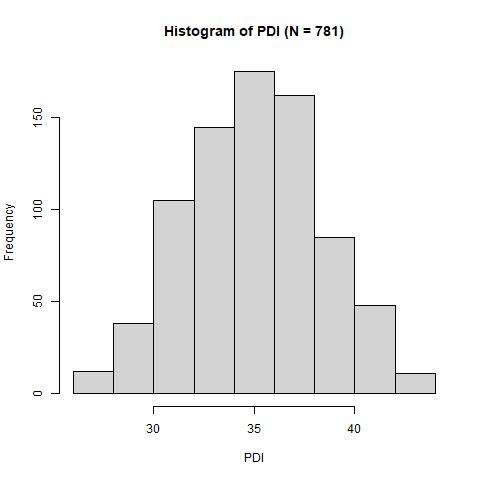

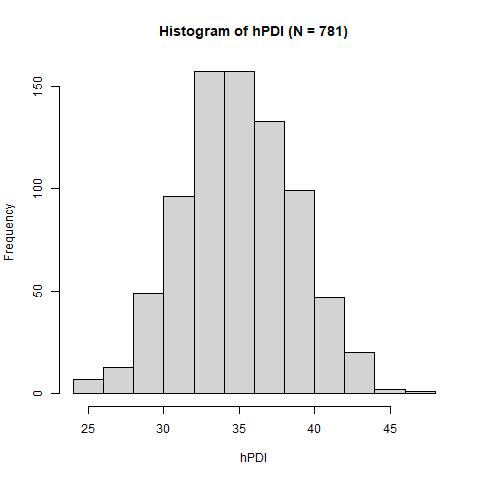

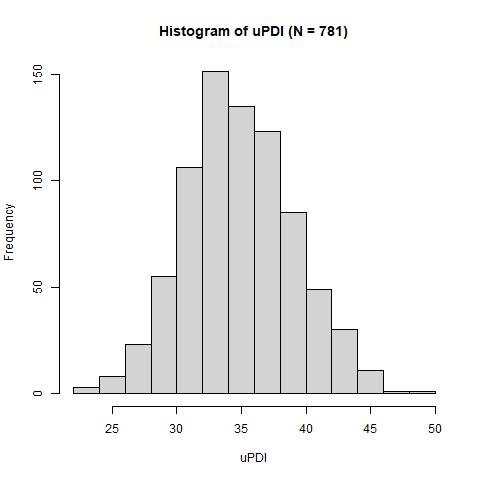

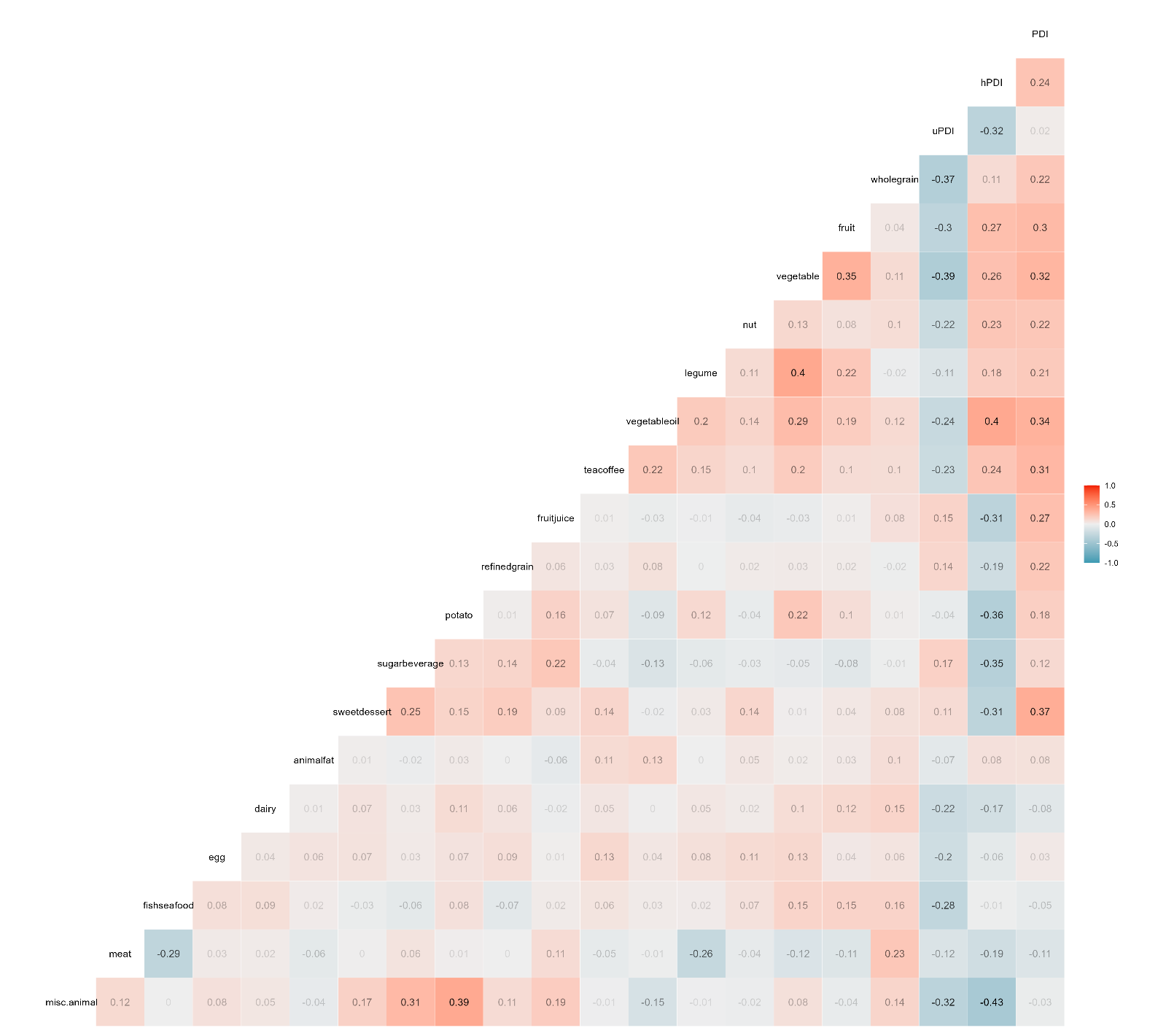

**MoBa-8**

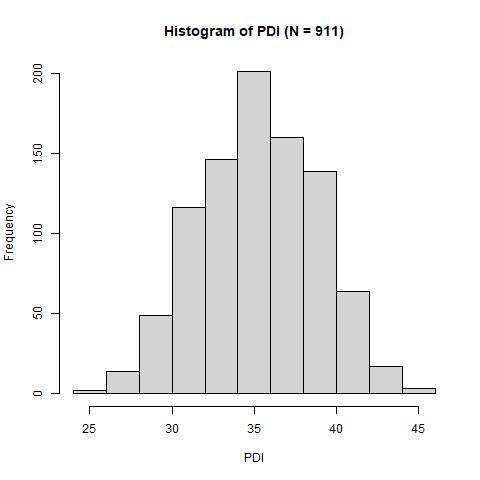

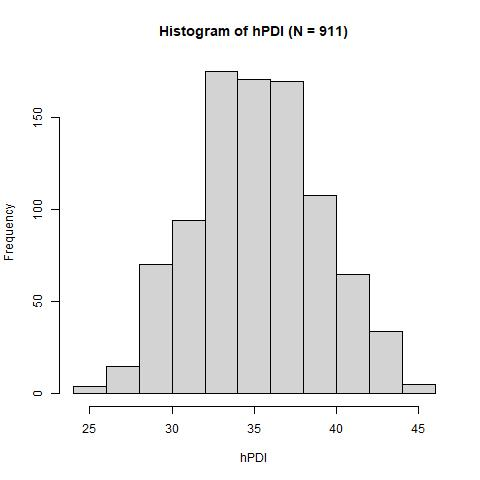

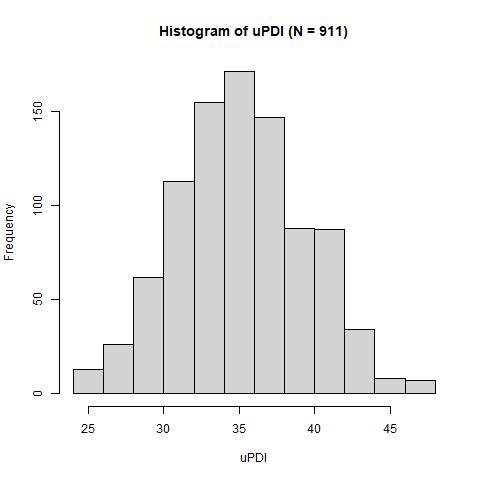

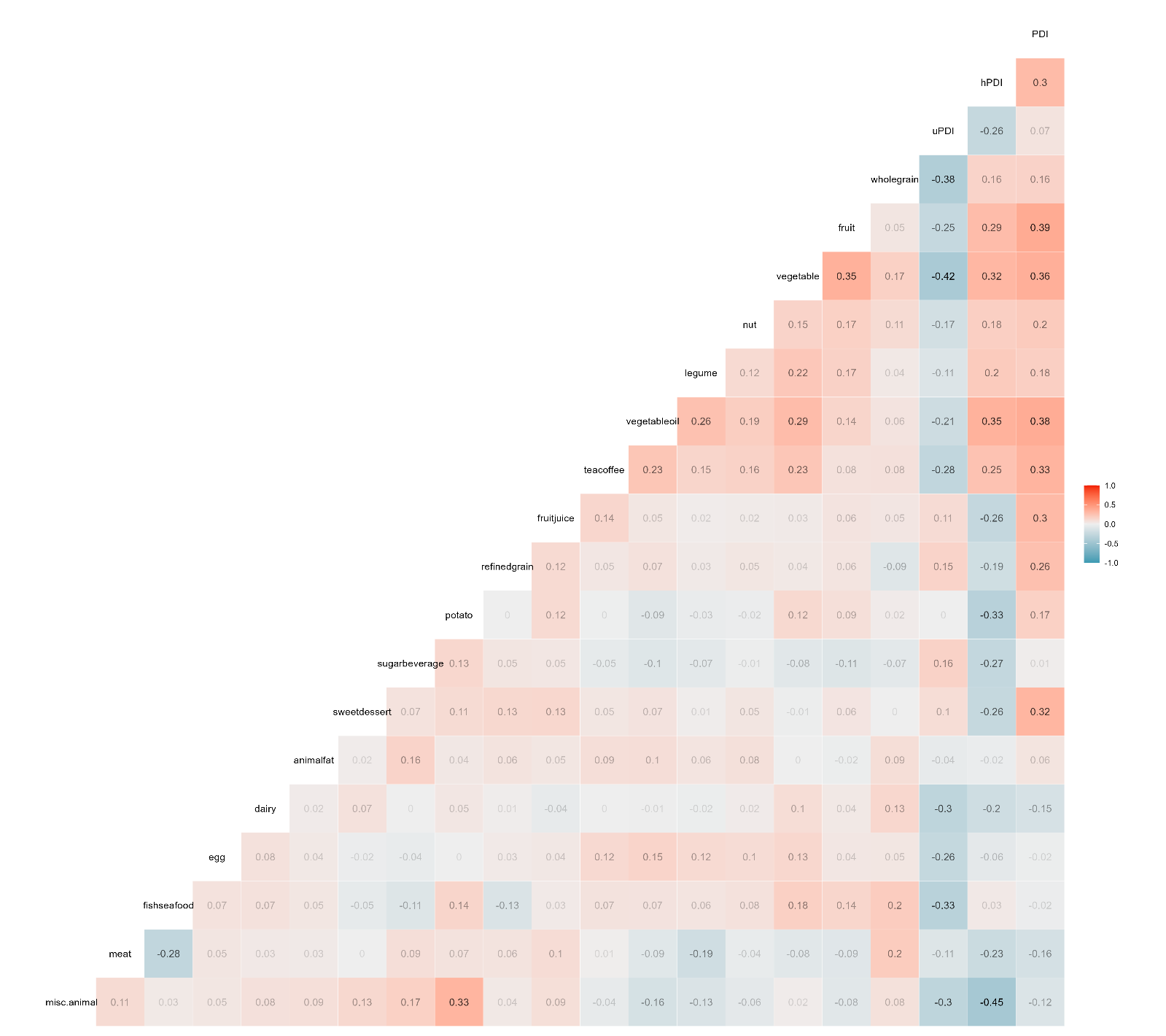

**NorthPop**

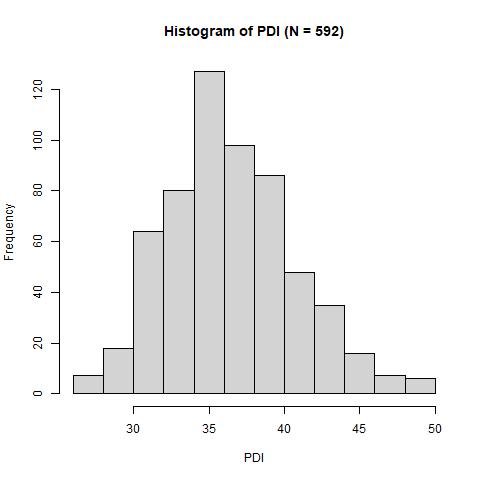

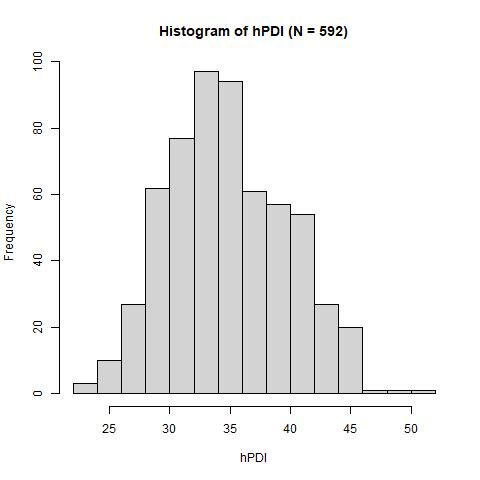

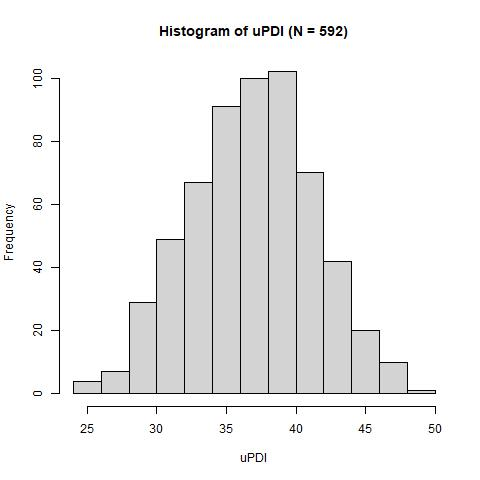

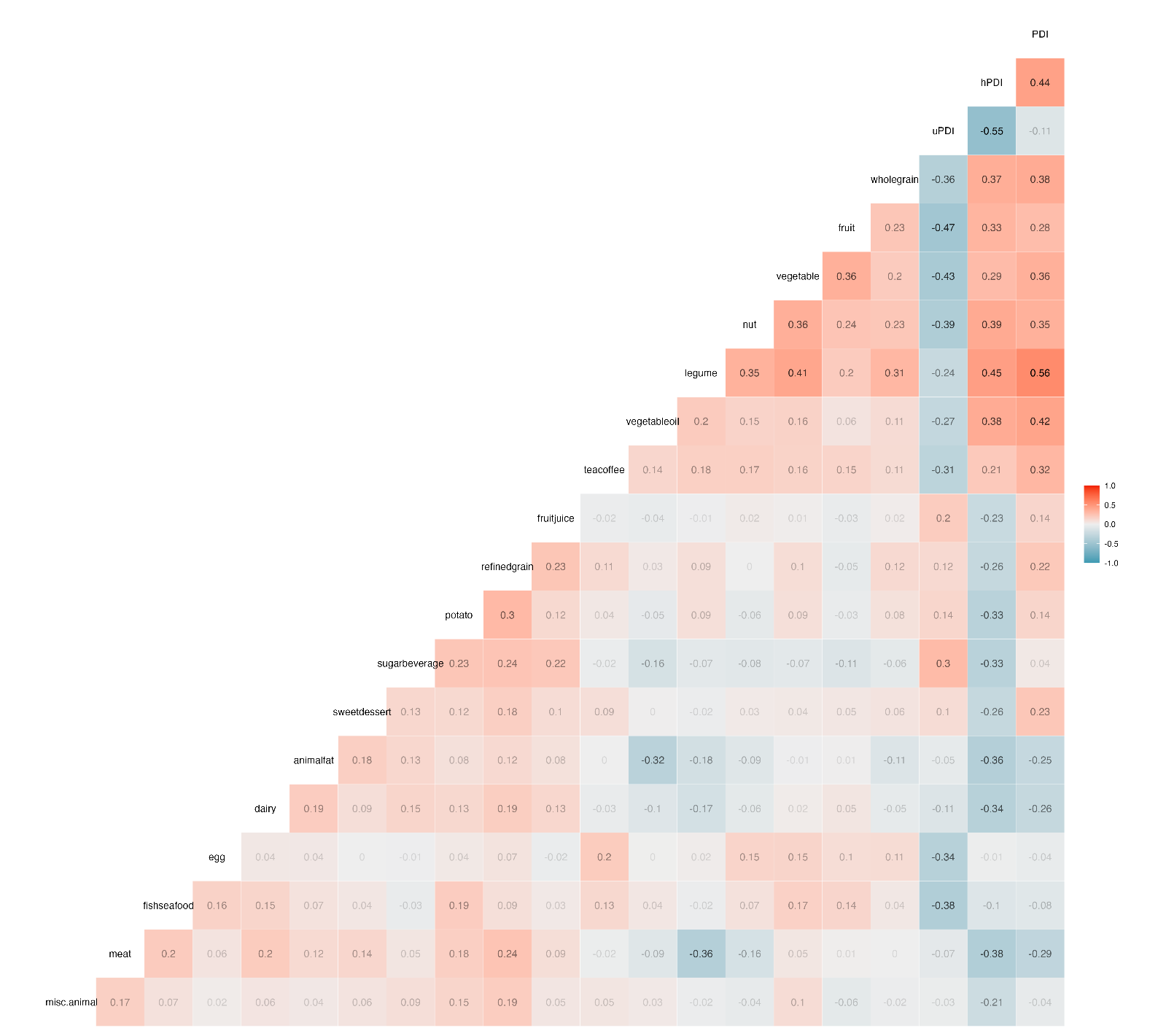

**Project Viva**

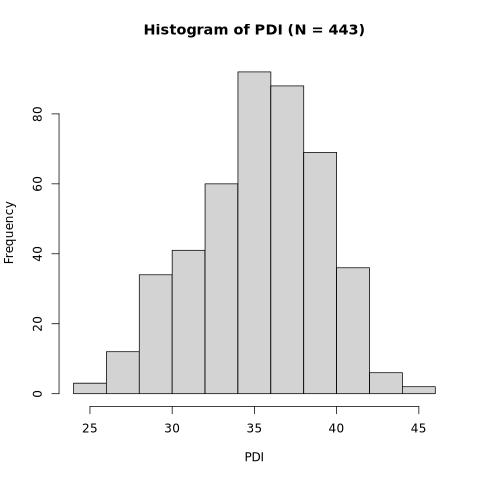

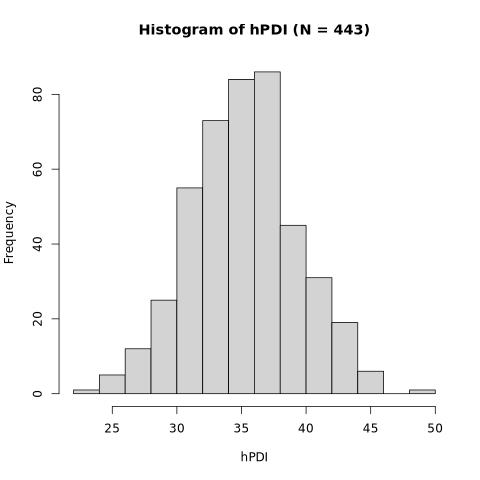

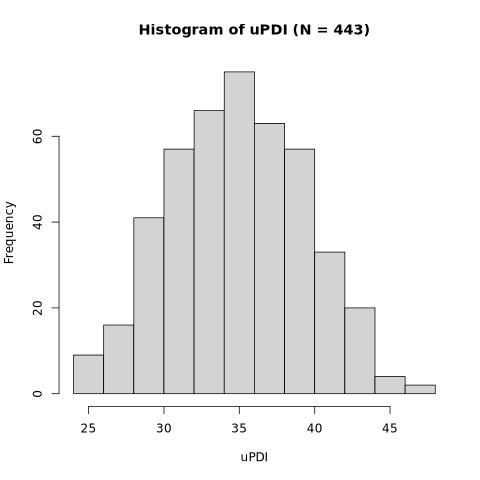

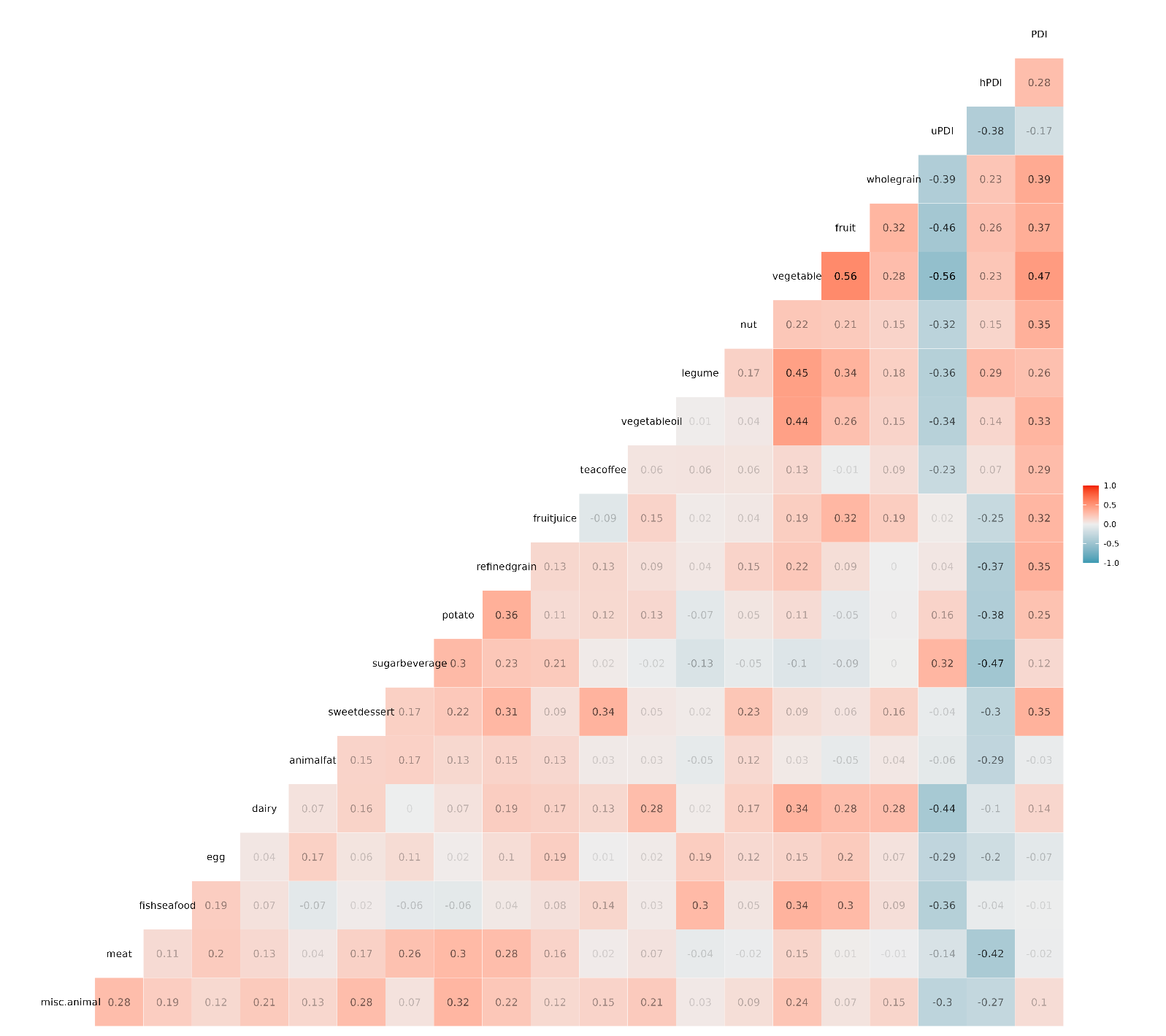

**Supplementary Figure 1. Histograms and correlograms for plant-based diet indices in each cohort.**

For each histogram, **x-axis:** total score of the index; **y-axis:** frequency. For each correlogram, **from right top to left bottom:** overall plant-based diet index (PDI), healthful plant-based diet index (hPDI), unhealthful plant-based diet index (uPDI), whole grains, fruits, vegetables, nuts, legumes, vegetable oils, tea and coffee, fruit juices, refined grains, potatoes, sugar-sweetened beverages, sweets and desserts, animal fat, dairy, eggs, fish and seafood, meat, and miscellaneous animal-based foods; **red:** positive correlation, **blue:** negative correlation.

ALSPAC, Avon Longitudinal Study of Parents and Children. INMA, INfancia y Medio Ambiente. MoBa, Norwegian Mother, Father, and Child Cohort Study. PDI, plant-based diet index. hPDI, healthful plant-based diet index. uPDI, unhealthful plant-based diet index.

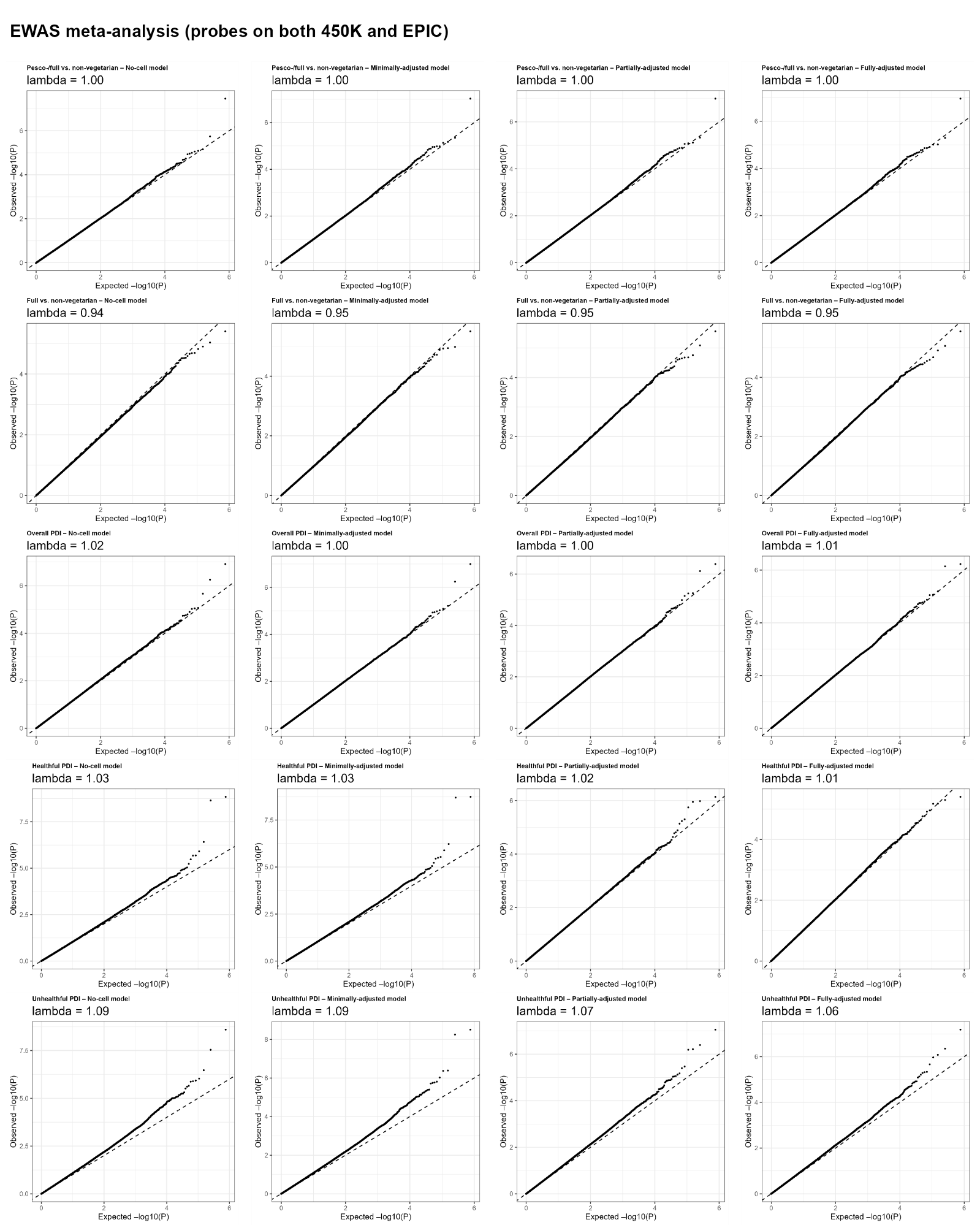

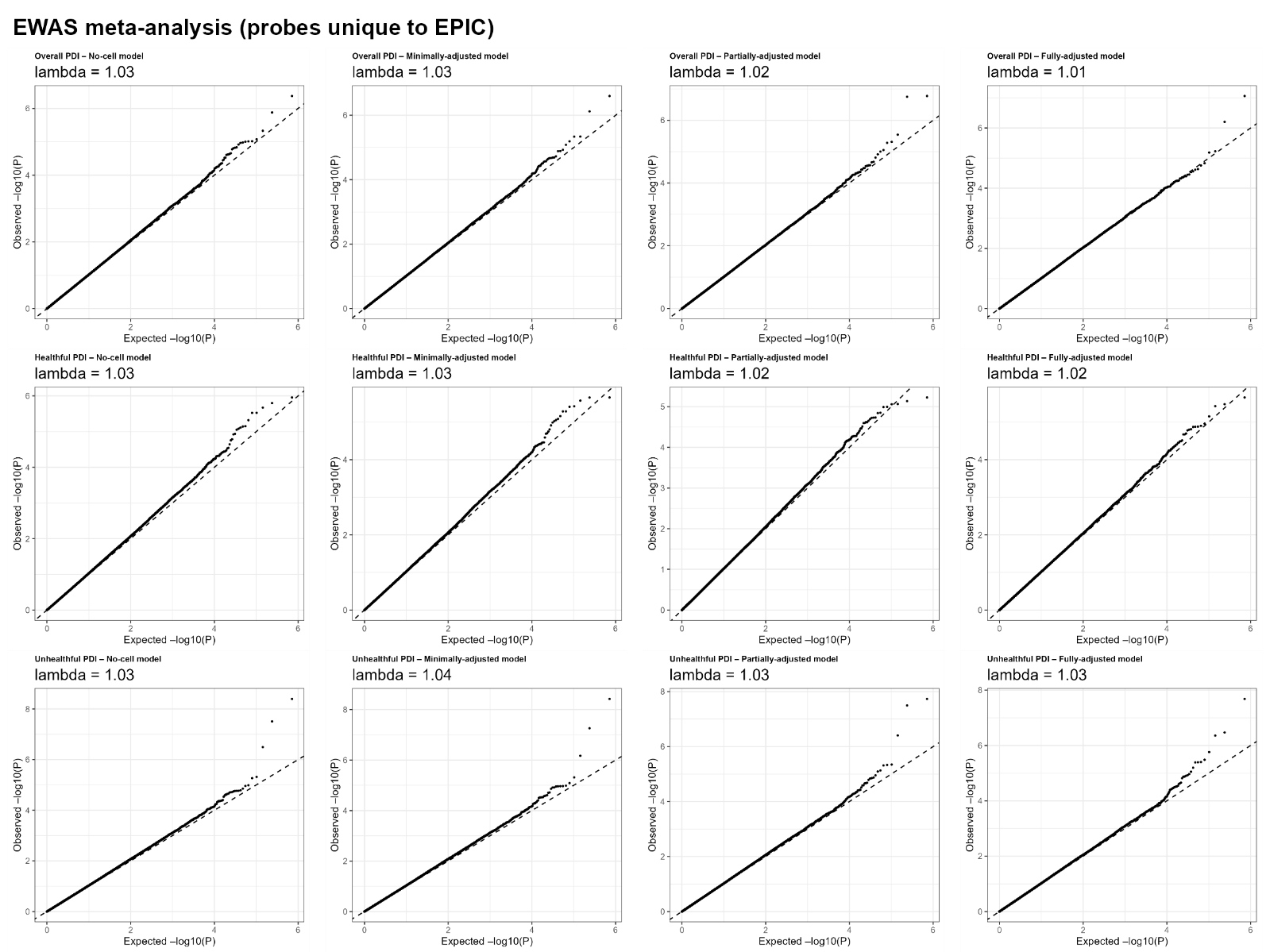

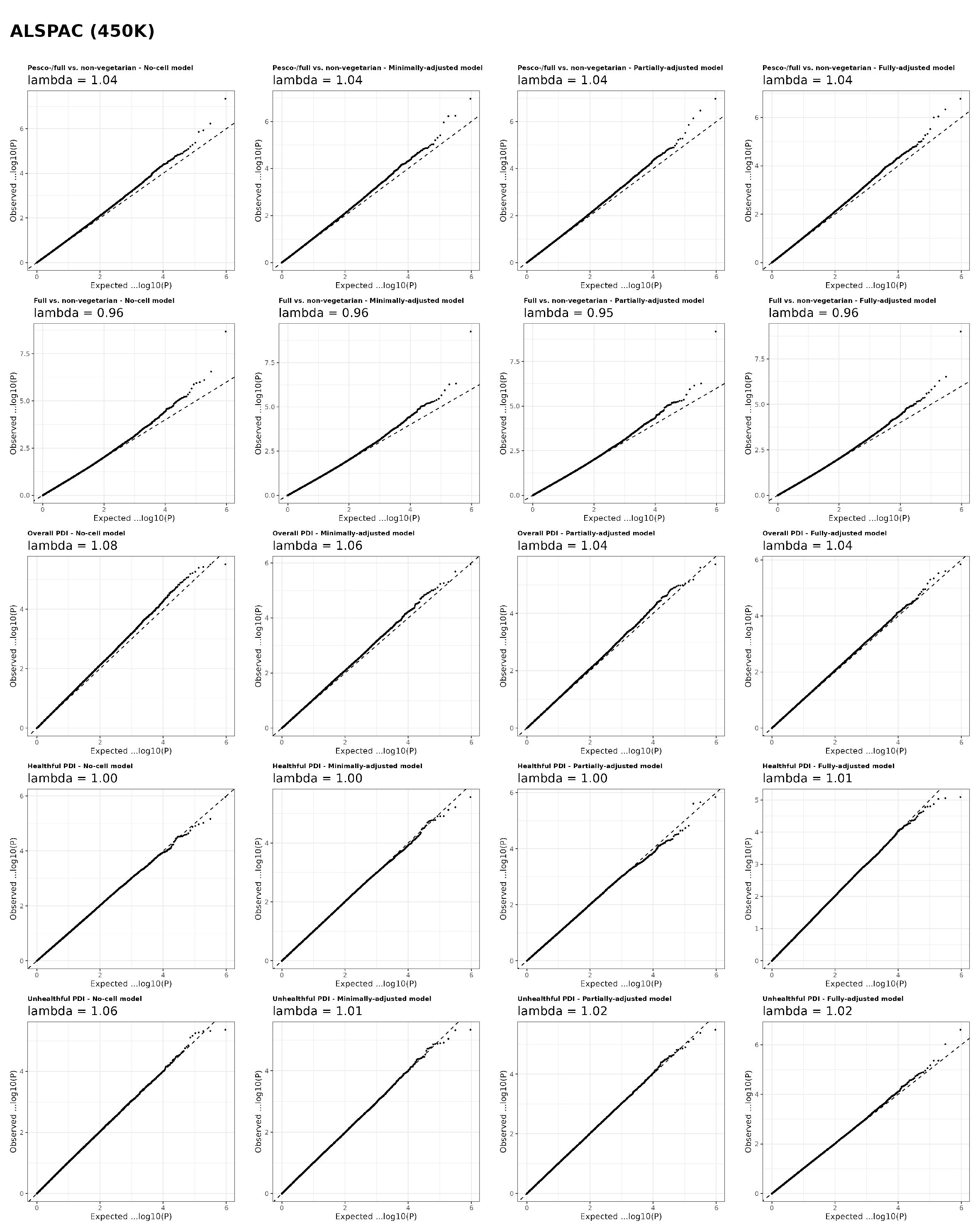

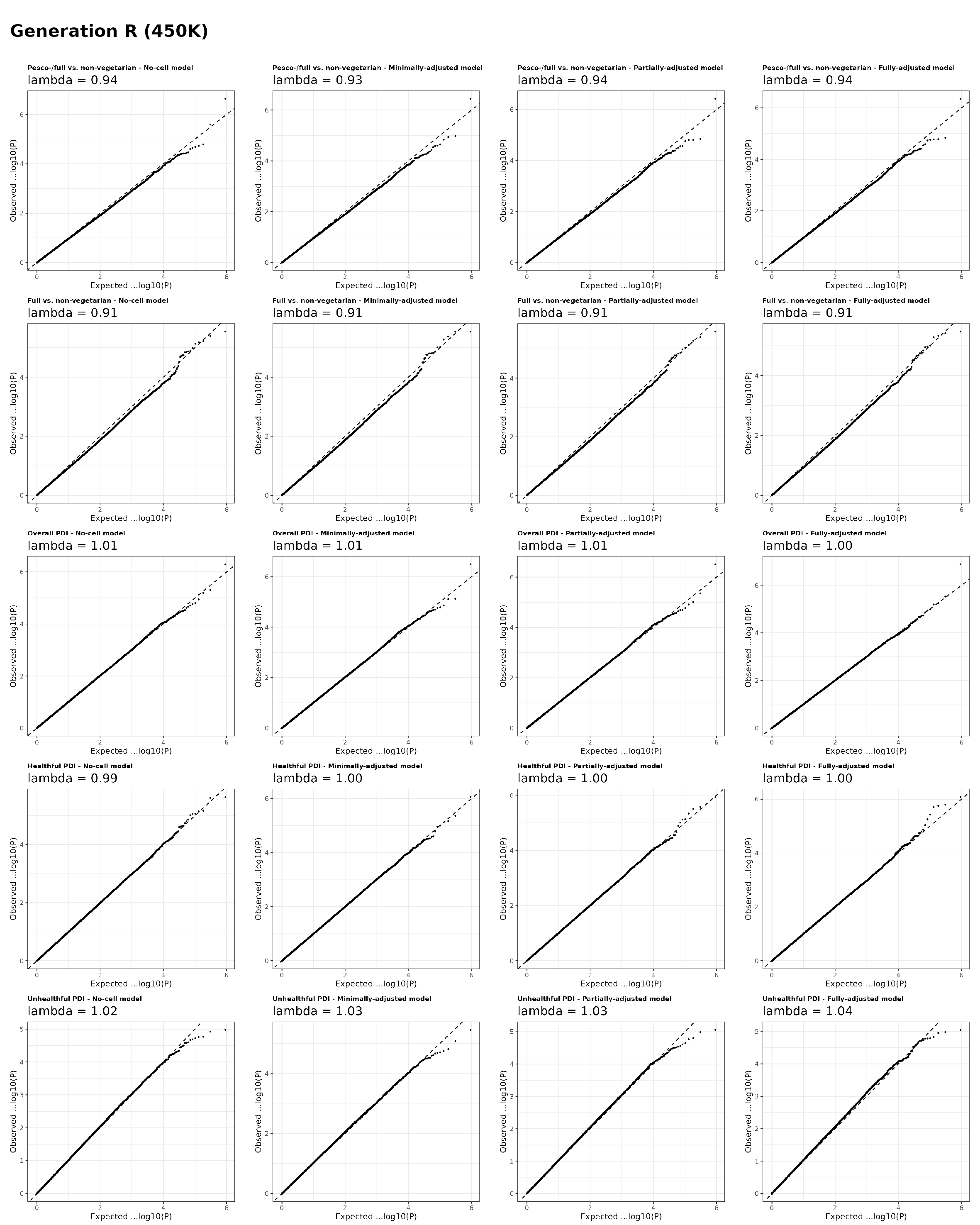

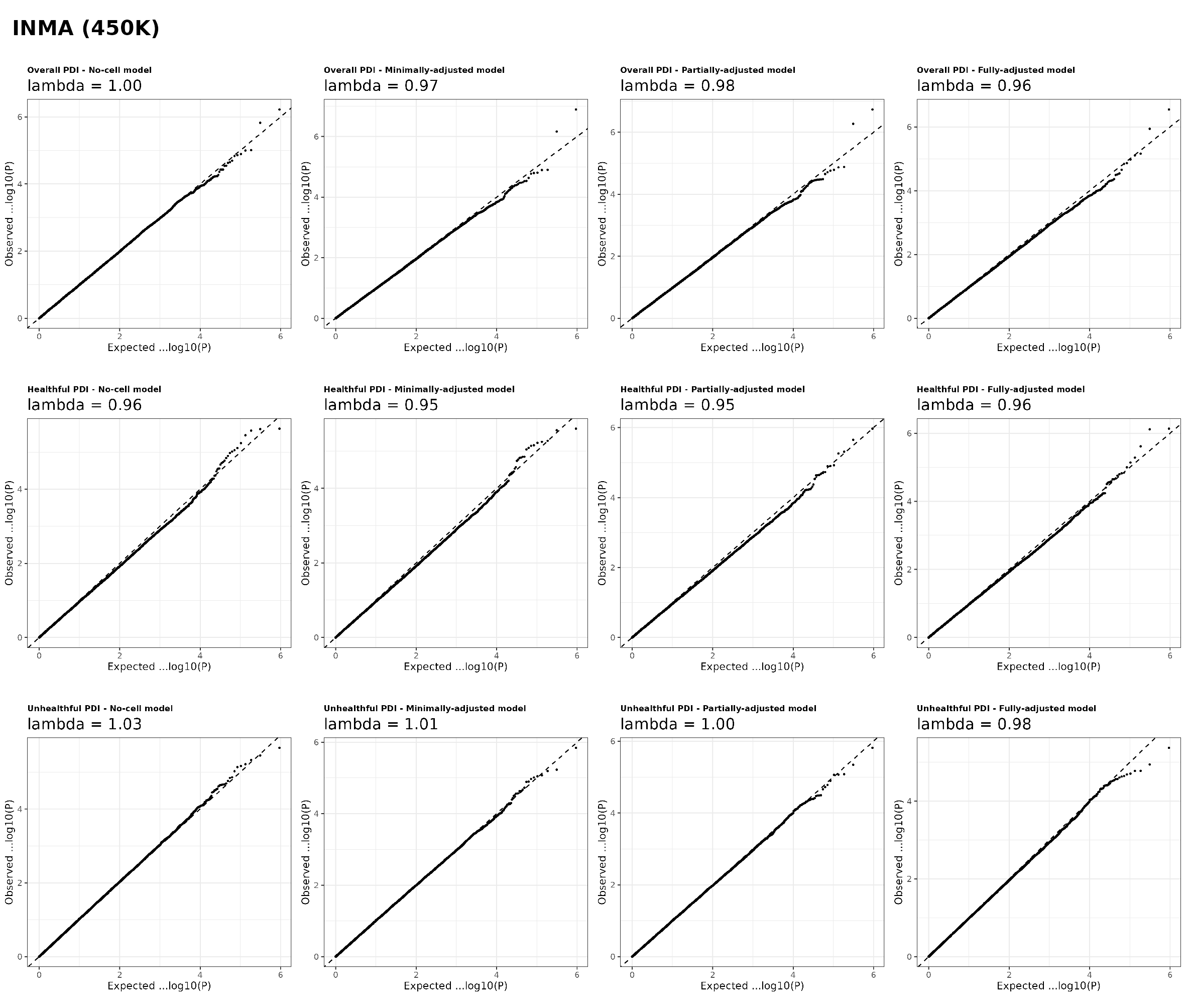

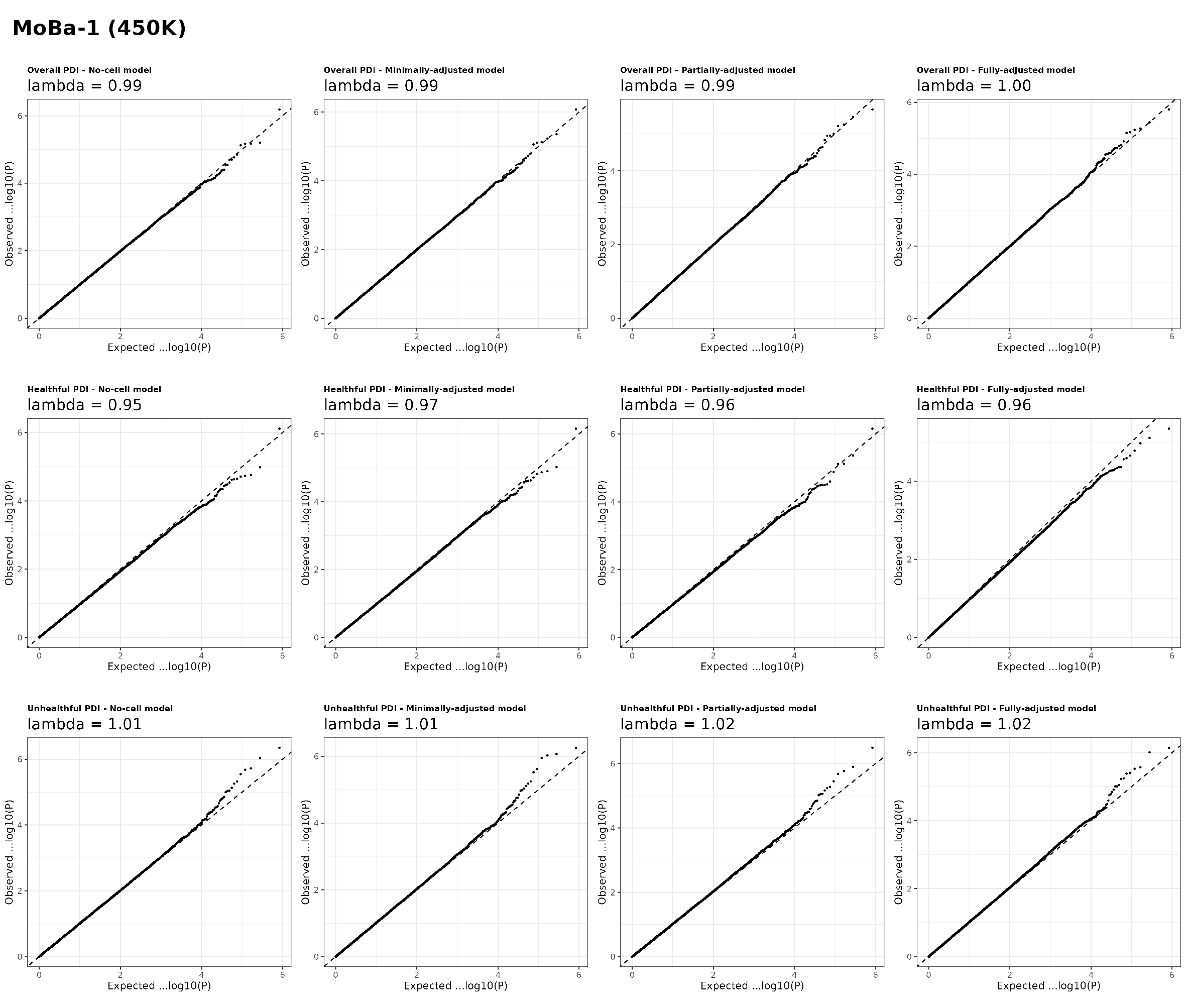

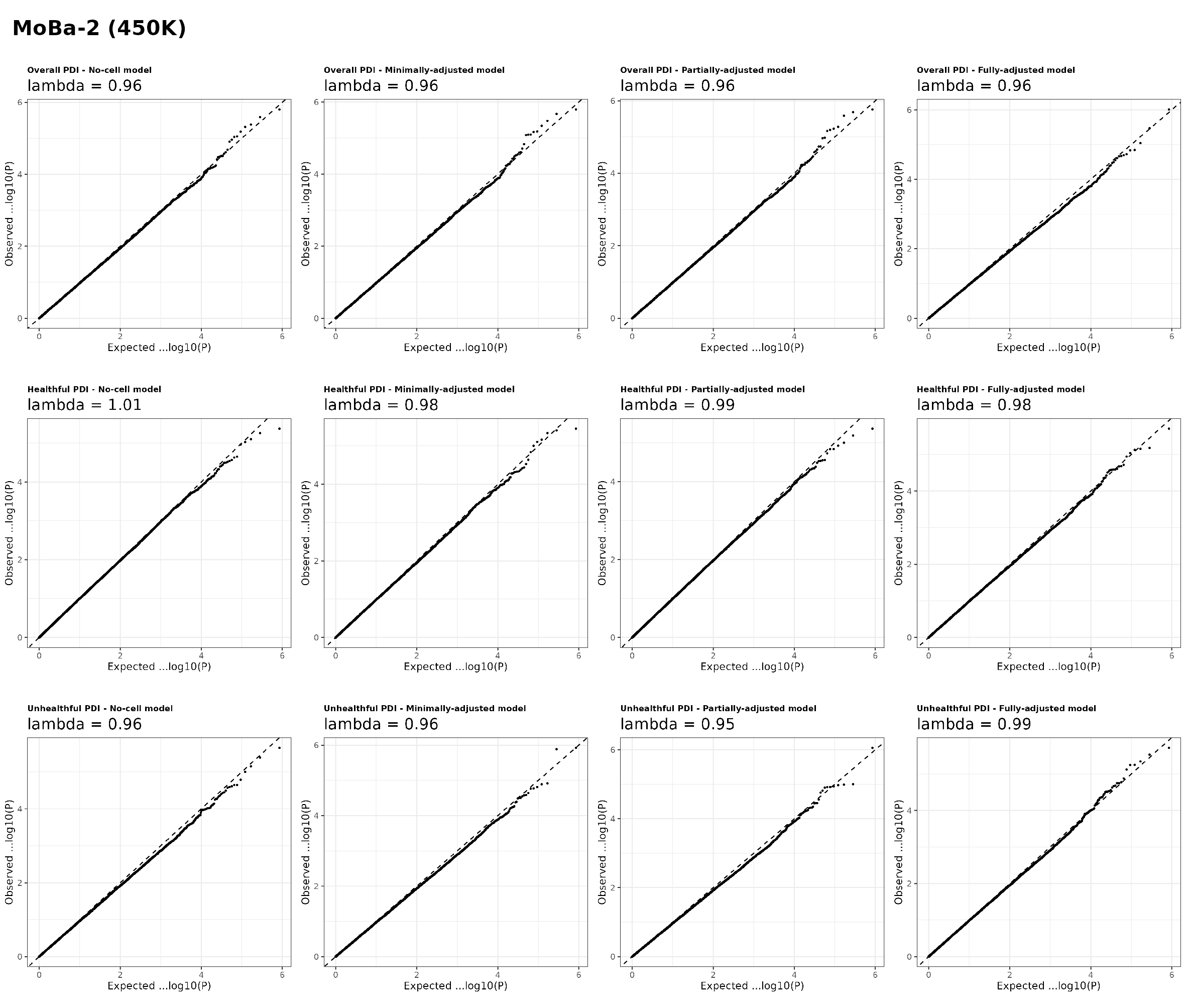

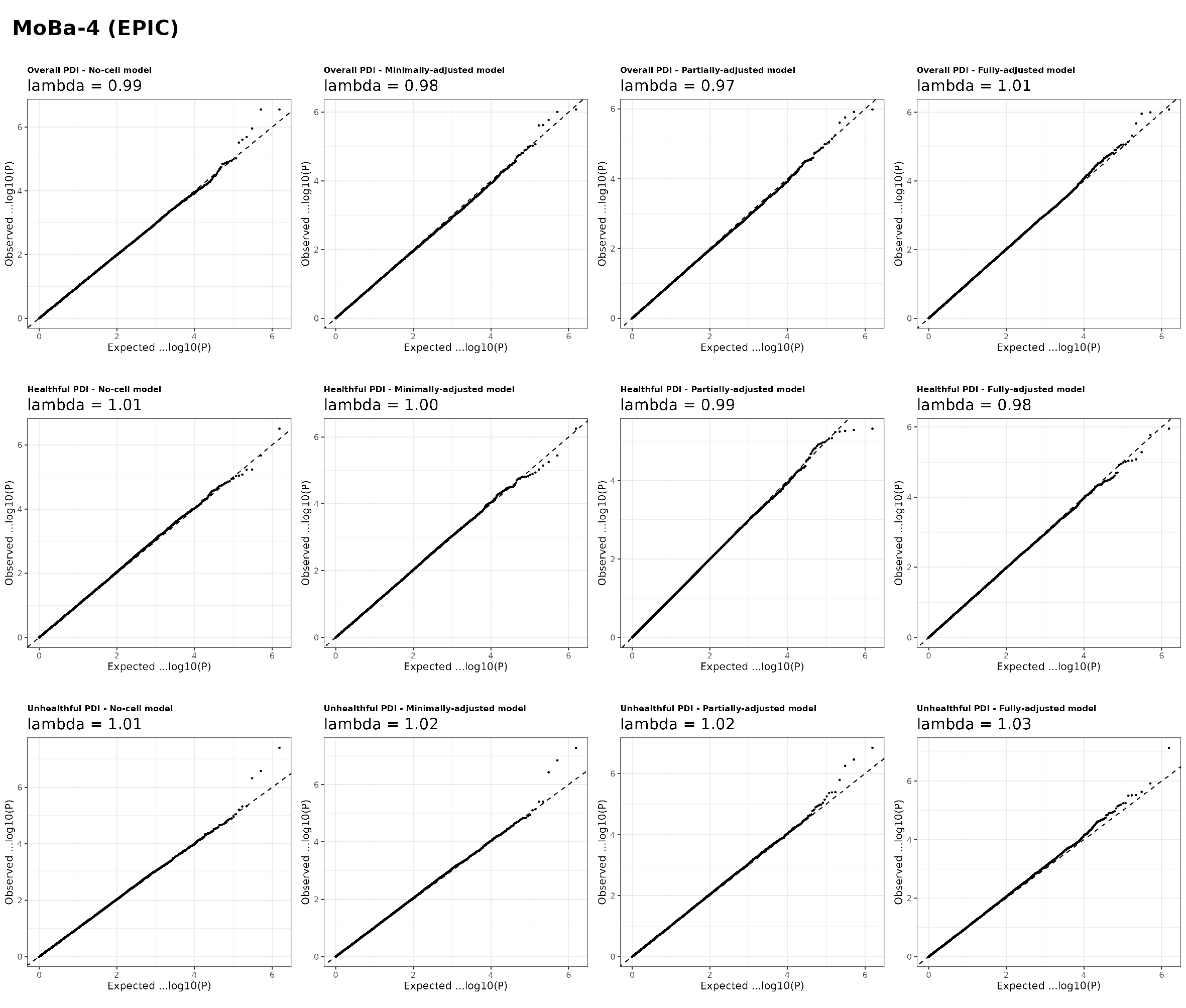

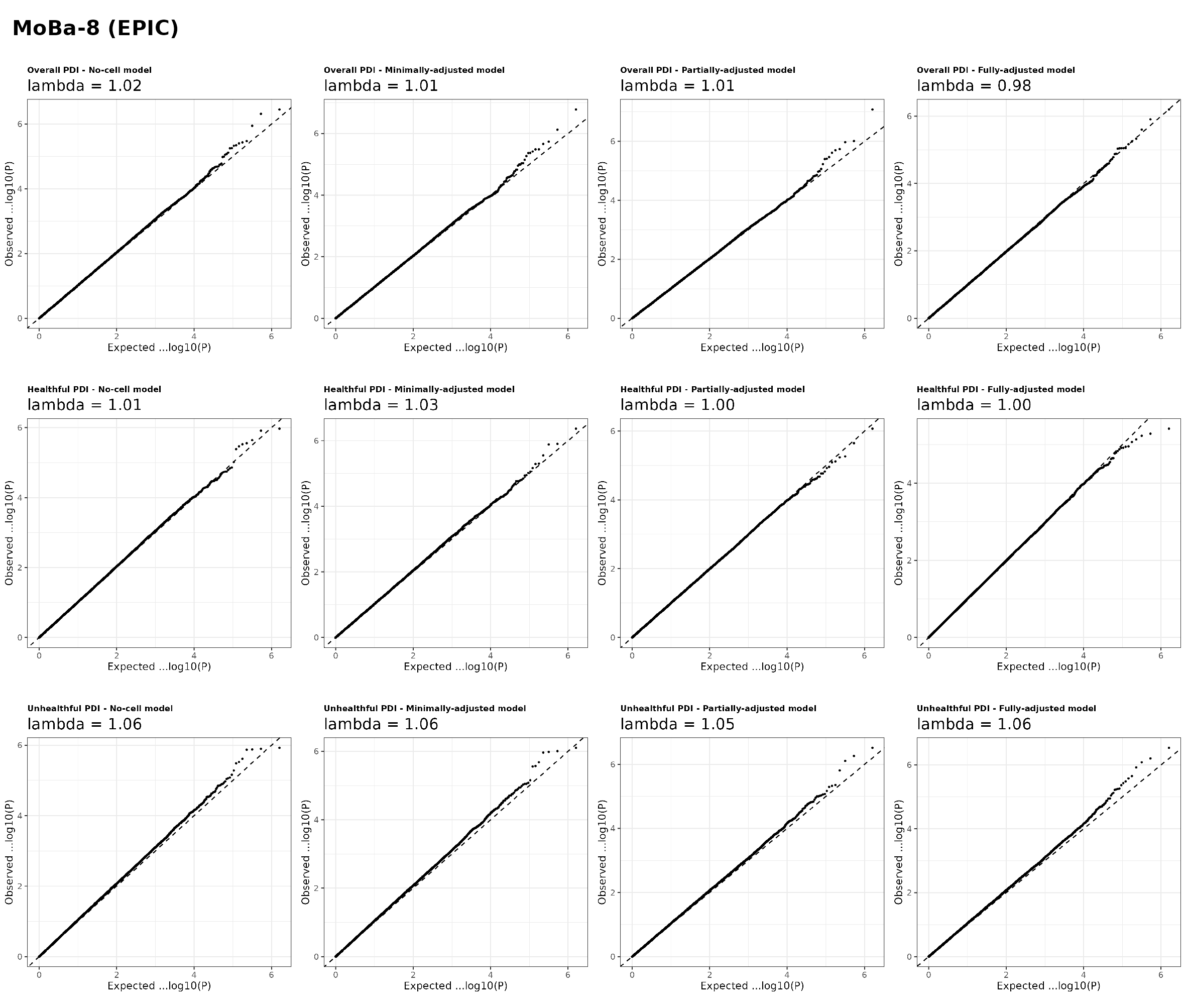

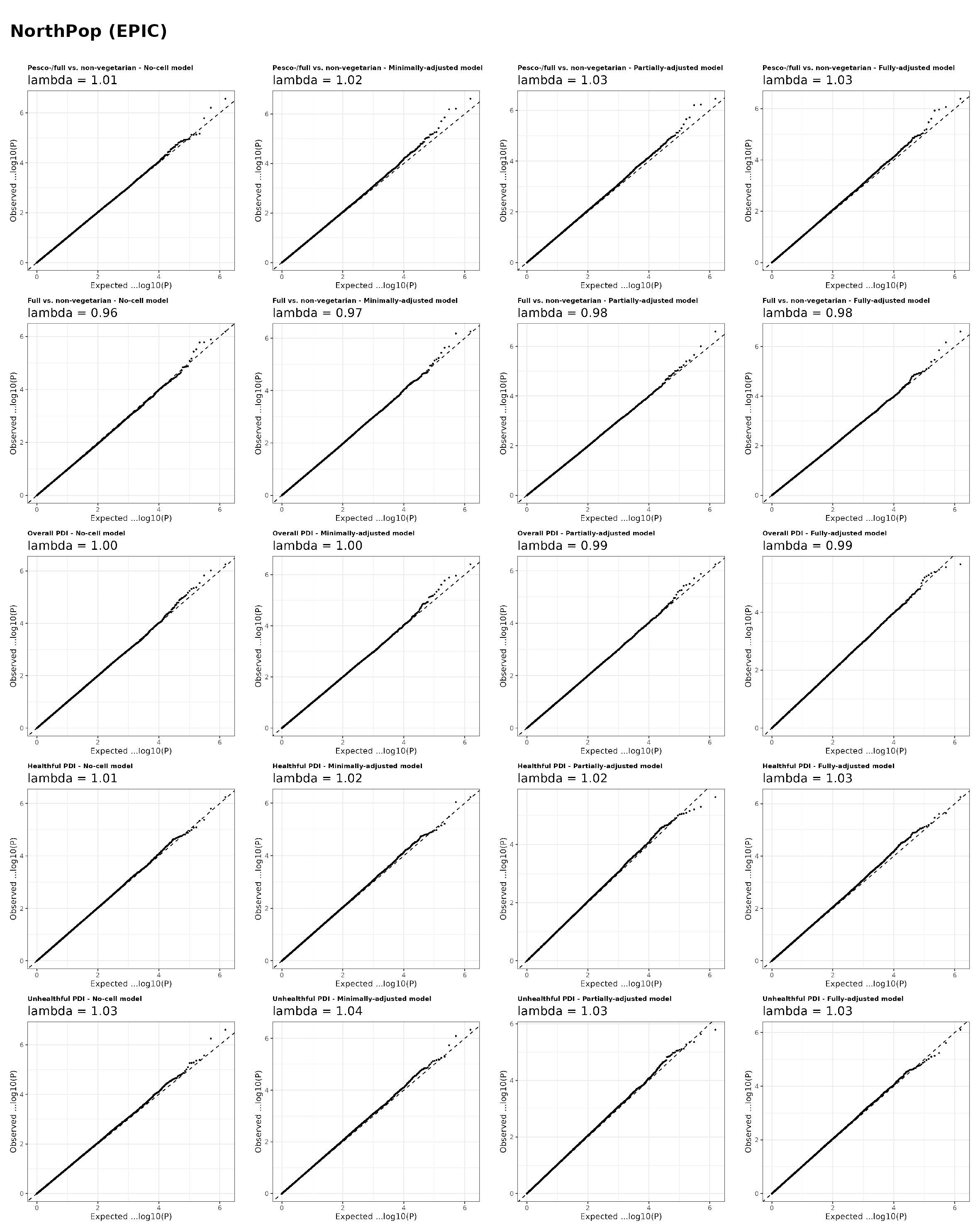

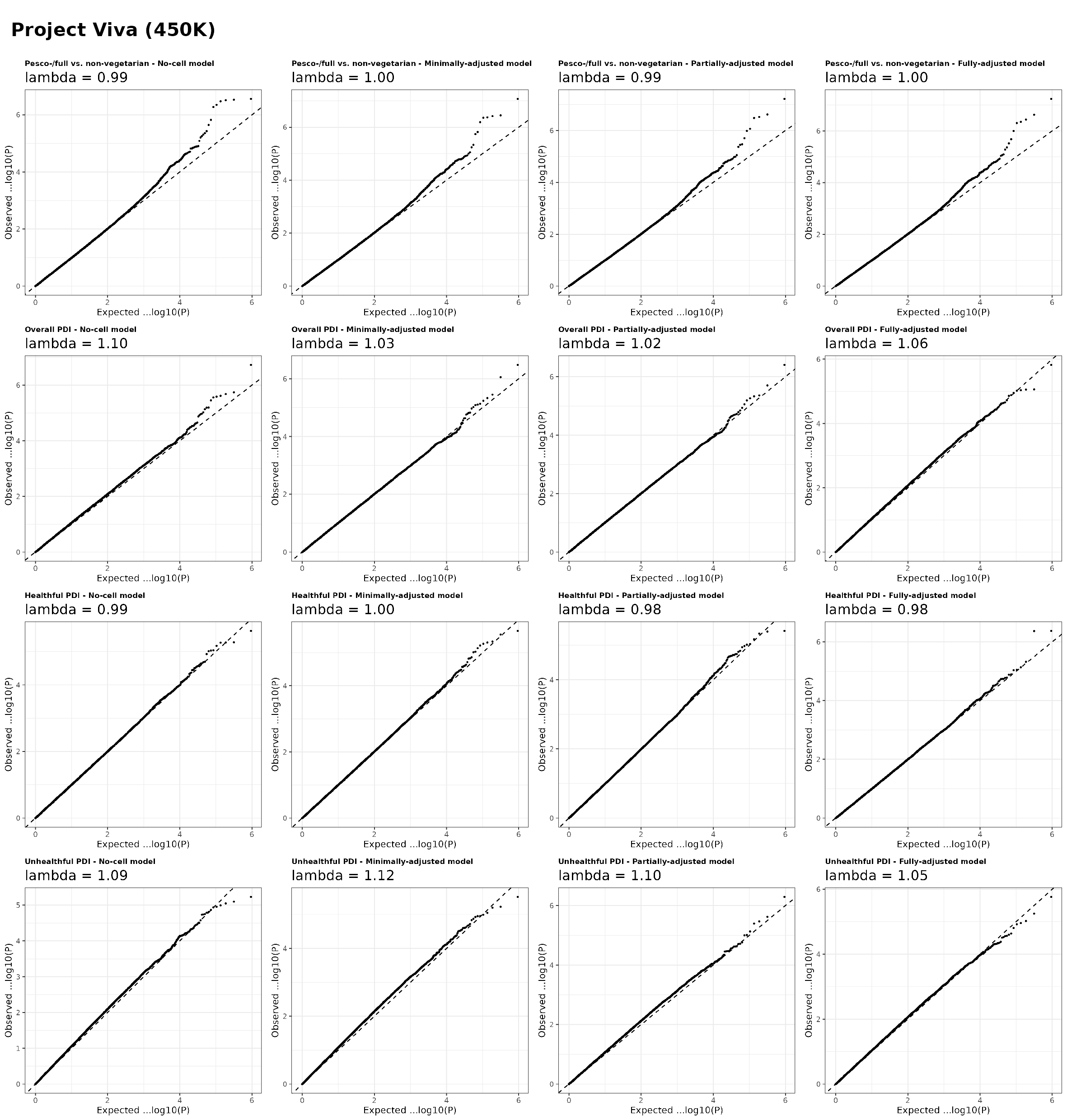

**Supplementary Figure 2. Quantile-quantile plots and lambdas for EWAS results by exposure and model in the meta-analysis and each cohort.**

For each study, **from top to bottom:** pesco-/full vs. non-vegetarian, full vs. non-vegetarian, overall plant-based diet index (PDI), healthful plant-based diet index (hPDI), unhealthful plant-based diet index (uPDI); **from left to right:** no-cell model, minimally adjusted model, partially adjusted model, fully adjusted model. INMA, MoBa-1, MoBa-2, MoBa-4, and MoBa-8 only contributed to analyses of the 3 PDIs. For each single plot, **x-axis:** expected -log_10_(*P*); **y-axis:** observed -log_10_(*P*).

**No-cell model:** Adjusted for offspring sex and batch (as surrogate variables) only. **Minimally adjusted model:** No-cell model + adjusted for blood cell types. **Partially adjusted model:** Minimally adjusted model + adjusted for maternal age, educational attainment, parity, and maternal smoking during pregnancy. **Fully adjusted model:** Partially adjusted model + adjusted for maternal BMI, total energy intake, and dietary supplementation during pregnancy.

ALSPAC, Avon Longitudinal Study of Parents and Children. INMA, INfancia y Medio Ambiente. MoBa, Norwegian Mother, Father, and Child Cohort Study. PDI, plant-based diet index. hPDI, healthful plant-based diet index. uPDI, unhealthful plant-based diet index. EWAS, epigenome-wide association study.

**For probes available on both 450K and EPIC**

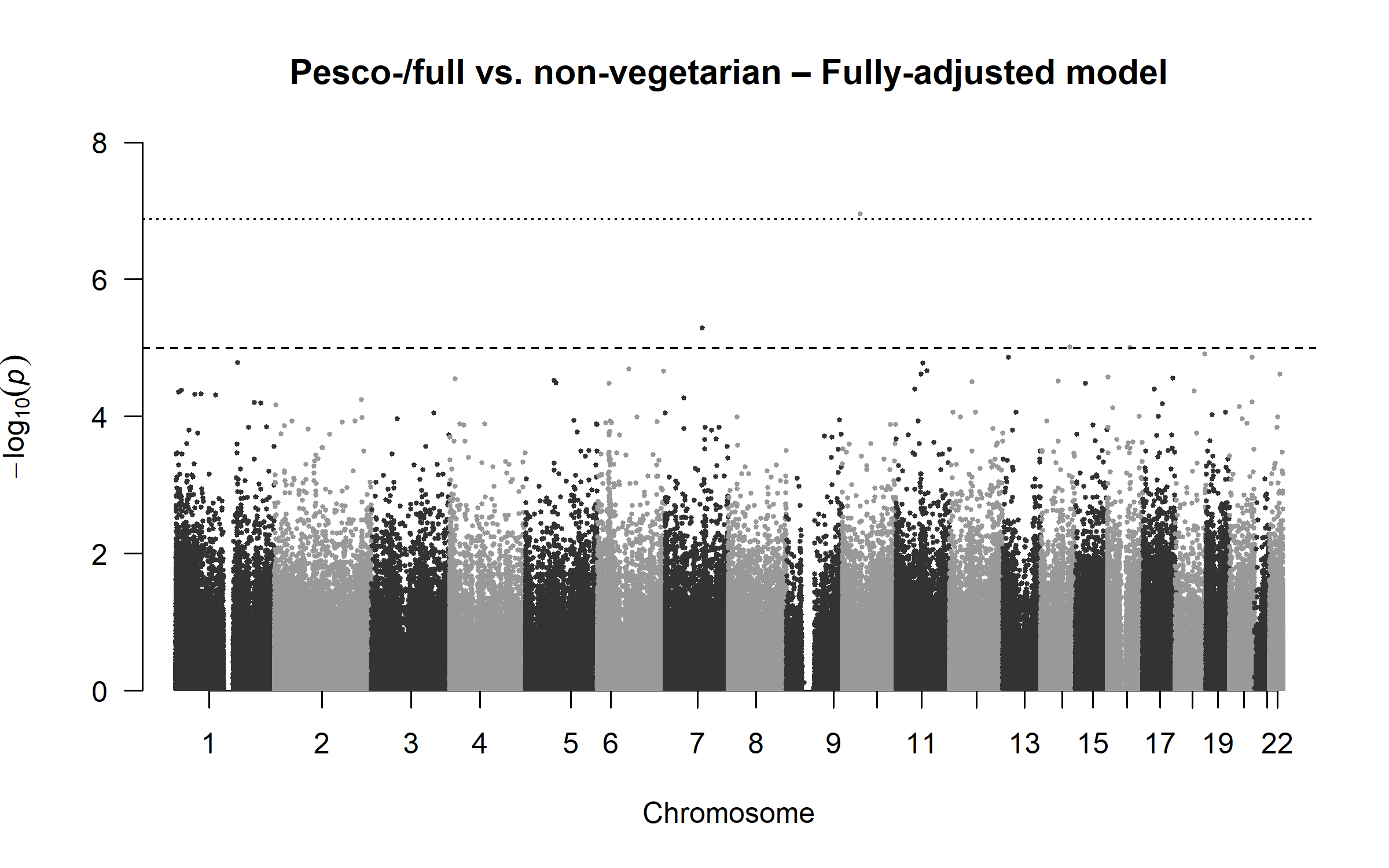

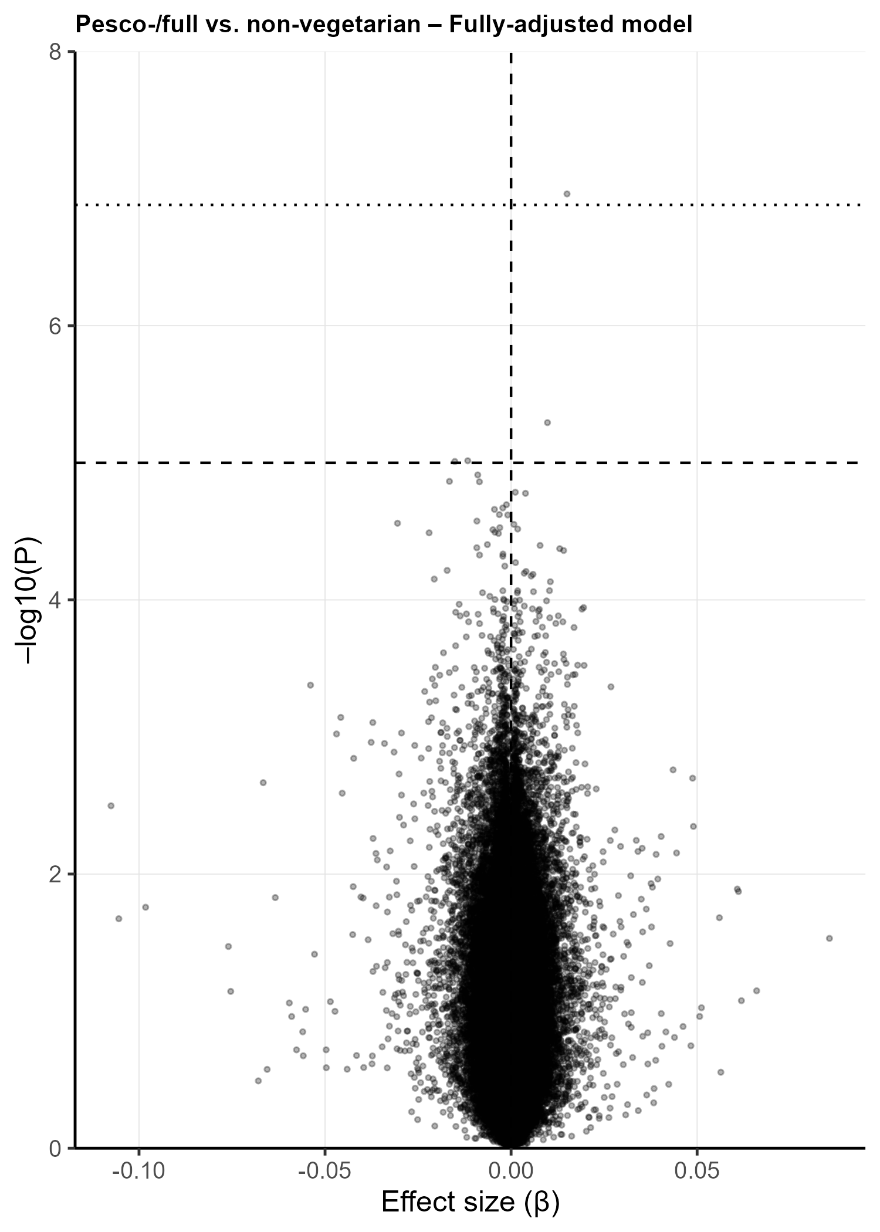

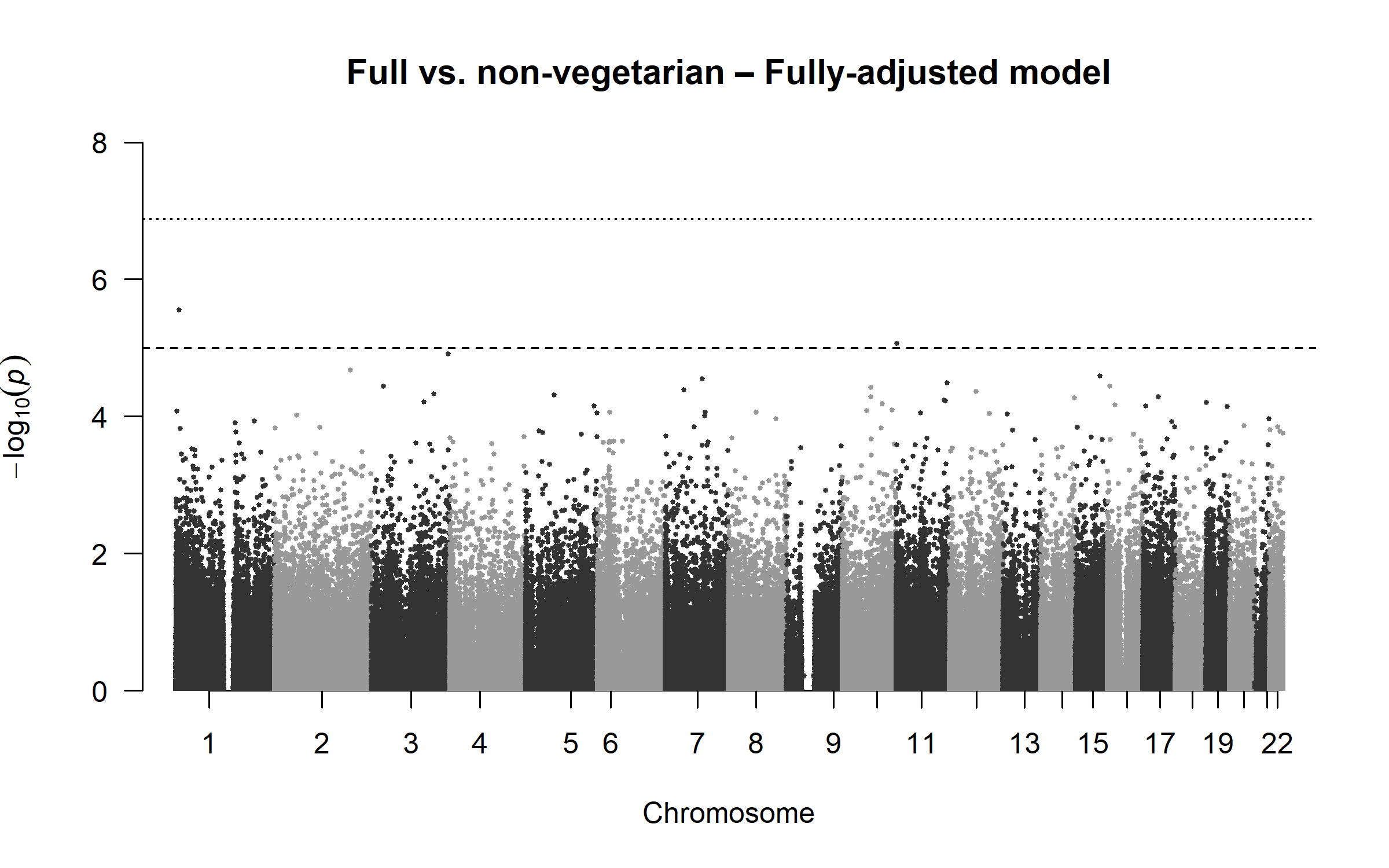

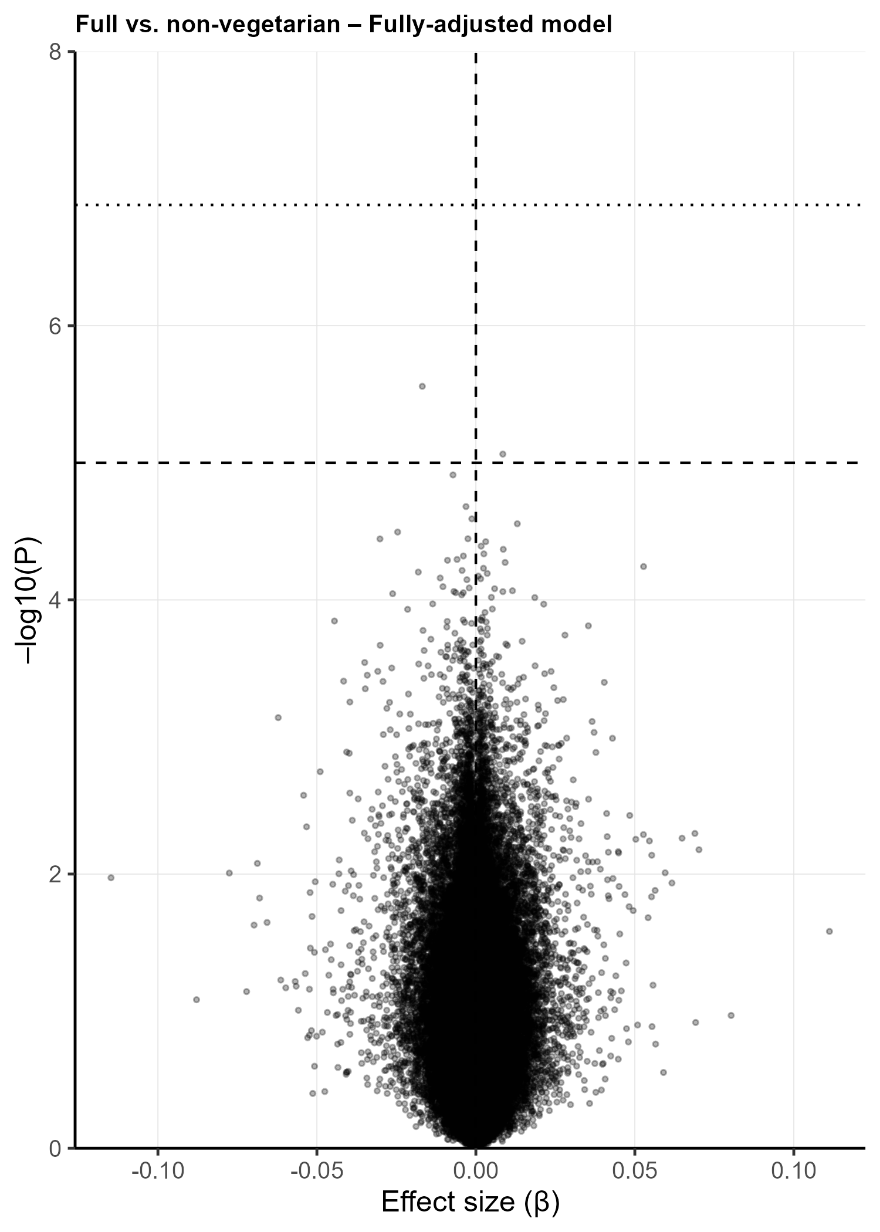

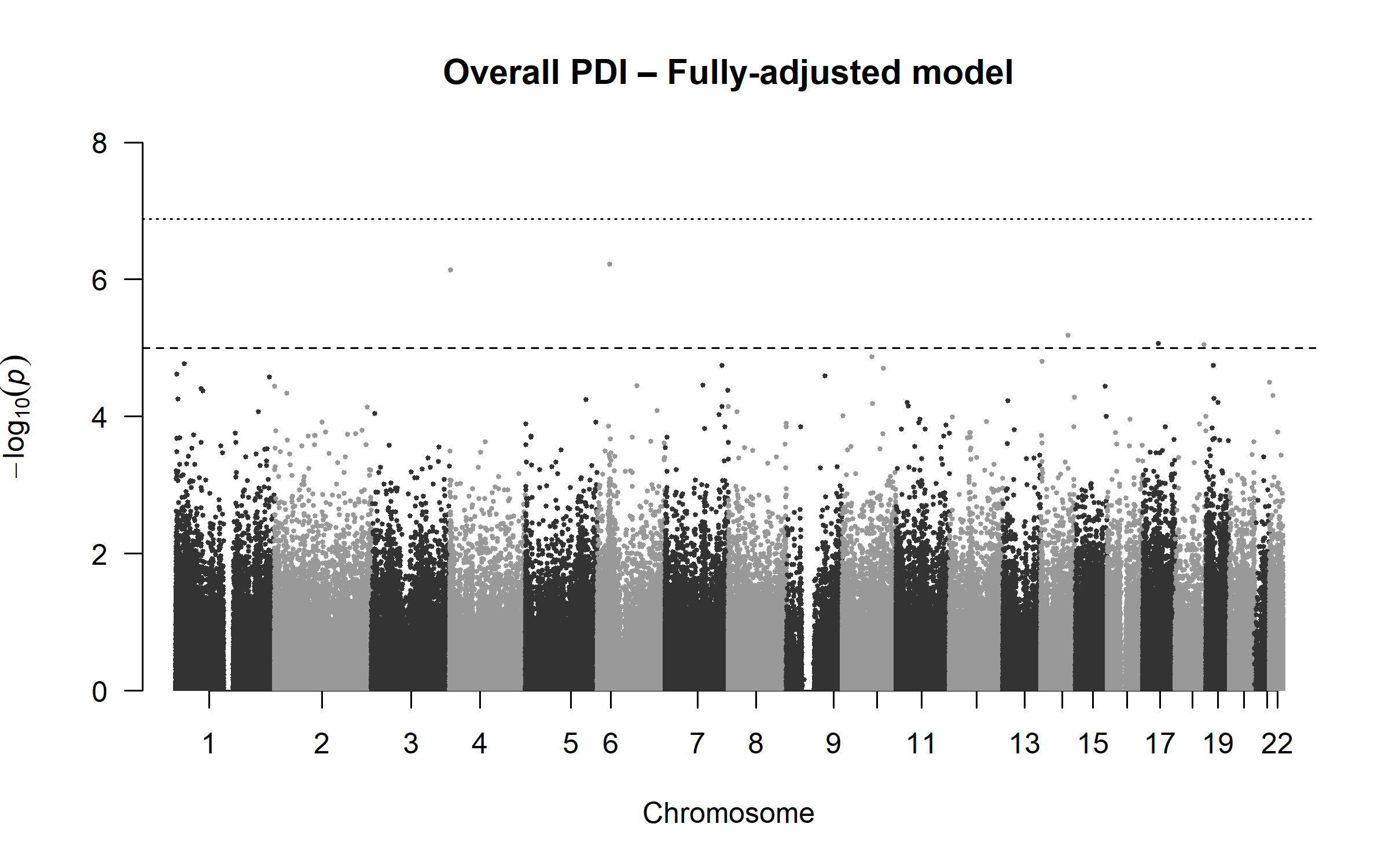

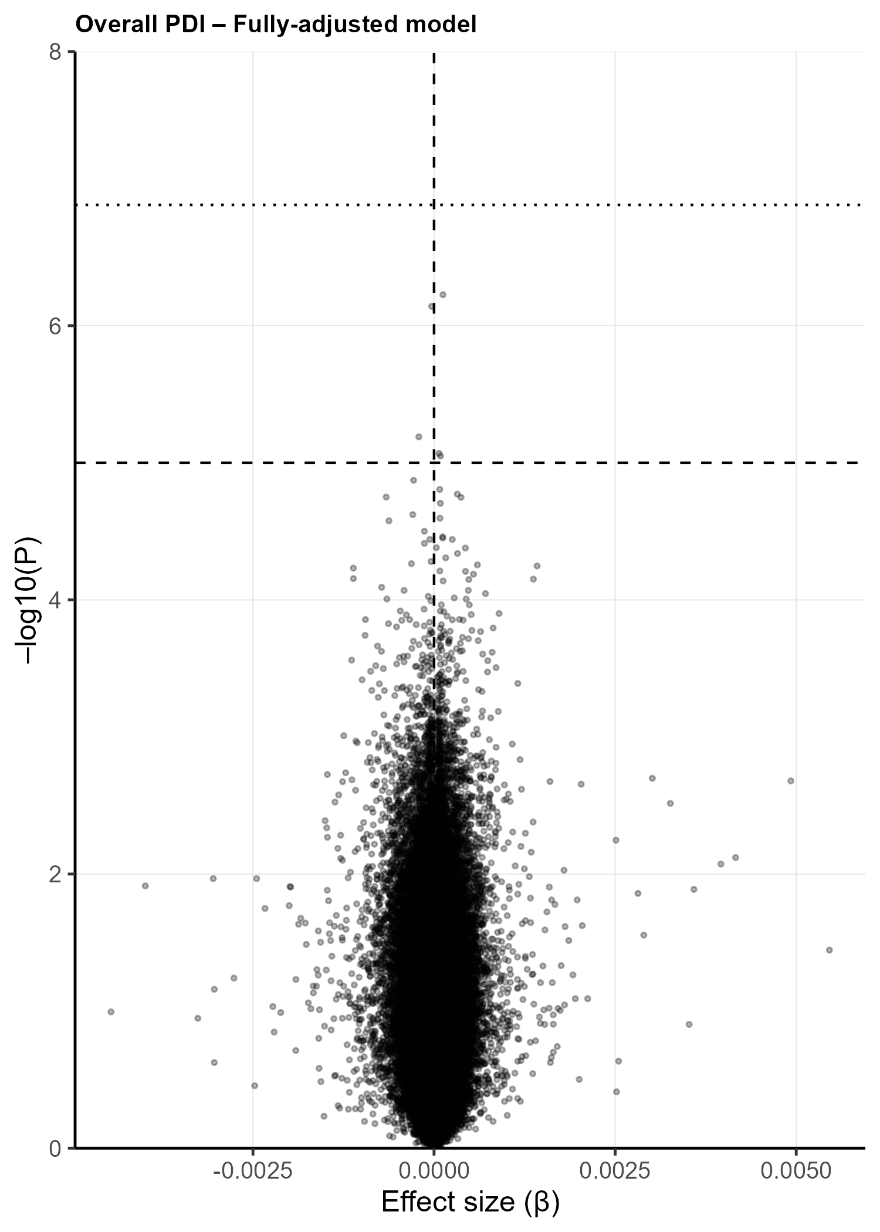

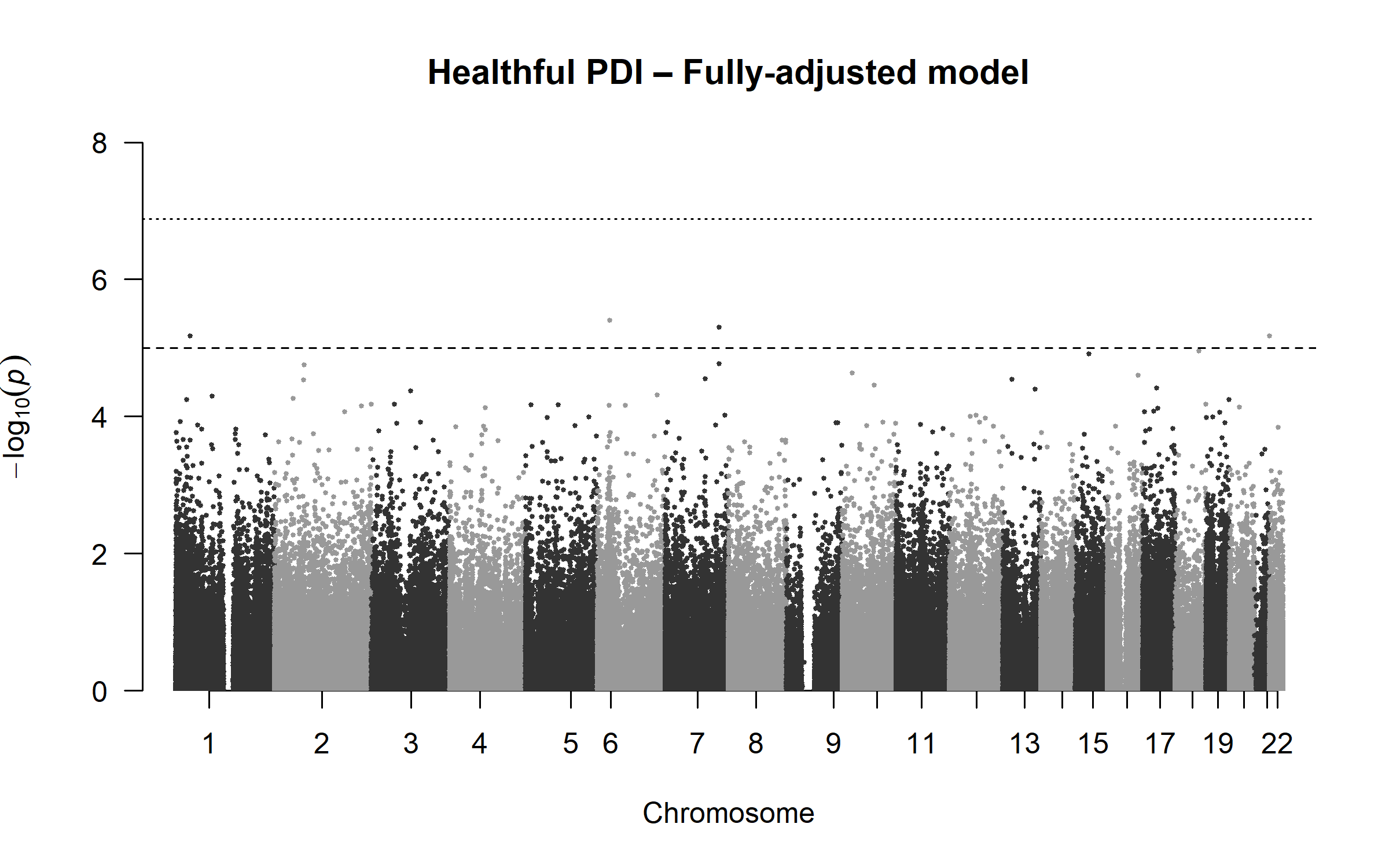

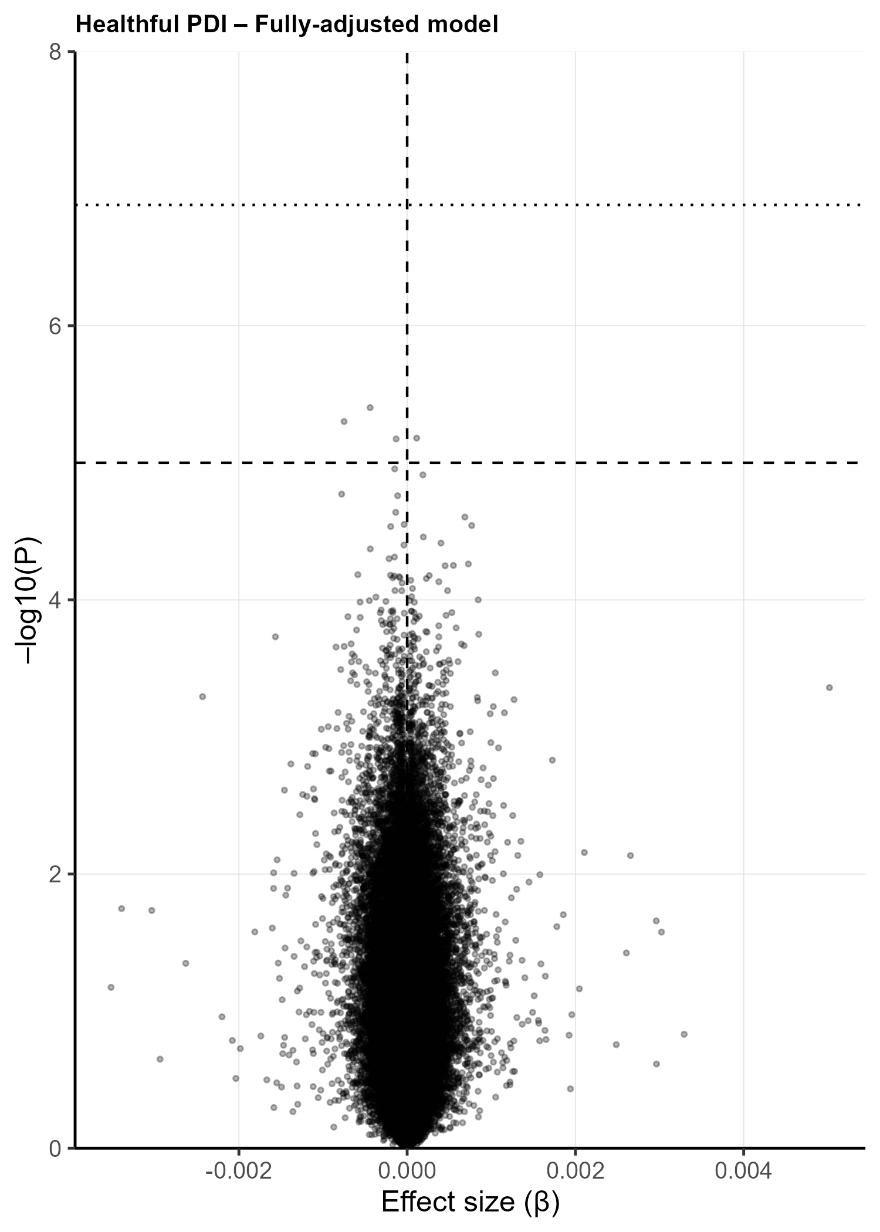

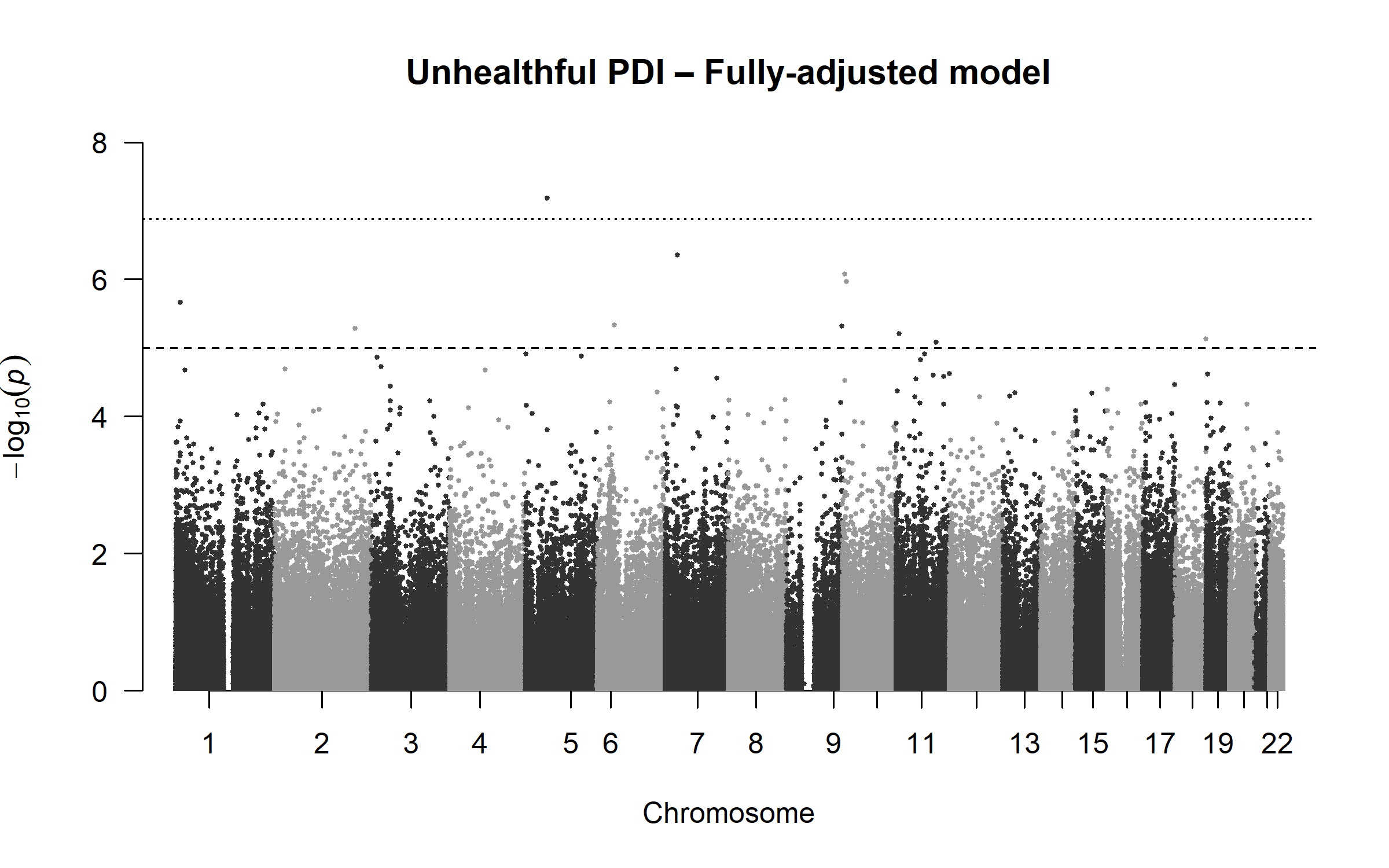

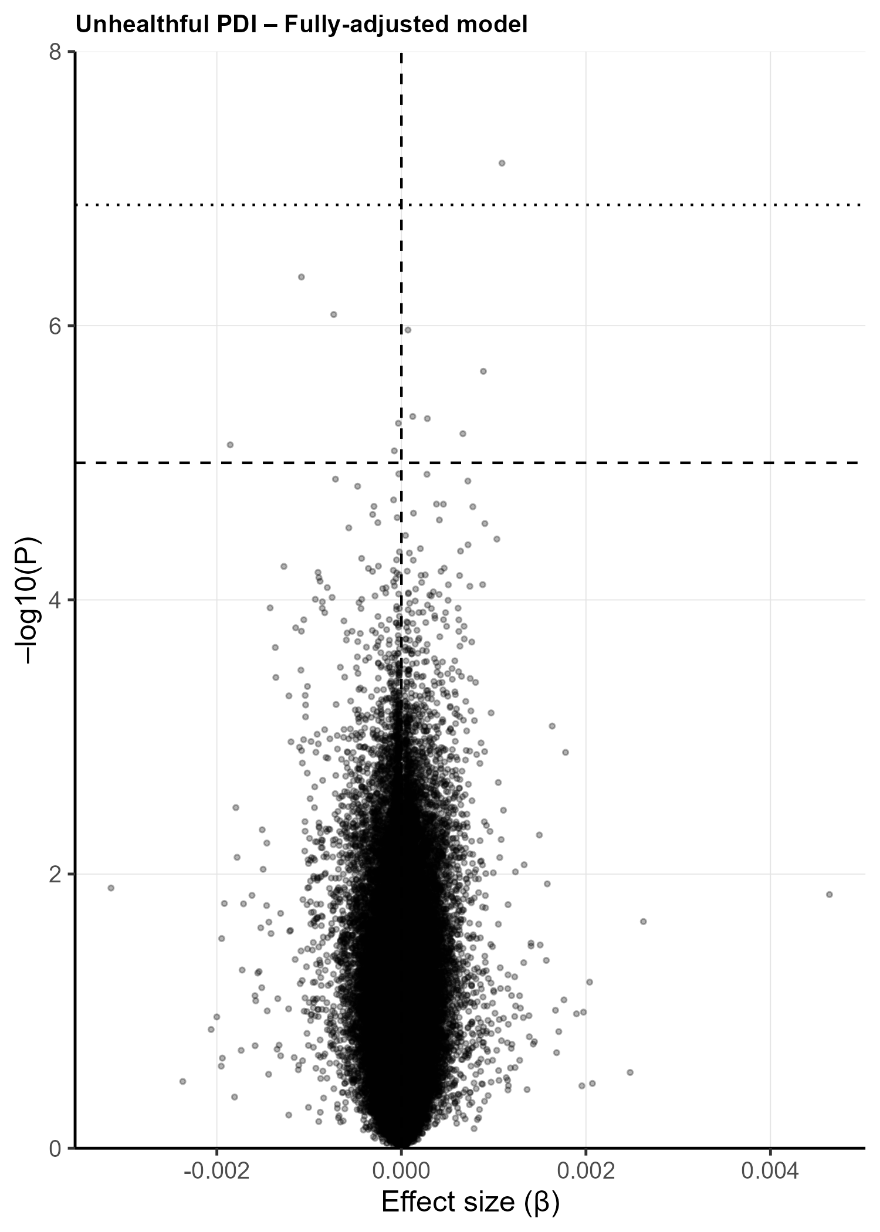

**For probes unique to EPIC**

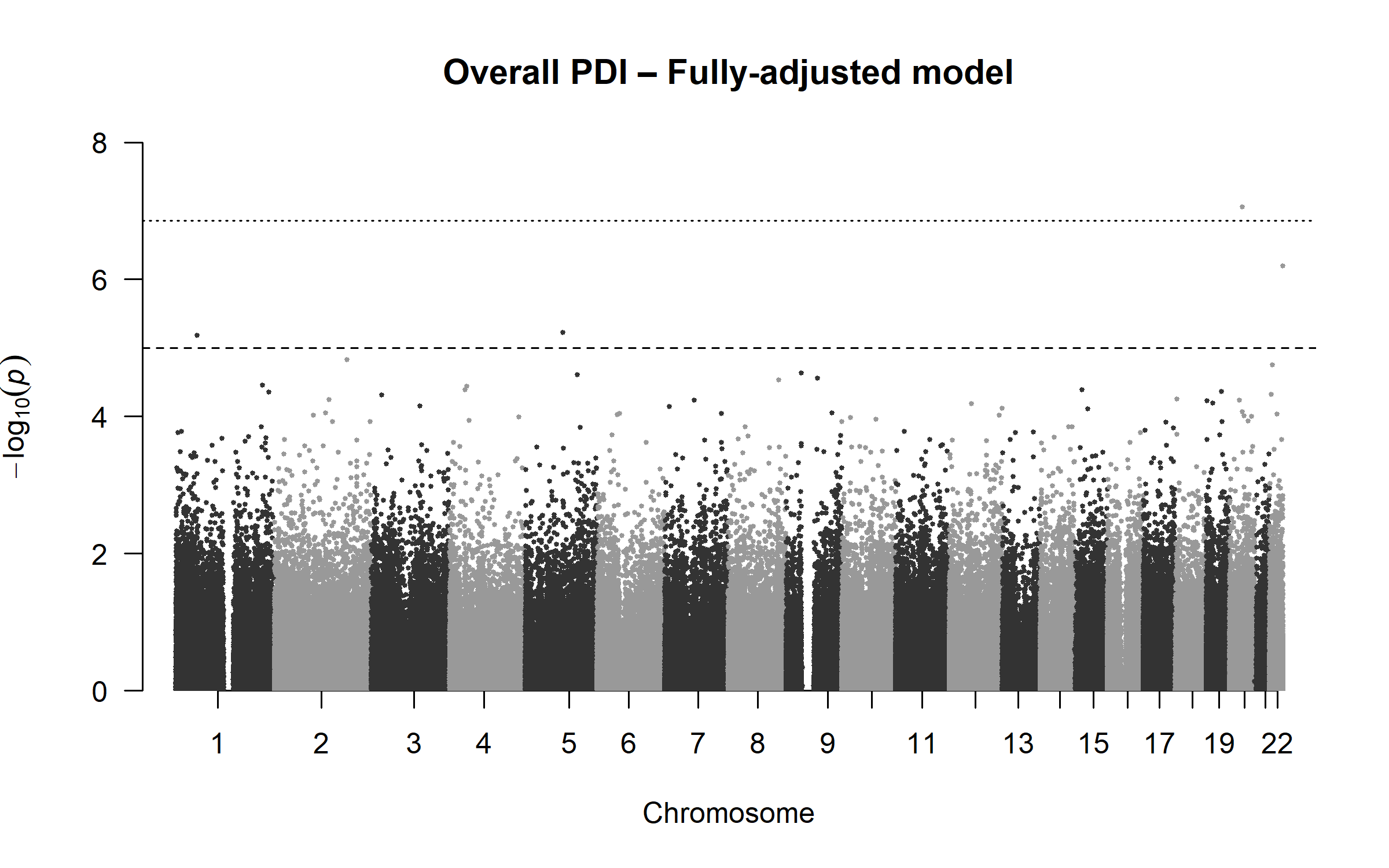

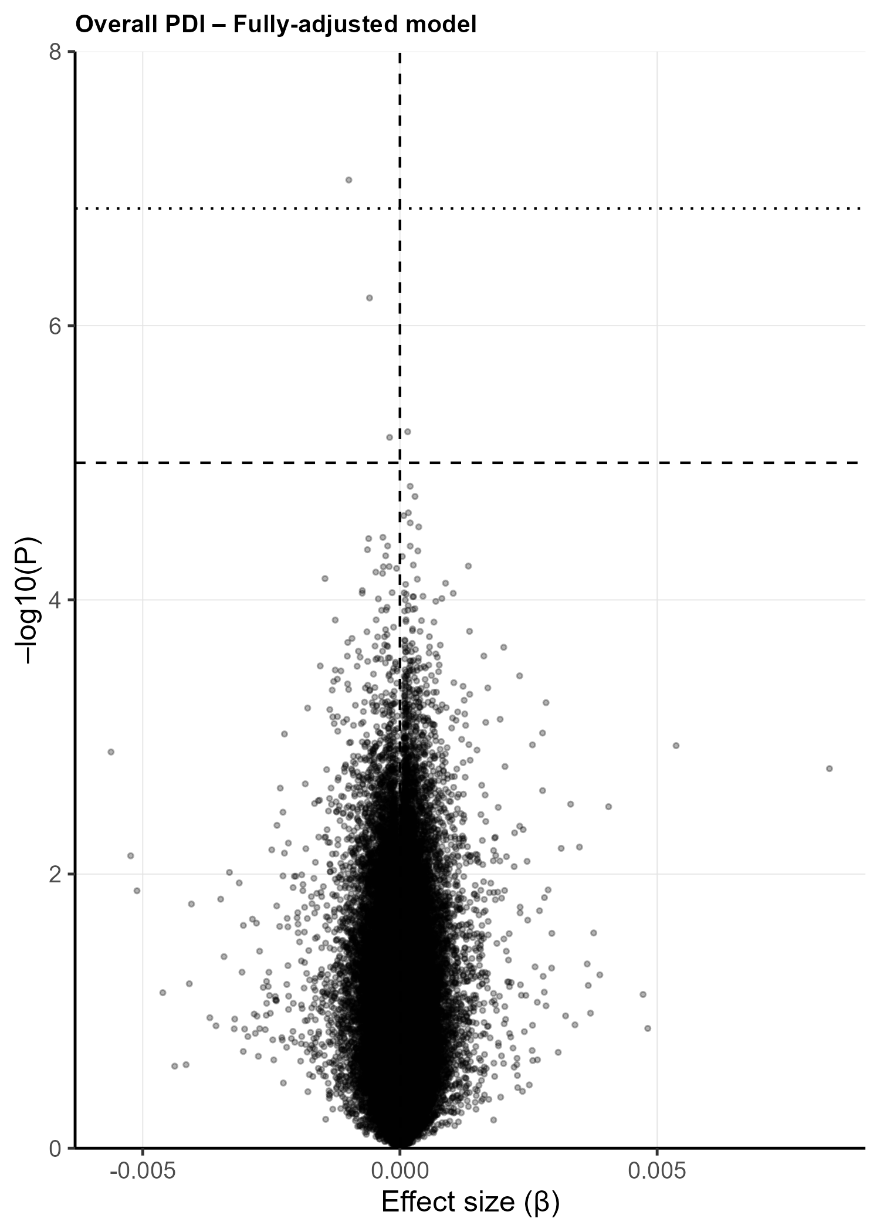

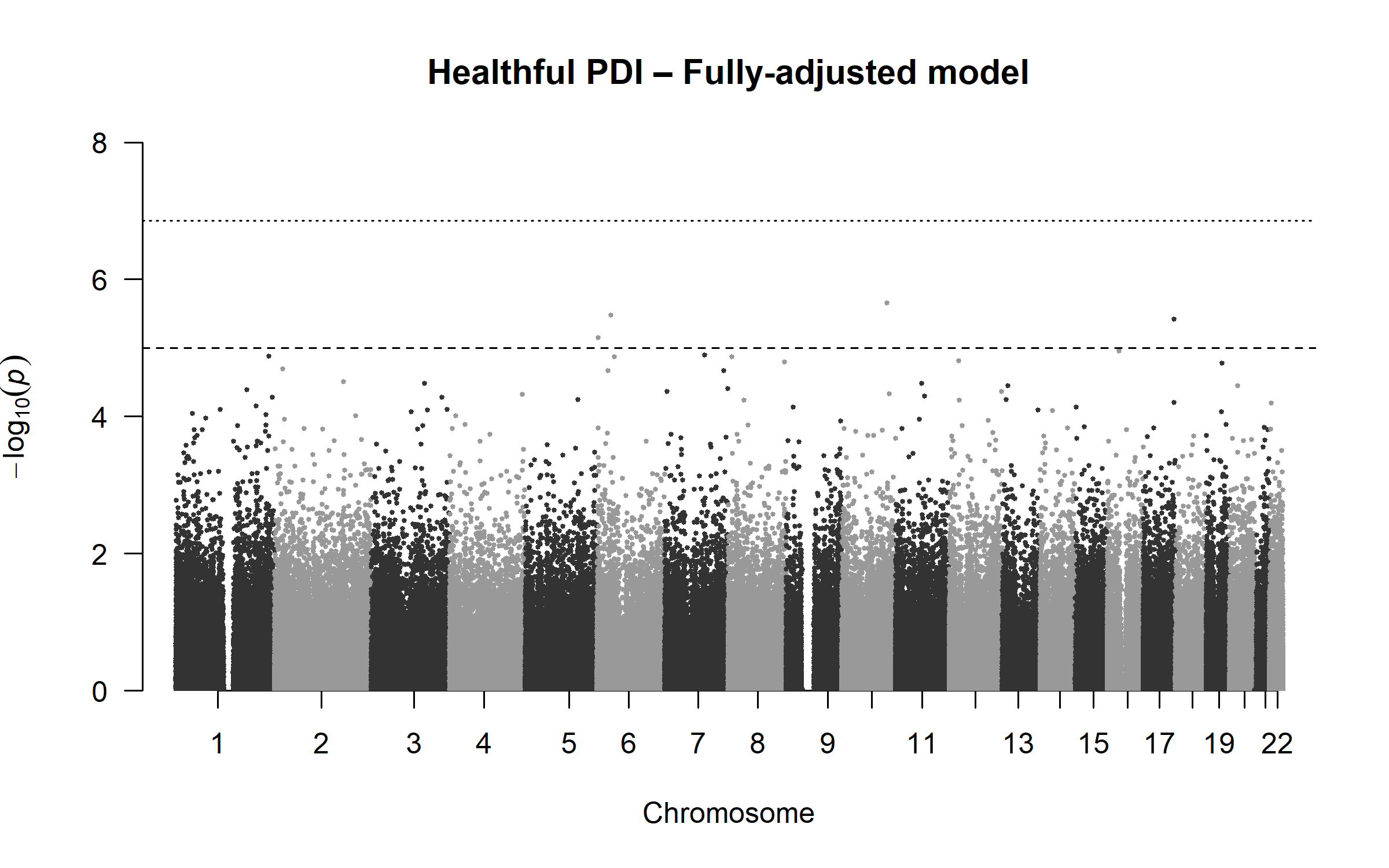

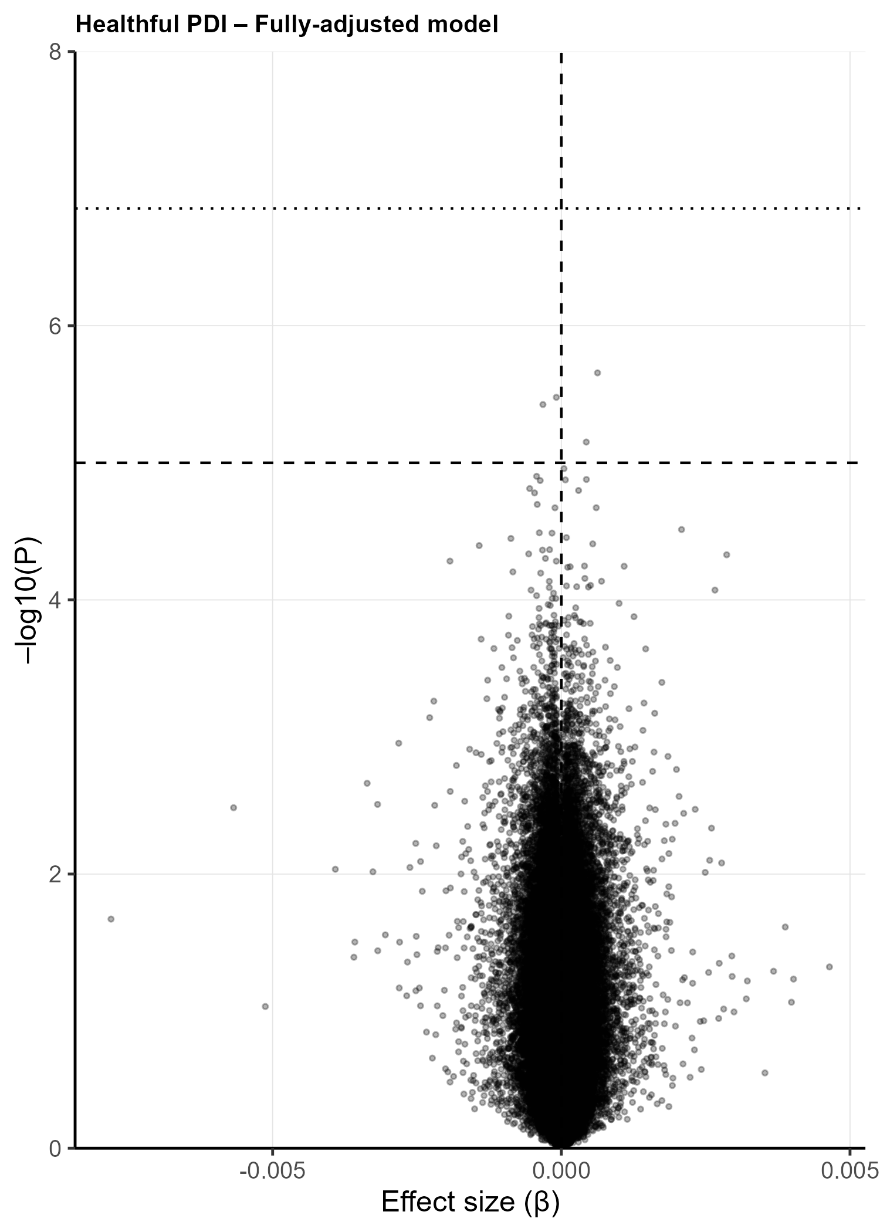

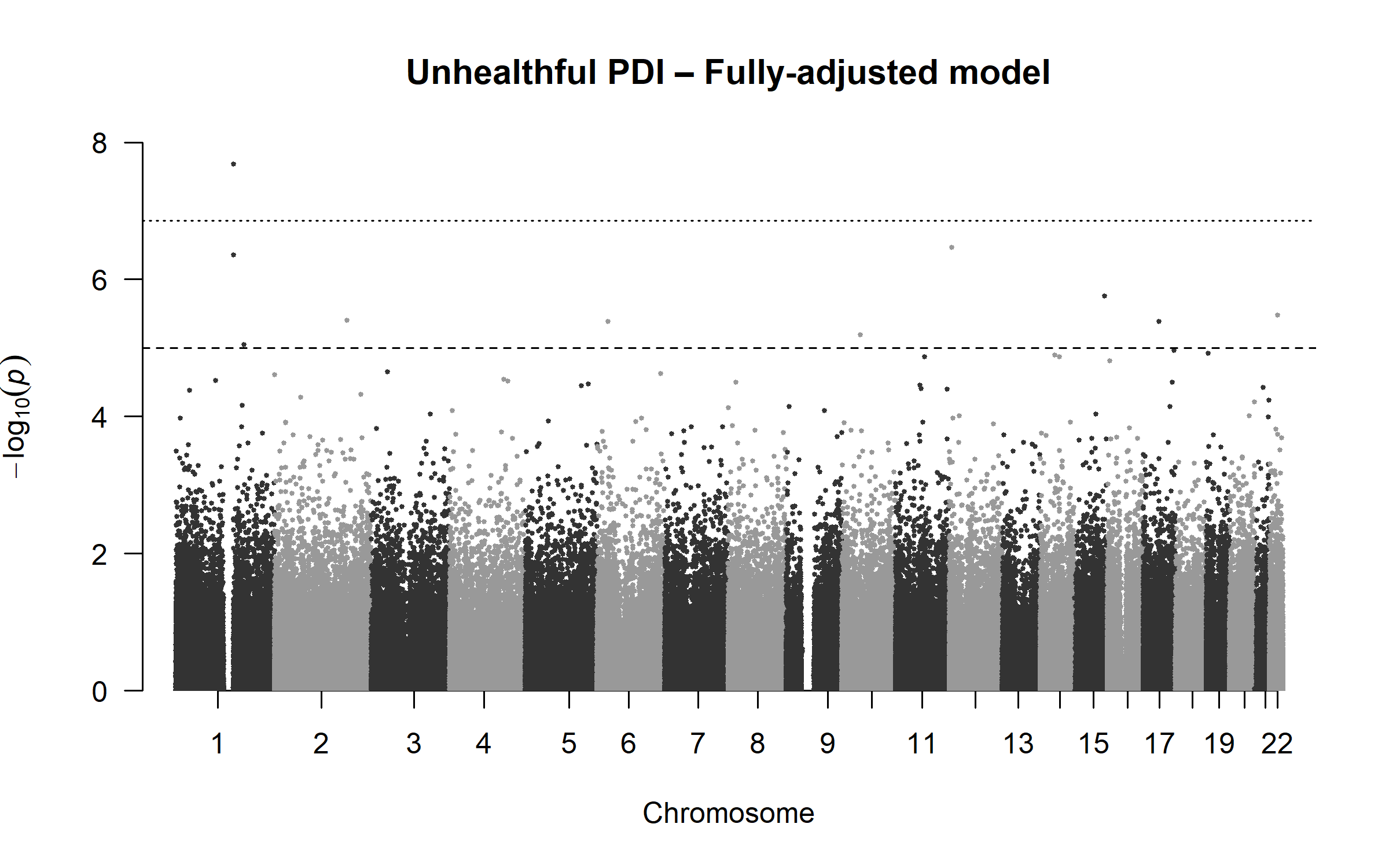

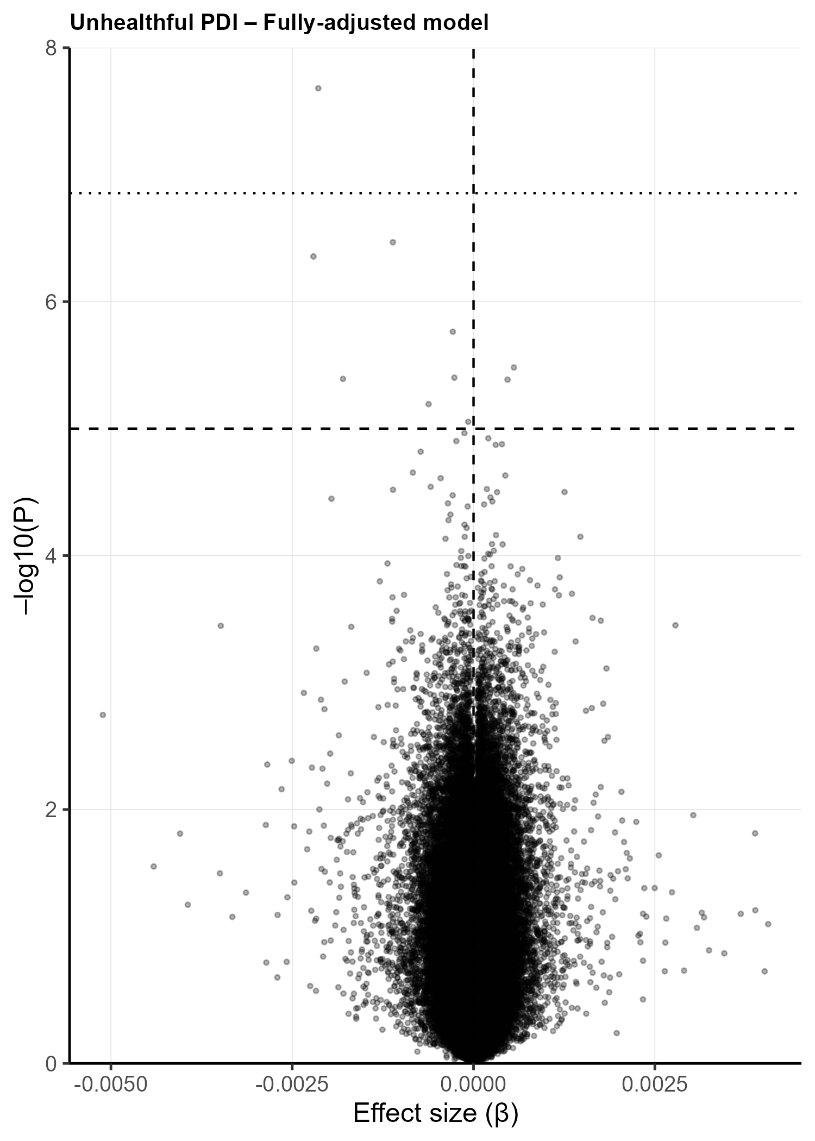

**Supplementary Figure 3. Manhattan and volcano plots for EWAS meta-analysis results of the fully-adjusted model, separately for probes available on both 450K and EPIC arrays and probes unique to the EPIC array.**

**Fully adjusted model:** Adjusted for offspring sex, batch (as surrogate variables), blood cell types, maternal age, educational attainment, parity, maternal smoking during pregnancy, maternal BMI, total energy intake, and dietary supplementation during pregnancy.

PDI, plant-based diet index. hPDI, healthful plant-based diet index. uPDI, unhealthful plant-based diet index. EWAS, epigenome-wide association study.

**For probes available on both 450K and EPIC**

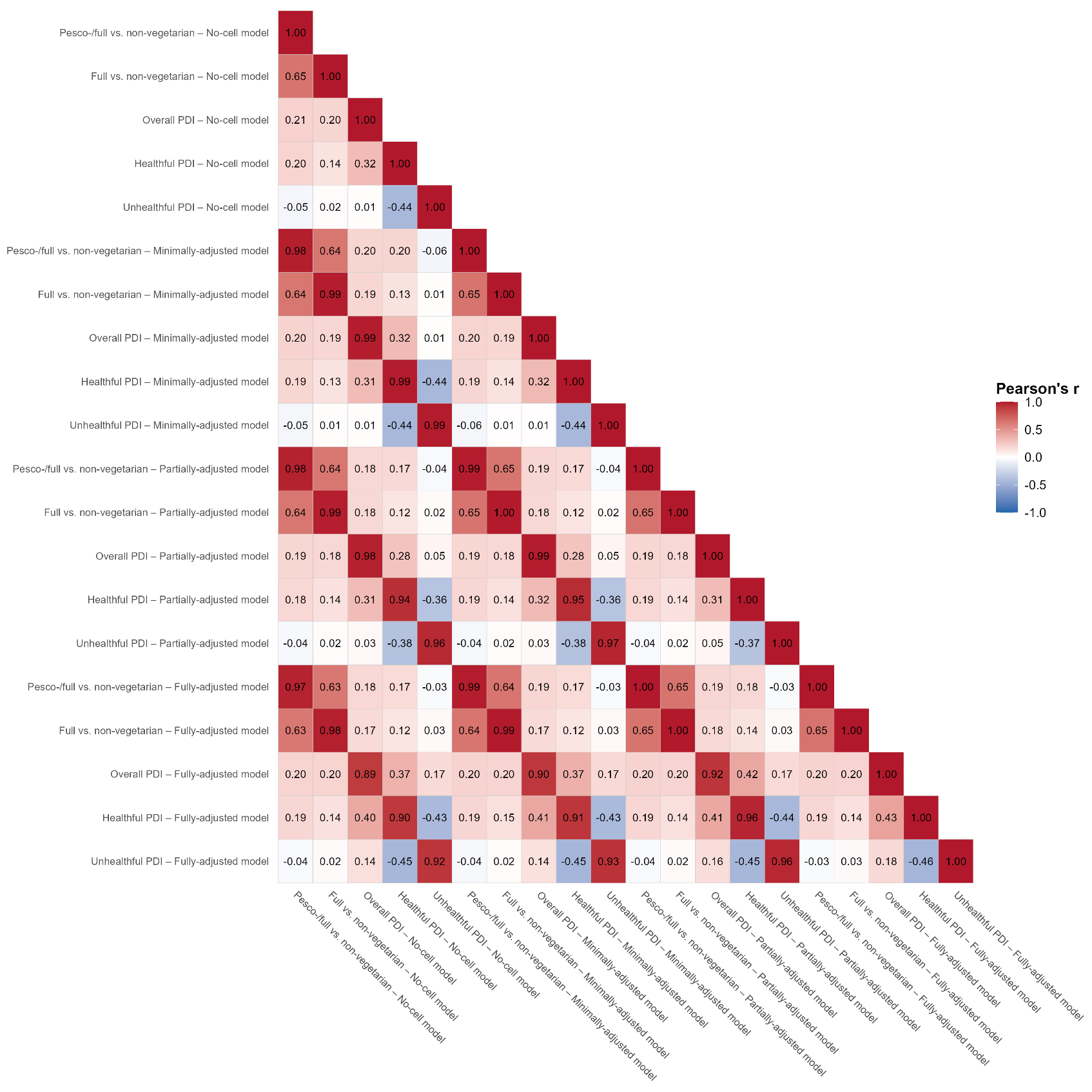

**For probes unique to EPIC**

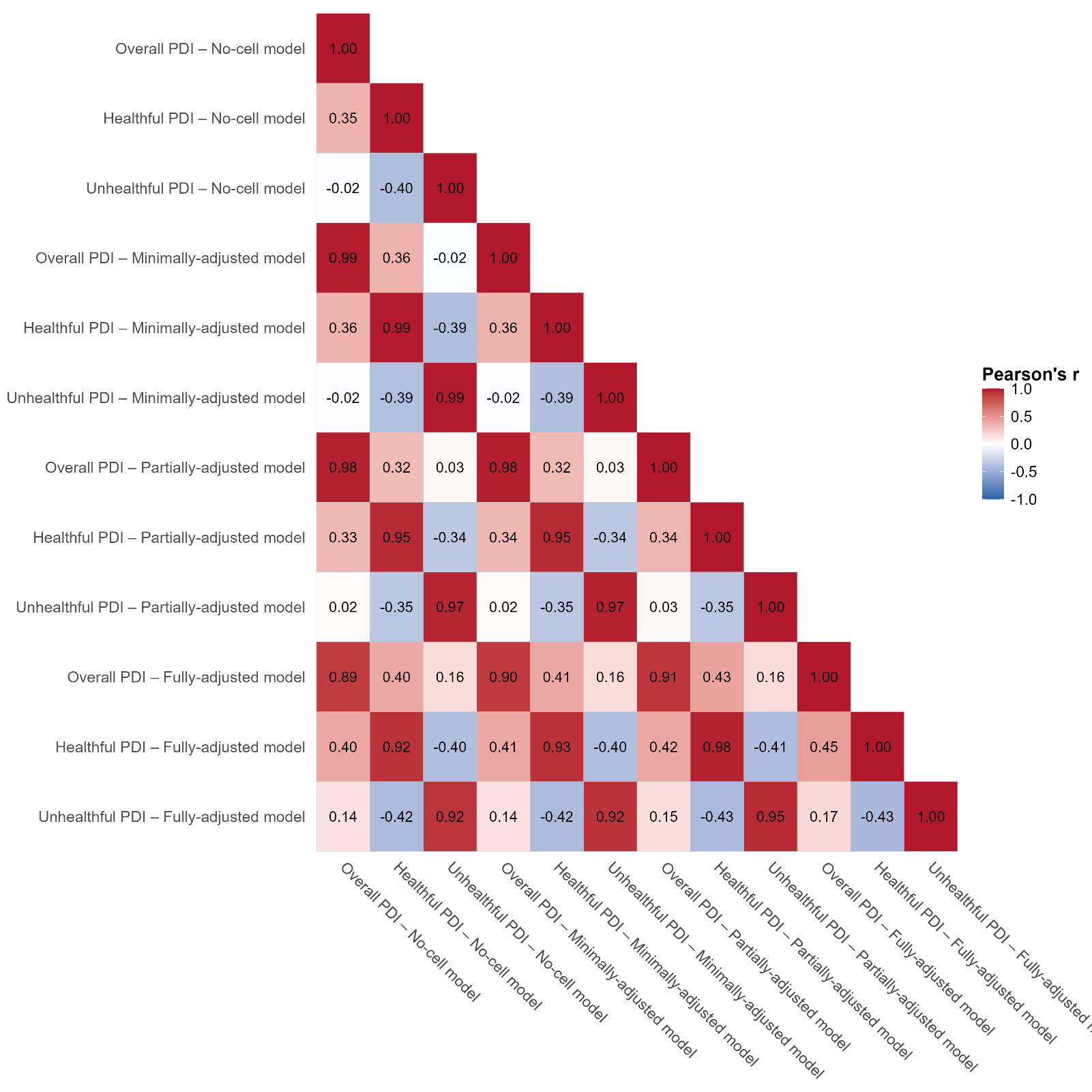

**Supplementary Figure 4. Correlation of EWAS meta-analysis results across exposures and models, separately for probes available on both 450K and EPIC arrays and probes unique to the EPIC array.**

**No-cell model:** Adjusted for offspring sex and batch (as surrogate variables) only. **Minimally adjusted model:** No-cell model + adjusted for blood cell types. **Partially adjusted model:** Minimally adjusted model + adjusted for maternal age, educational attainment, parity, and maternal smoking during pregnancy. **Fully adjusted model:** Partially adjusted model + adjusted for maternal BMI, total energy intake, and dietary supplementation during pregnancy.

PDI, plant-based diet index. hPDI, healthful plant-based diet index. uPDI, unhealthful plant-based diet index. EWAS, epigenome-wide association study.

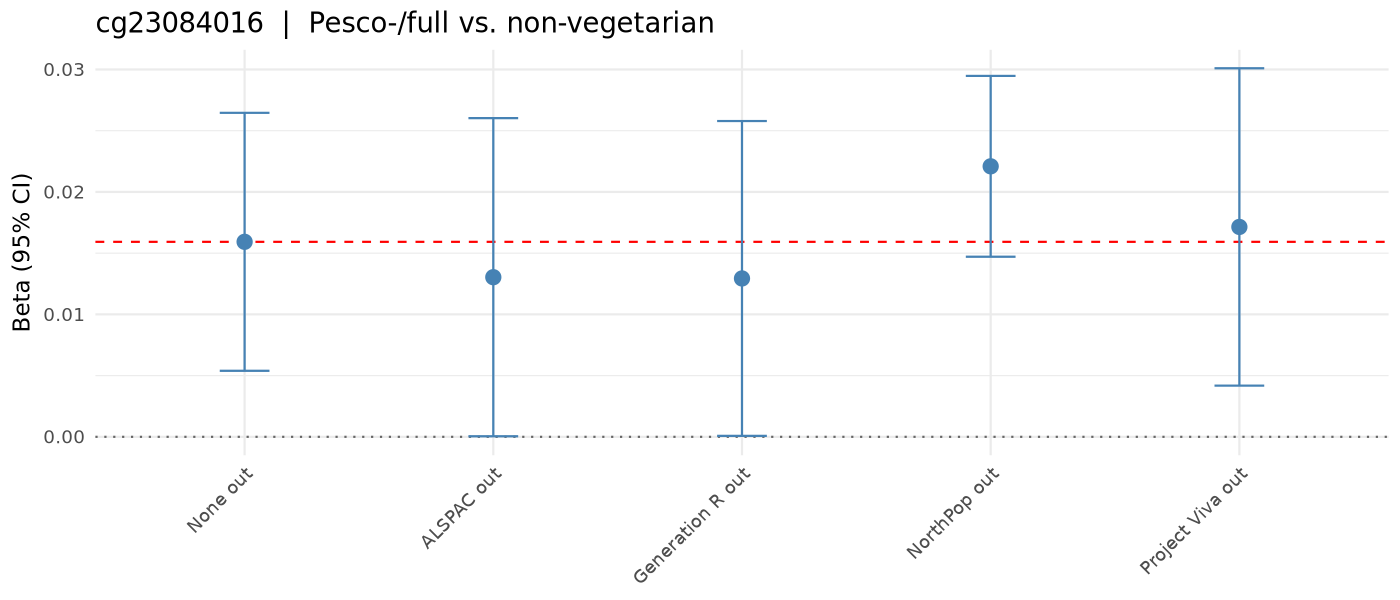

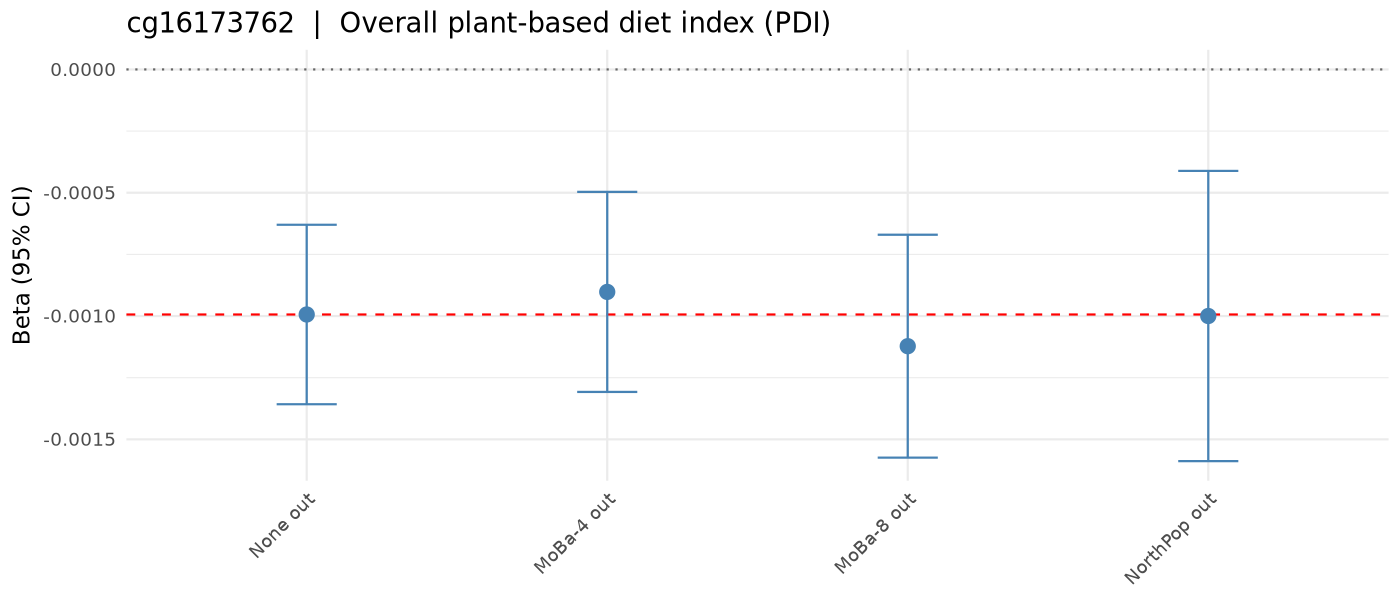

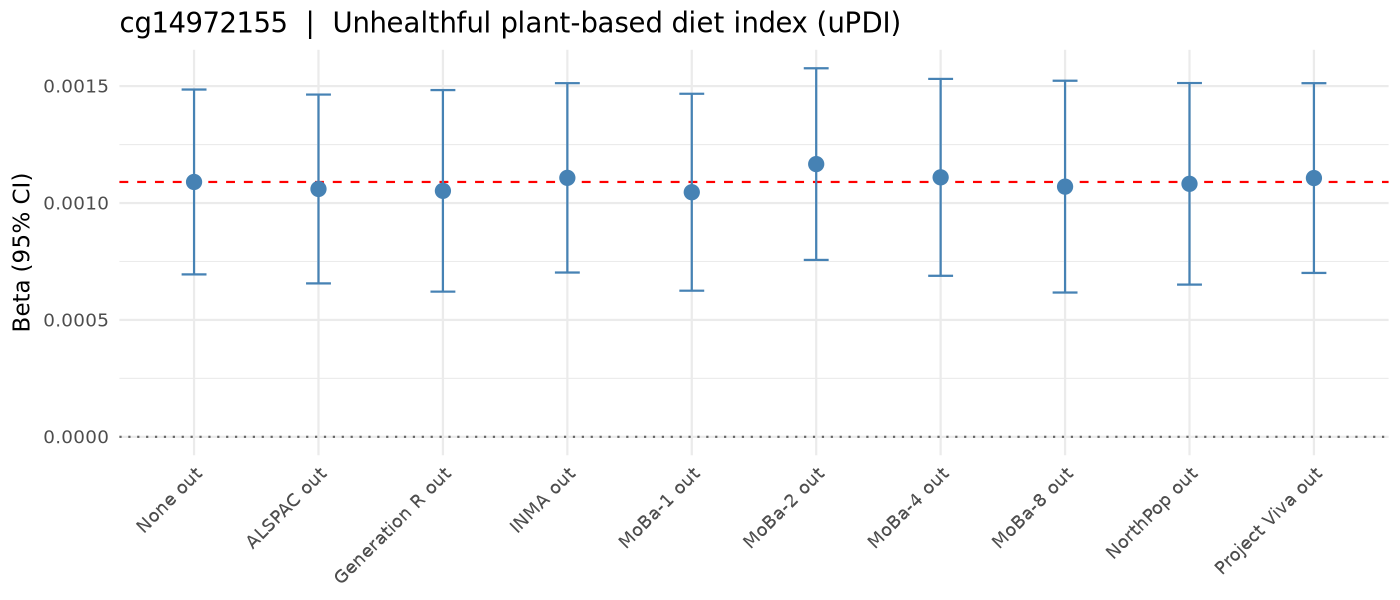

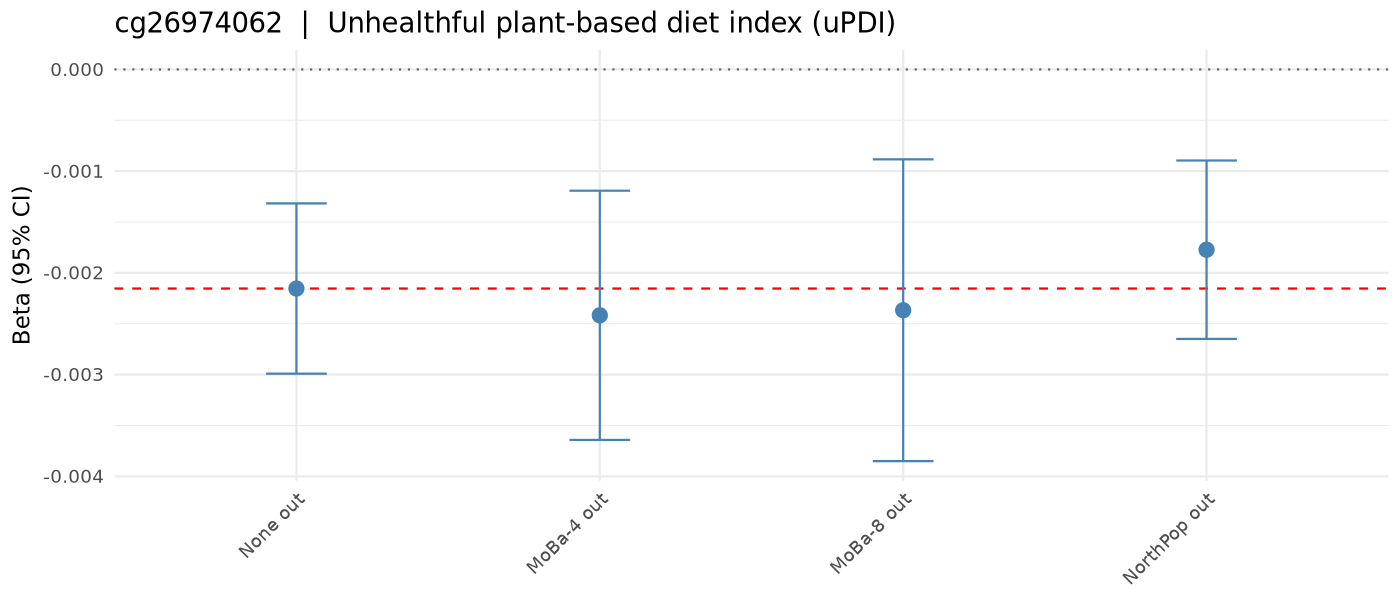

**Supplementary Figure 5. Leave-one-out analysis results for top CpGs at the 5% FDR level.**

Results across studies were combined using random-effects meta-analysis.

ALSPAC, Avon Longitudinal Study of Parents and Children. INMA, INfancia y Medio Ambiente. MoBa, Norwegian Mother, Father, and Child Cohort Study. PDI, plant-based diet index. hPDI, healthful plant-based diet index. uPDI, unhealthful plant-based diet index. CI, confidence interval. CpG, cytosine-phosphate-guanine. FDR, false discovery rate.

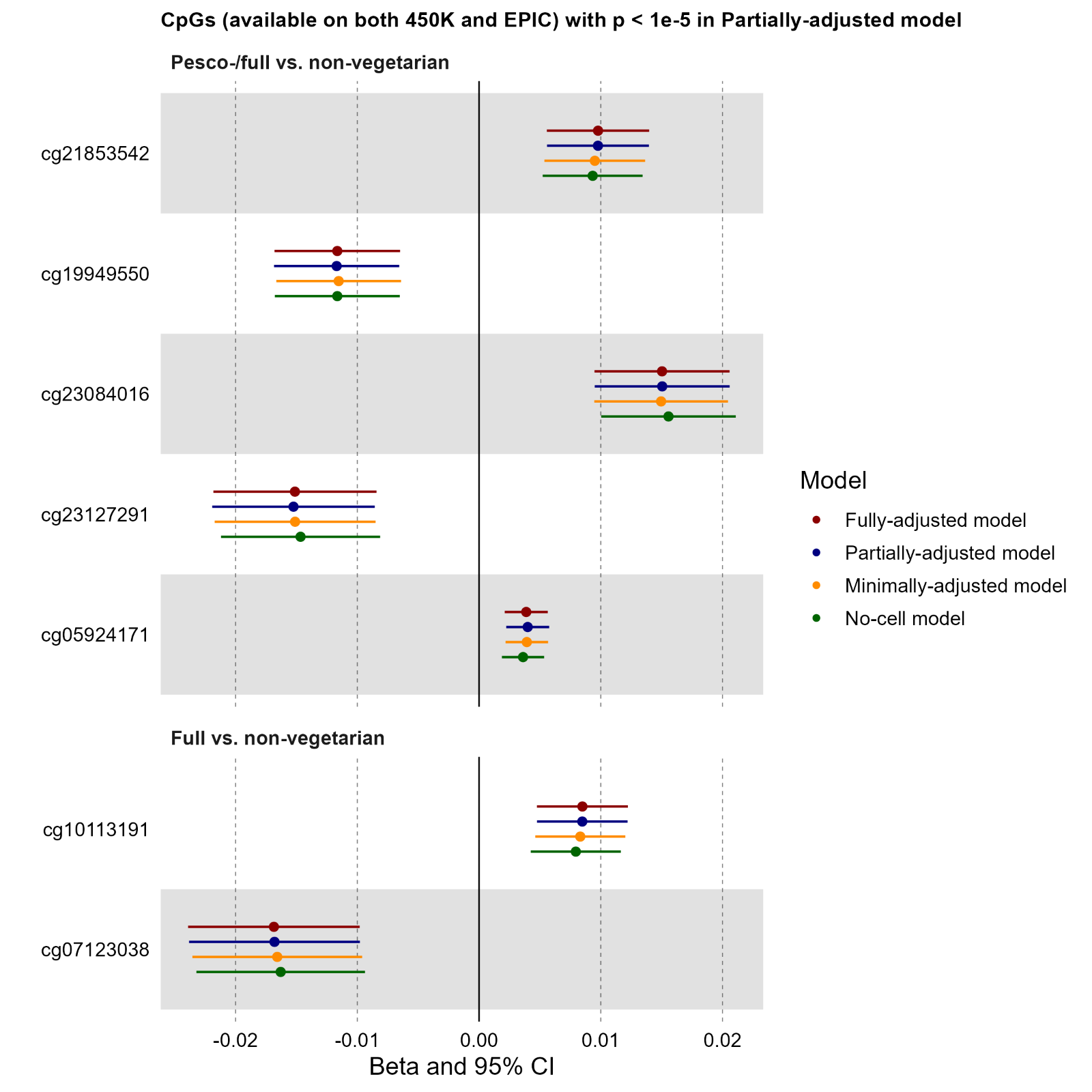

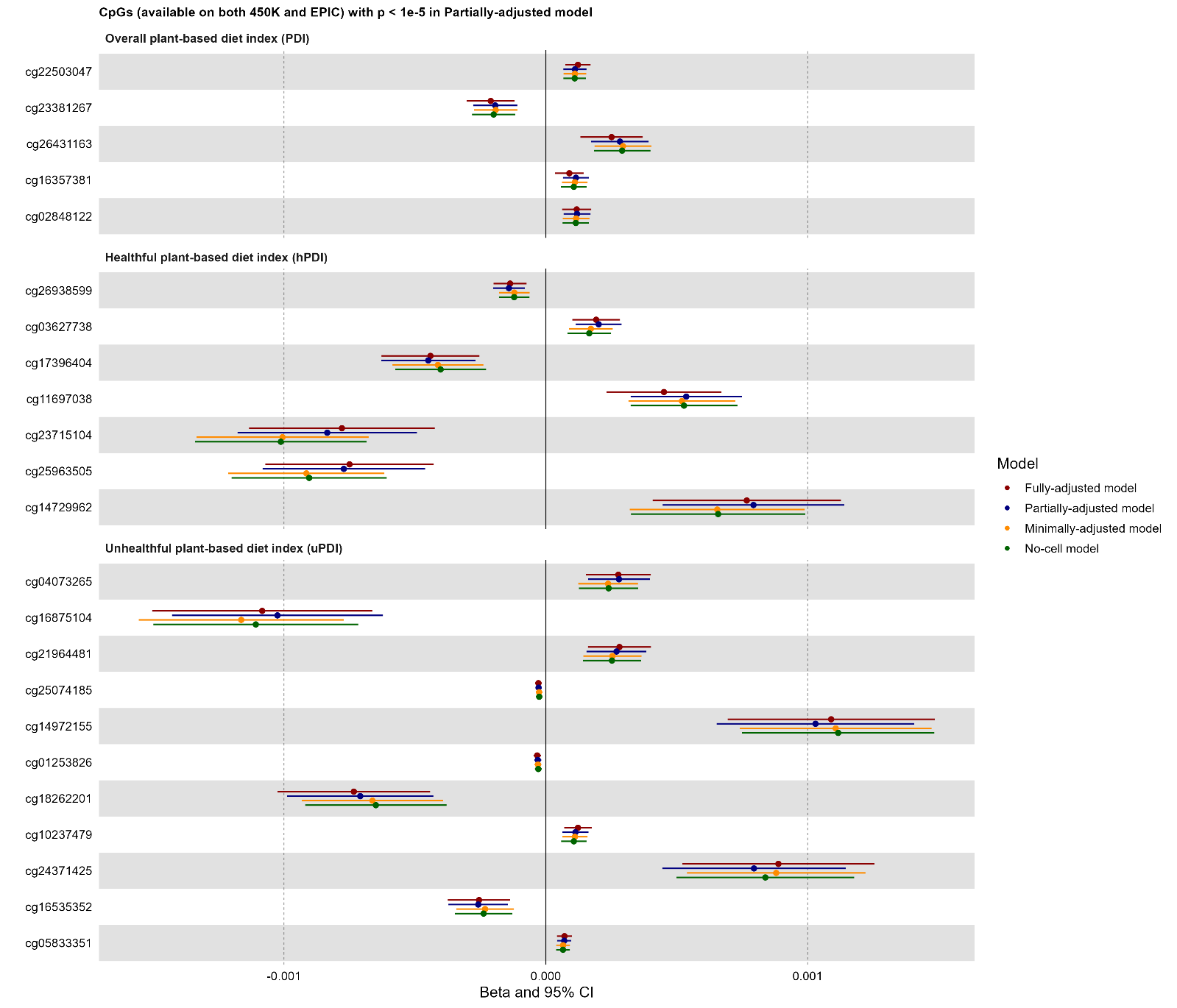

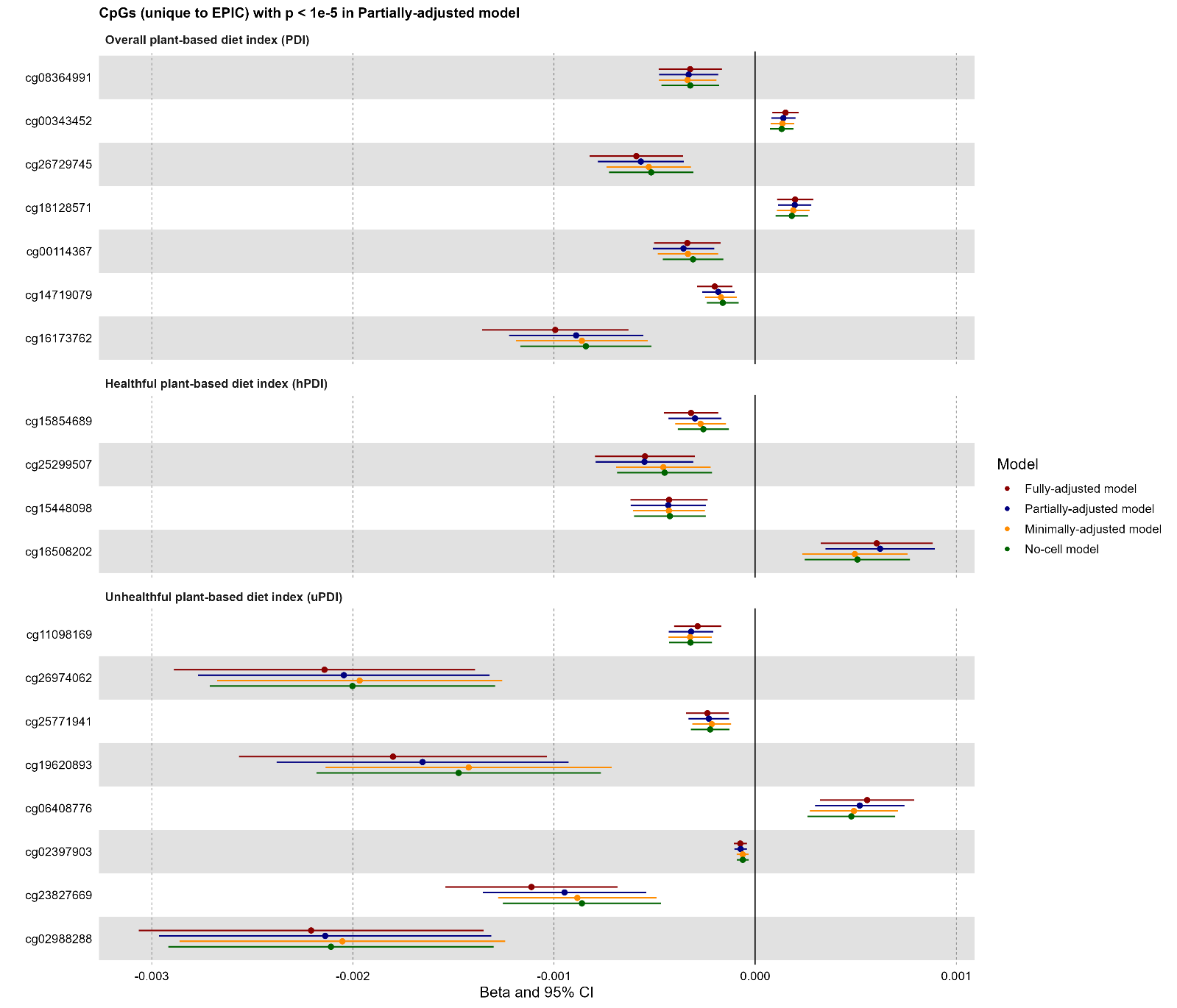

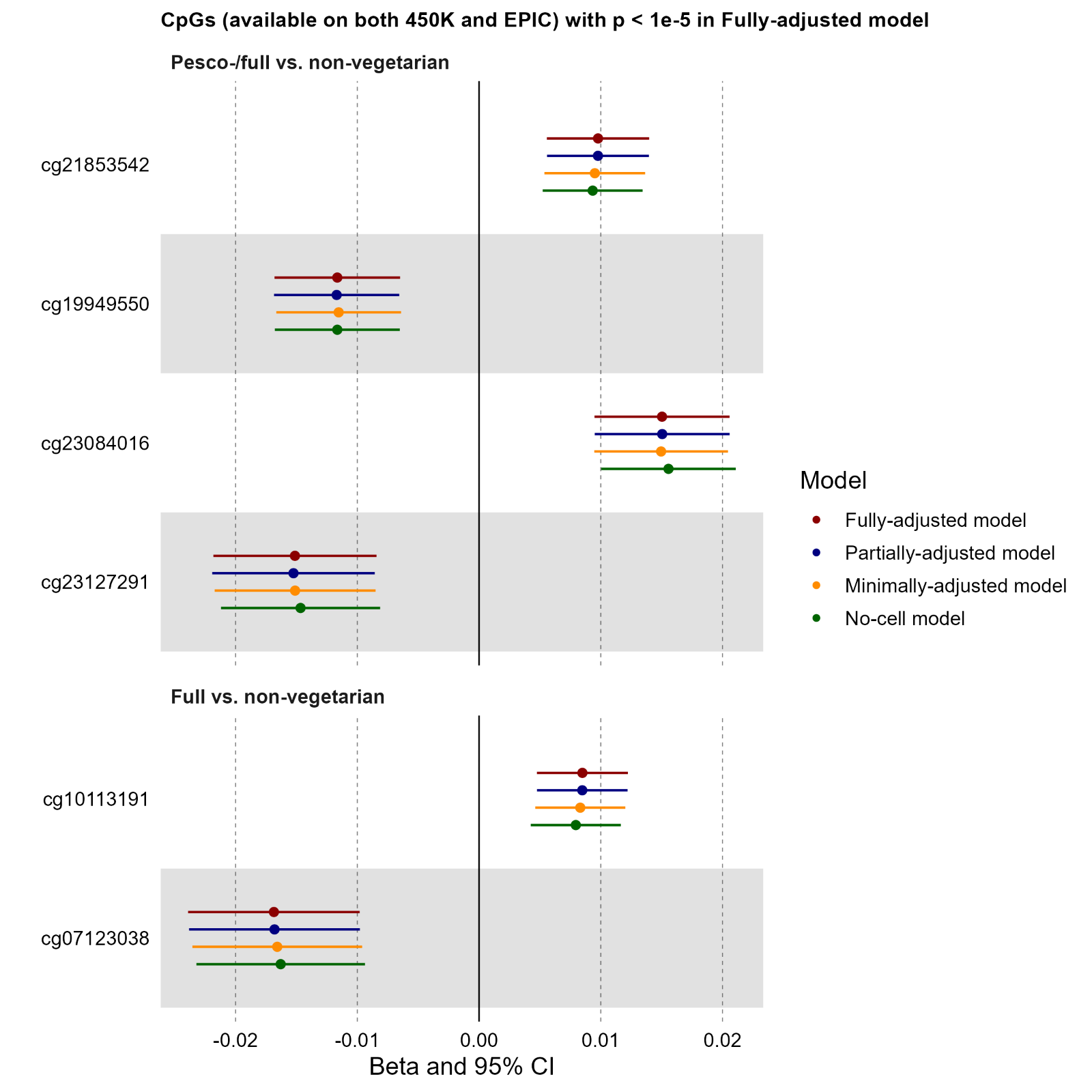

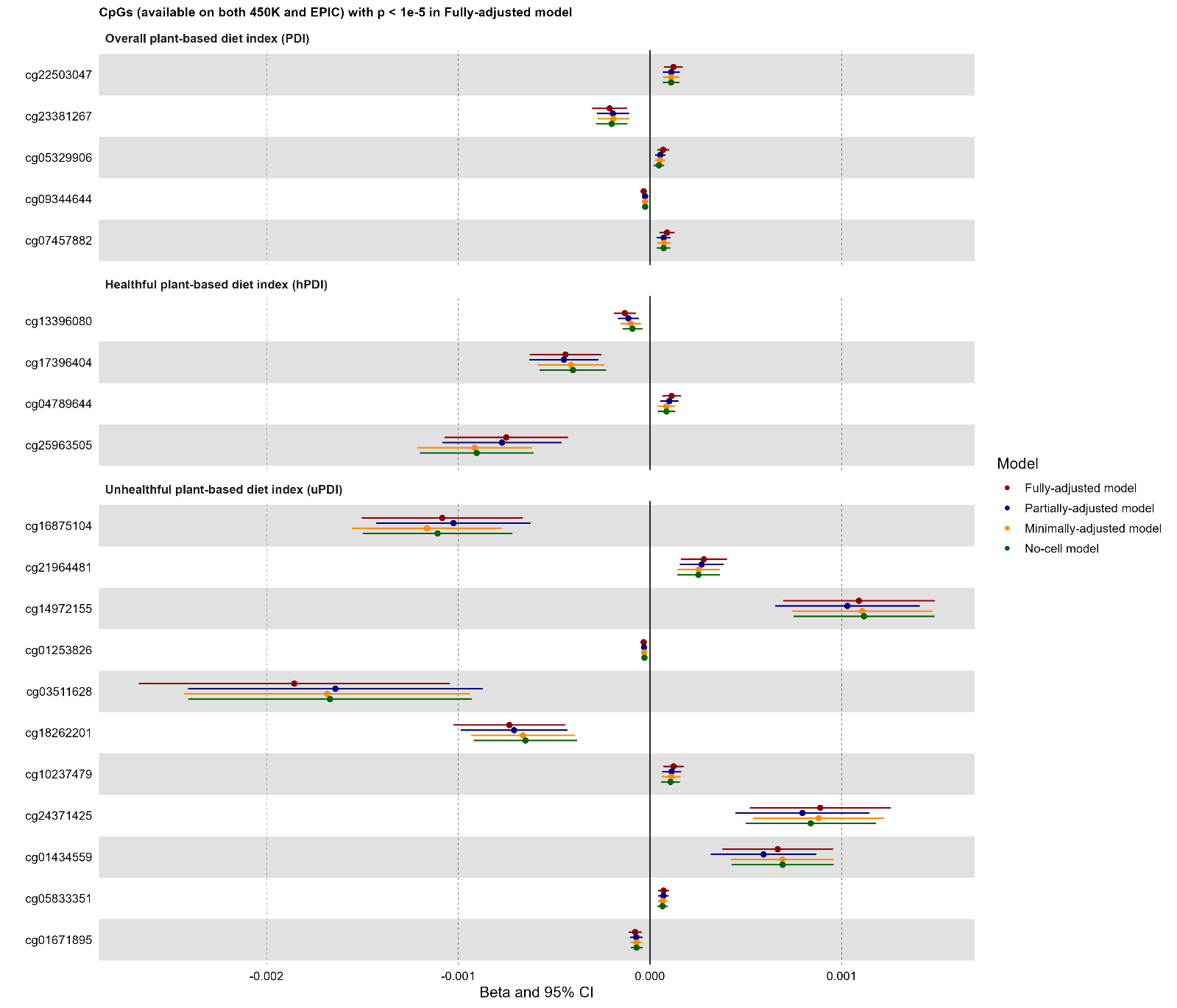

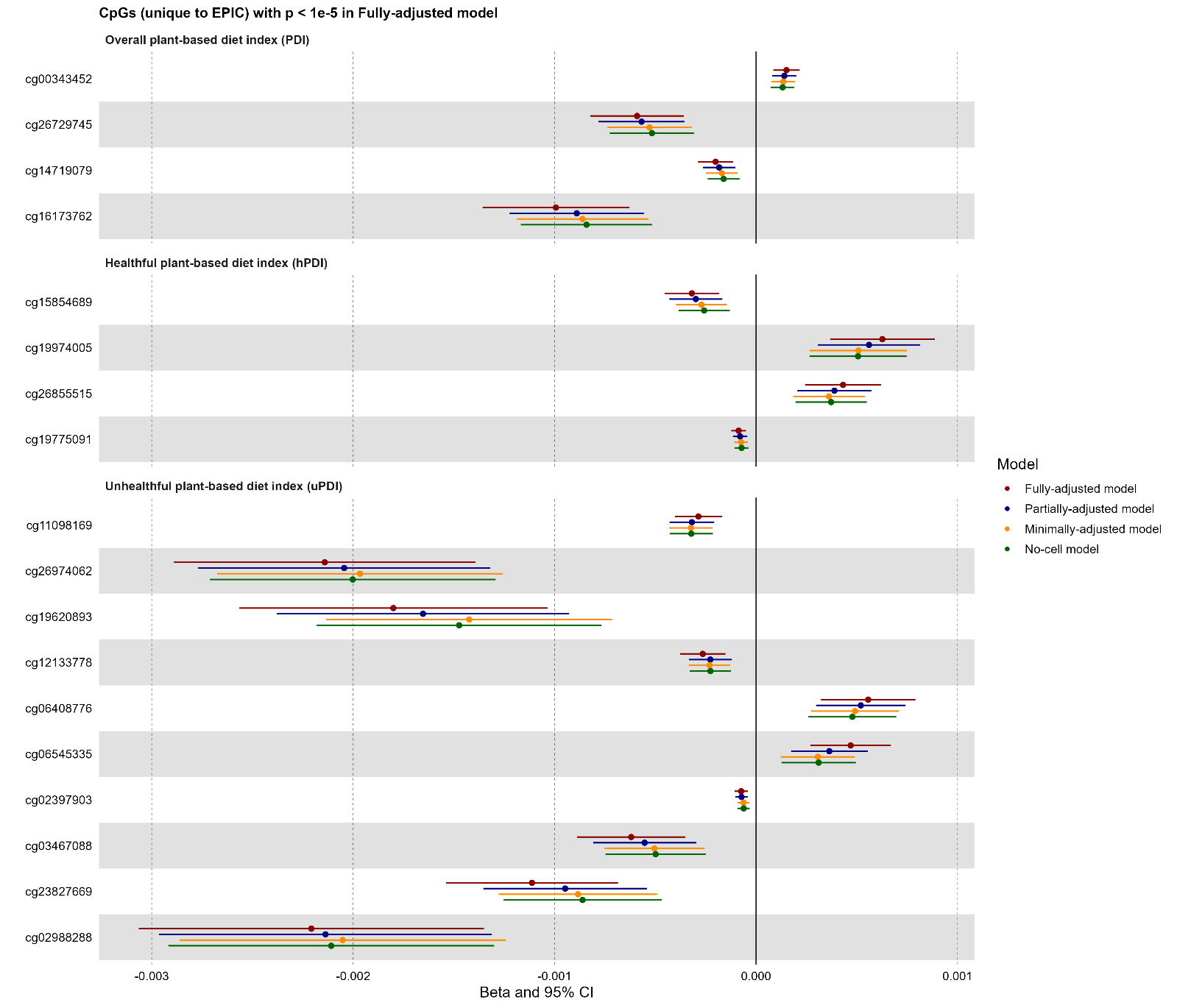

**Supplementary Figure 6. Comparison across different models for CpGs with nominal p-value < 1×10^-5^ from the partially and fully adjusted models.**

**No-cell model:** Adjusted for offspring sex and batch (as surrogate variables) only. **Minimally adjusted model:** No-cell model + adjusted for blood cell types. **Partially adjusted model:** Minimally adjusted model + adjusted for maternal age, educational attainment, parity, and maternal smoking during pregnancy. **Fully adjusted model:** Partially adjusted model + adjusted for maternal BMI, total energy intake, and dietary supplementation during pregnancy.

CpG, cytosine-phosphate-guanine. CI, confidence interval. PDI, plant-based diet index. hPDI, healthful plant-based diet index. uPDI, unhealthful plant-based diet index.

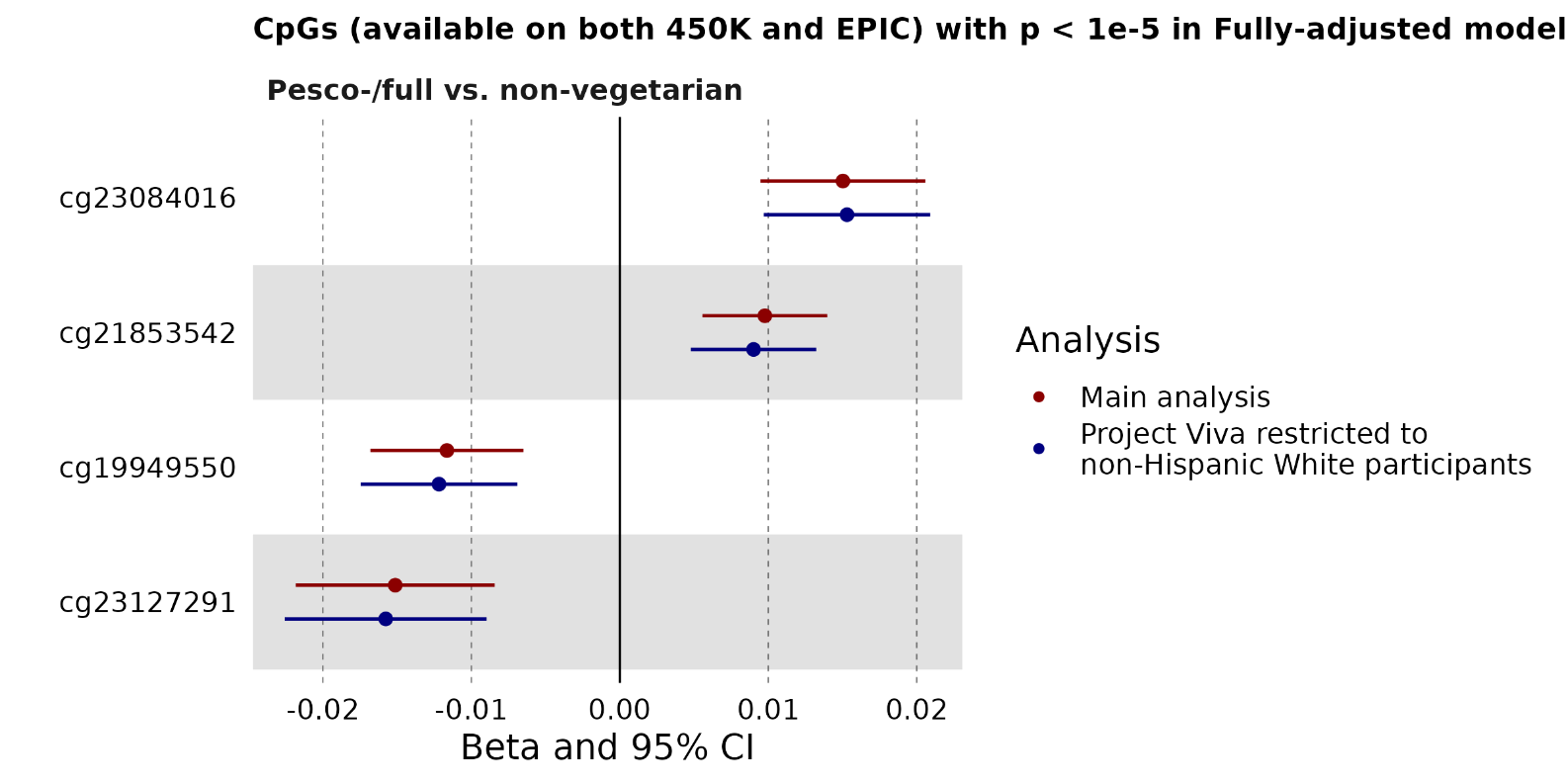

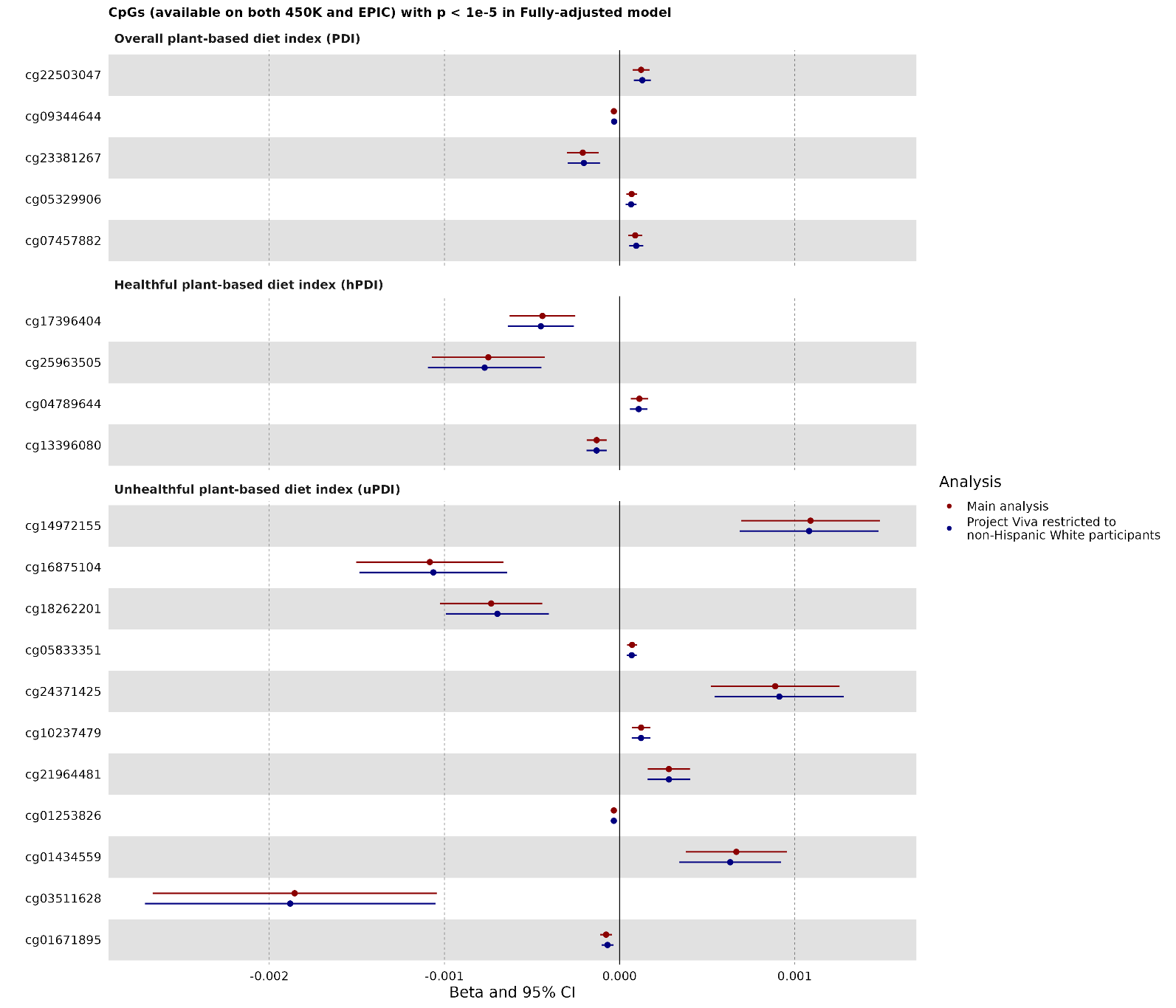

**Supplementary Figure 7. Comparison of EWAS meta-analysis results with and without restricting Project Viva to White participants.**

For CpGs available on both 450K and EPIC arrays with nominal p-value < 1×10^-5^ in the fully adjusted model in the main analysis.

Main analysis: Project Viva included all participants (N = 443). Restricted analysis: Project Viva restricted to non-Hispanic White participants (N = 328), with all other studies unchanged. The “full vegetarian vs. non-vegetarian” analysis and probes unique to the EPIC array are not shown, as Project Viva did not contribute to them.

CpG, cytosine-phosphate-guanine. CI, confidence interval. PDI, plant-based diet index. hPDI, healthful plant-based diet index. uPDI, unhealthful plant-based diet index.

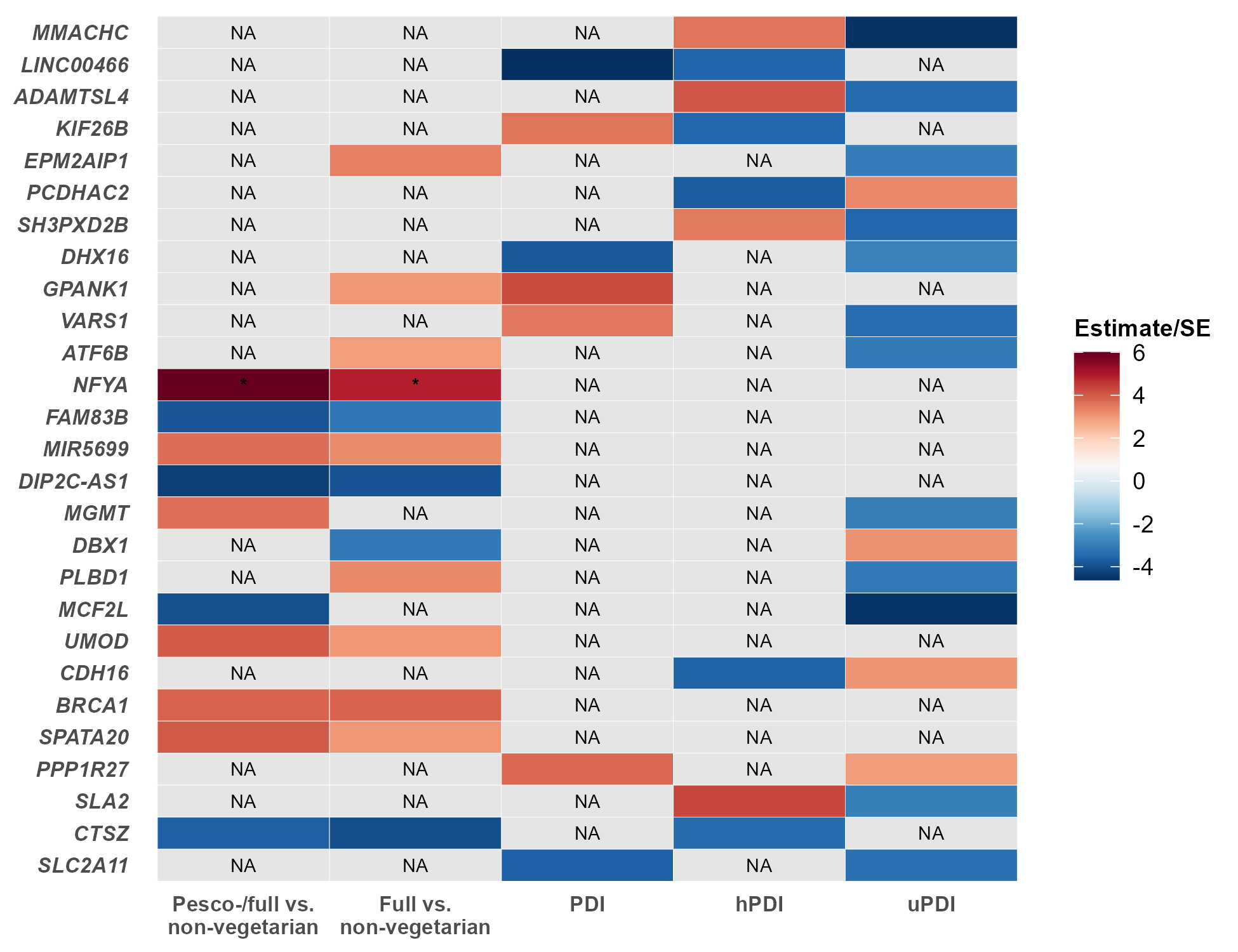

**Supplementary Figure 8. Heatmap of overlapping genes annotated to top DMRs at the 5% FDR level across five exposures.**

* Bonferroni-adjusted p-value < 0.05.

Rows correspond to gene symbols for which at least one DMR reached FDR-adjusted p-value < 0.05 in two or more exposures; genes are ordered from top to bottom by chromosome and genomic position.

DMR, differentially methylated region. FDR, false discovery rate. PDI, plant-based diet index. hPDI, healthful plant-based diet index. uPDI, unhealthful plant-based diet index. SE, standard error. NA, not available (i.e., there was no DMR with FDR-adjusted p-value < 0.05 mapped to this gene for this exposure).

**Pesco-/full vegetarian vs. non-vegetarian** | *Top CpGs with nominal p-value < 1×10^-5^*

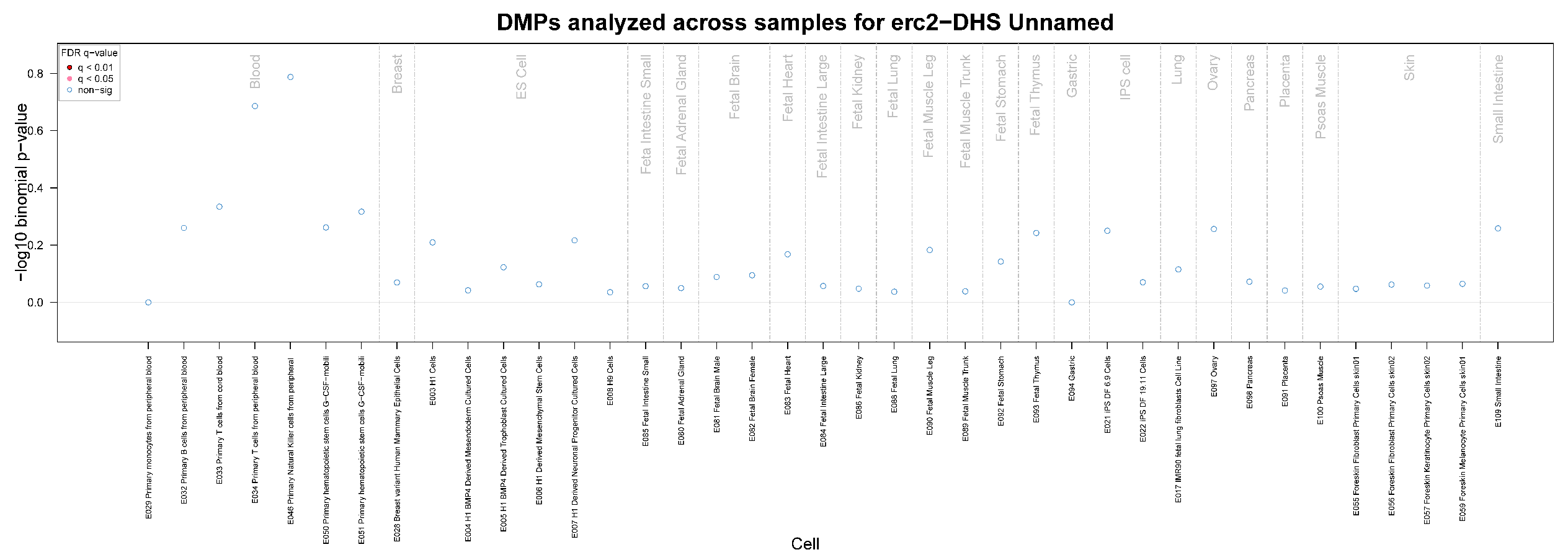

**Pesco-/full vegetarian vs. non-vegetarian** | *CpGs in top DMRs with FDR-adjusted p-value < 0.05*

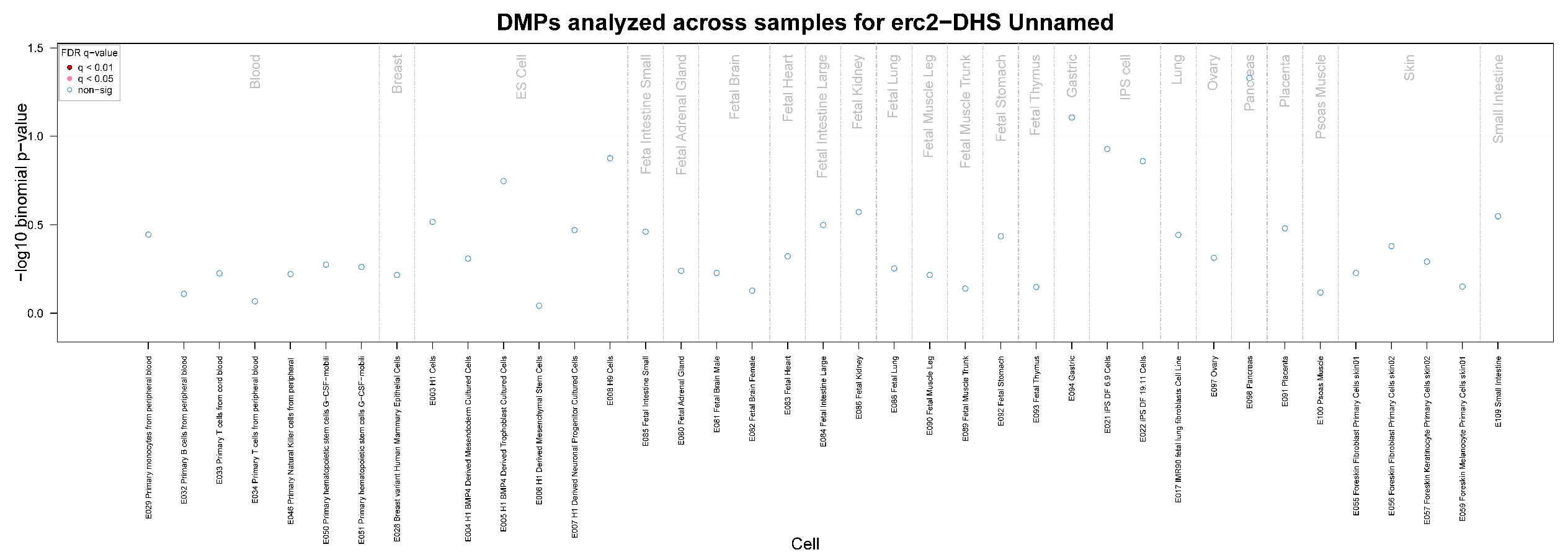

**Full vegetarian vs. non-vegetarian** | *Top CpGs with nominal p-value < 1×10^-5^*

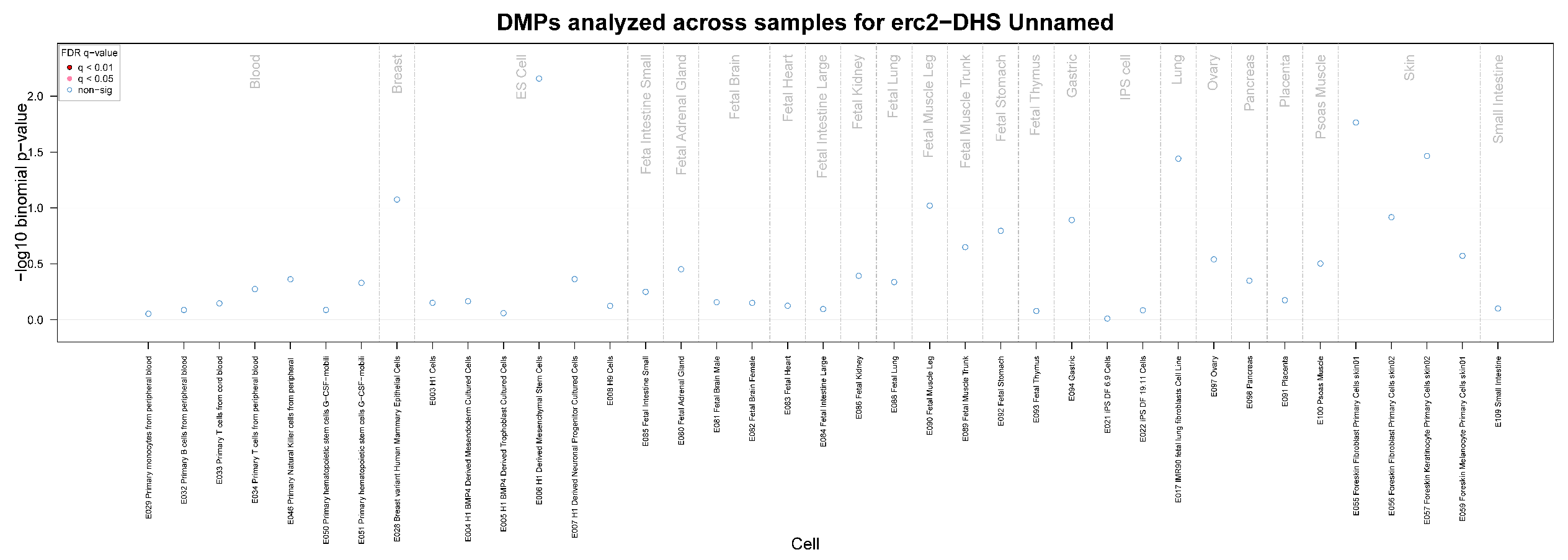

**Full vegetarian vs. non-vegetarian** | *CpGs in top DMRs with FDR-adjusted p-value < 0.05*

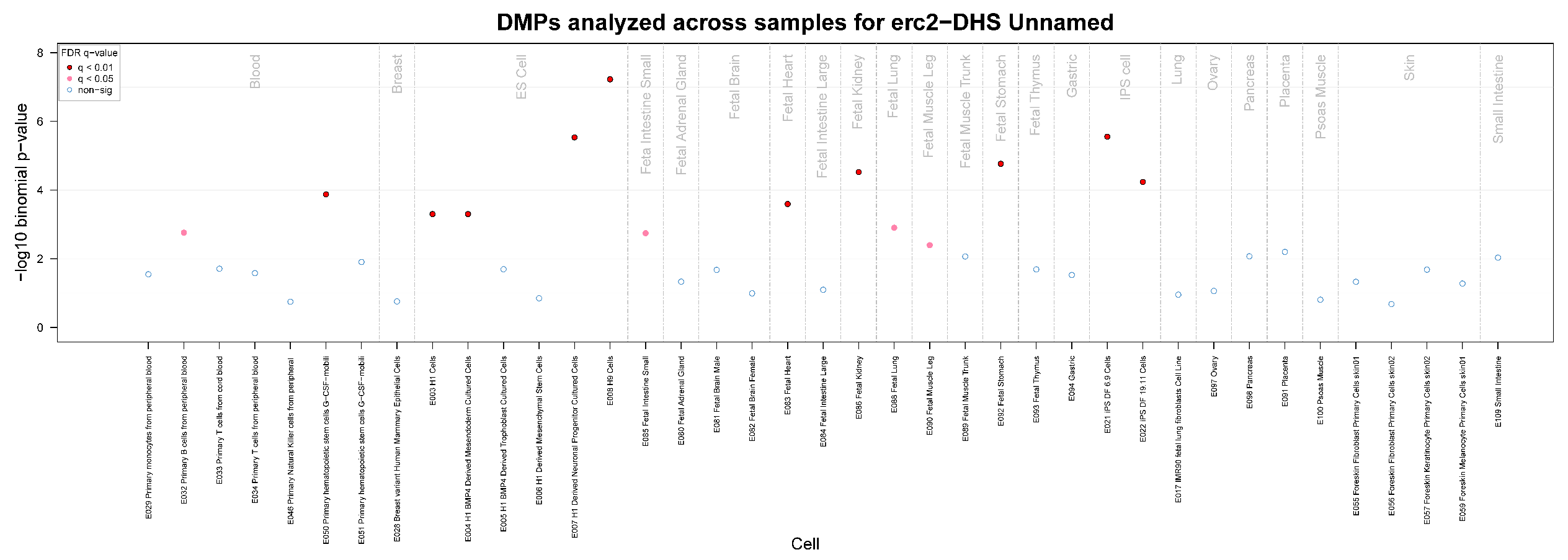

**Overall plant-based diet index (PDI)** | *Top CpGs with nominal p-value < 1×10^-5^*

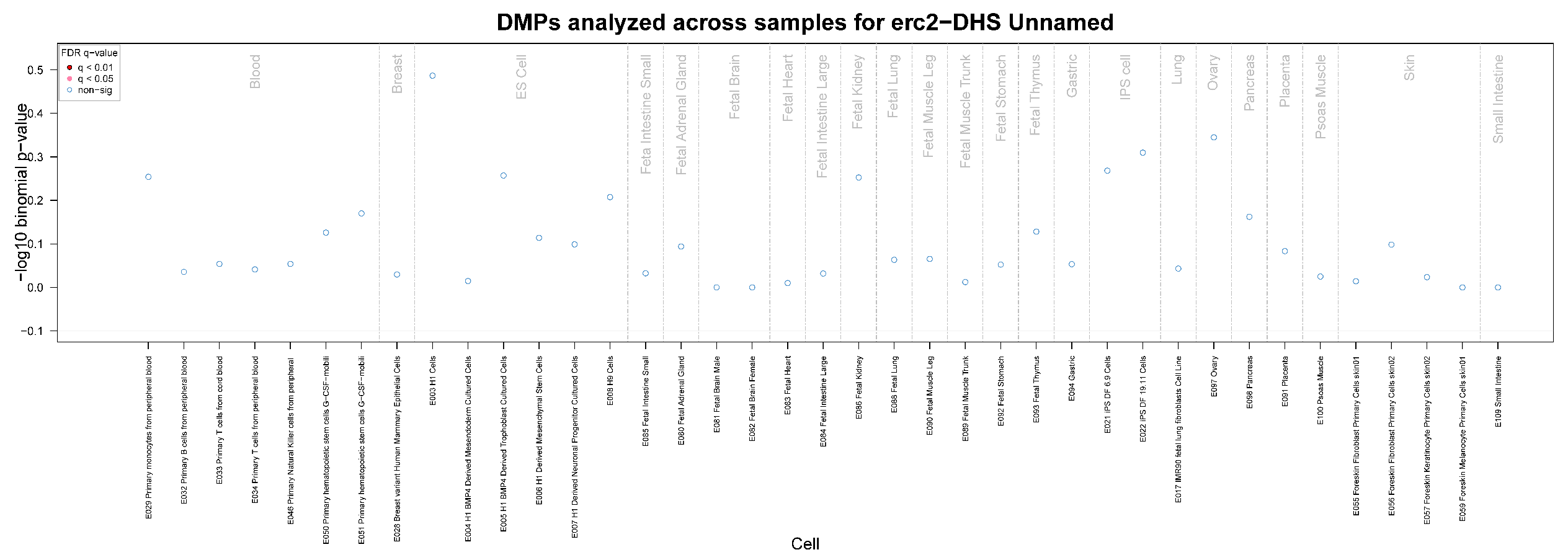

**Overall plant-based diet index (PDI)** | *CpGs in top DMRs with FDR-adjusted p-value < 0.05*

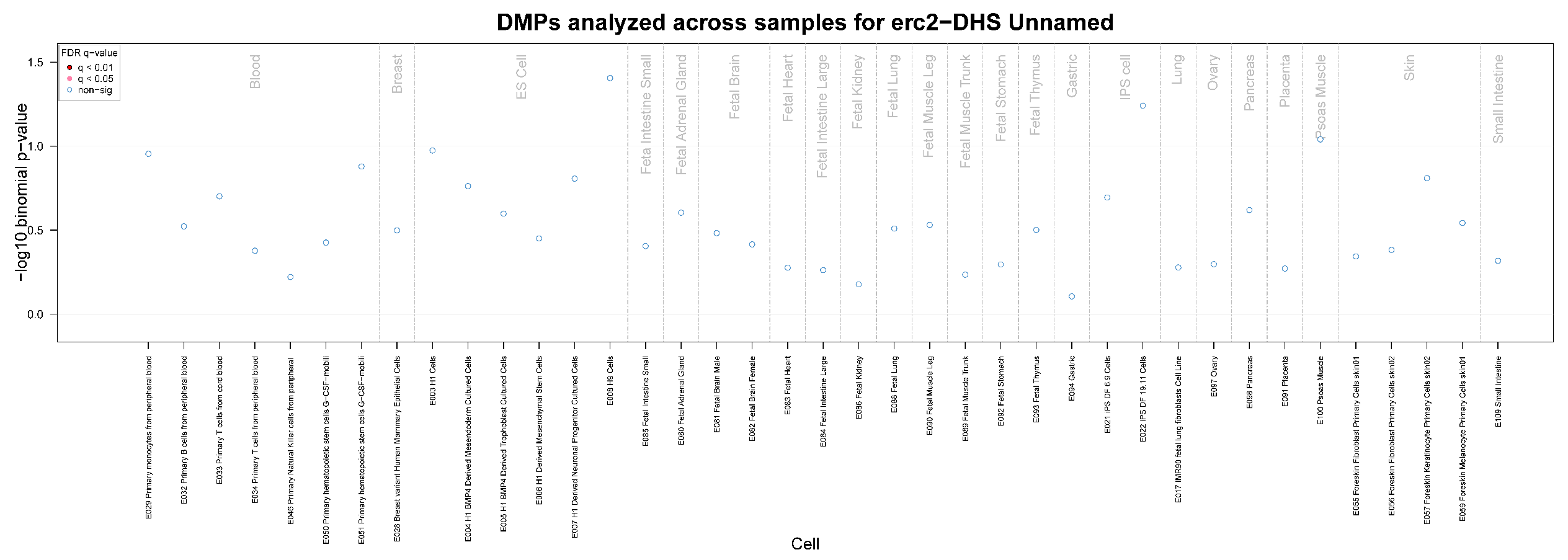

**Healthful plant-based diet index (hPDI)** | *Top CpGs with nominal p-value < 1×10^-5^*

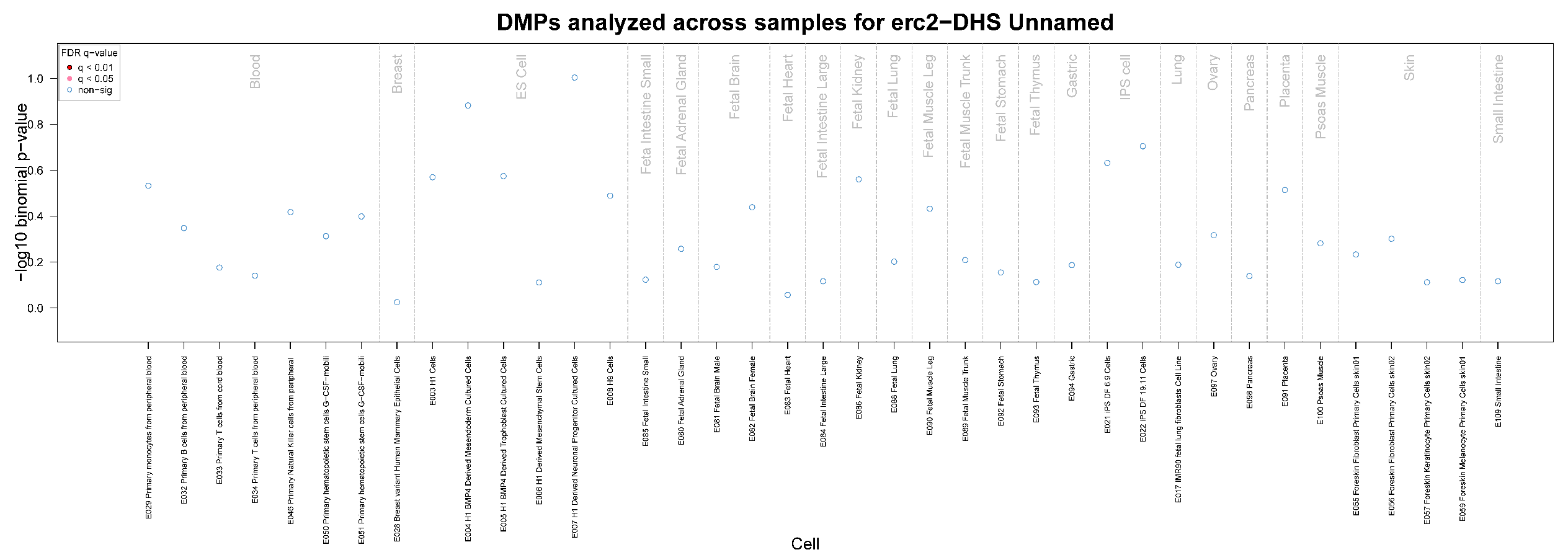

**Healthful plant-based diet index (hPDI)** | *CpGs in top DMRs with FDR-adjusted p-value < 0.05*

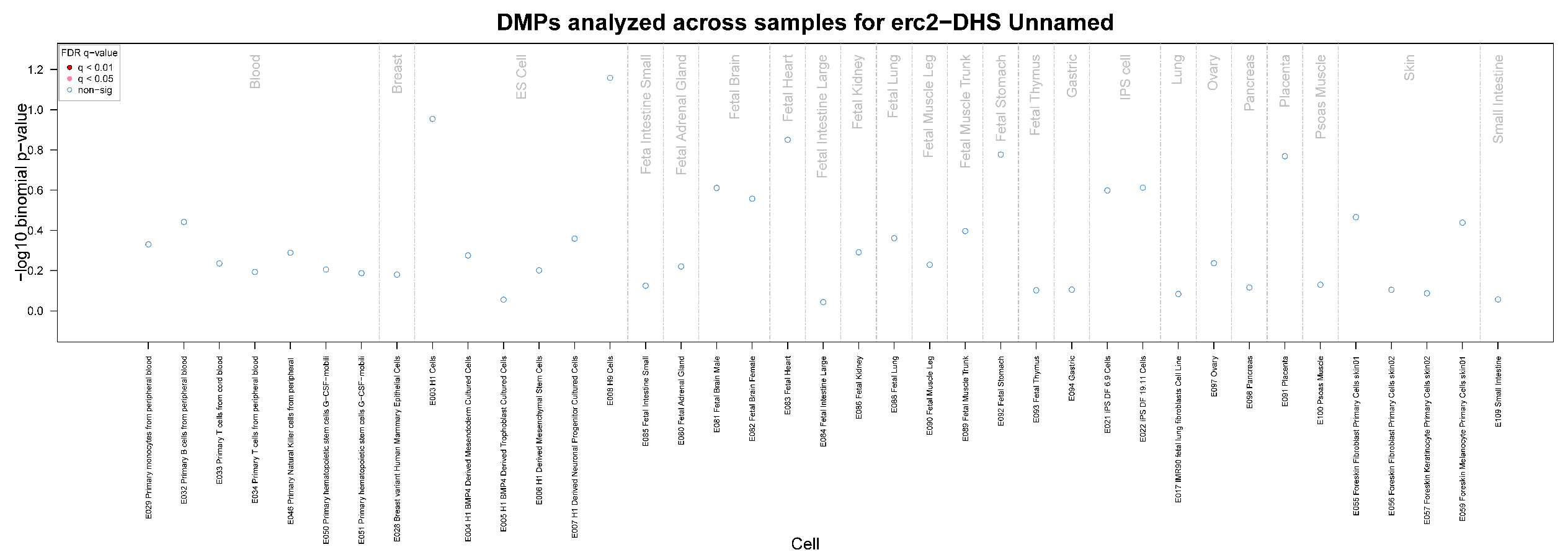

**Unhealthful plant-based diet index (uPDI)** | *Top CpGs with nominal p-value < 1×10^-5^*

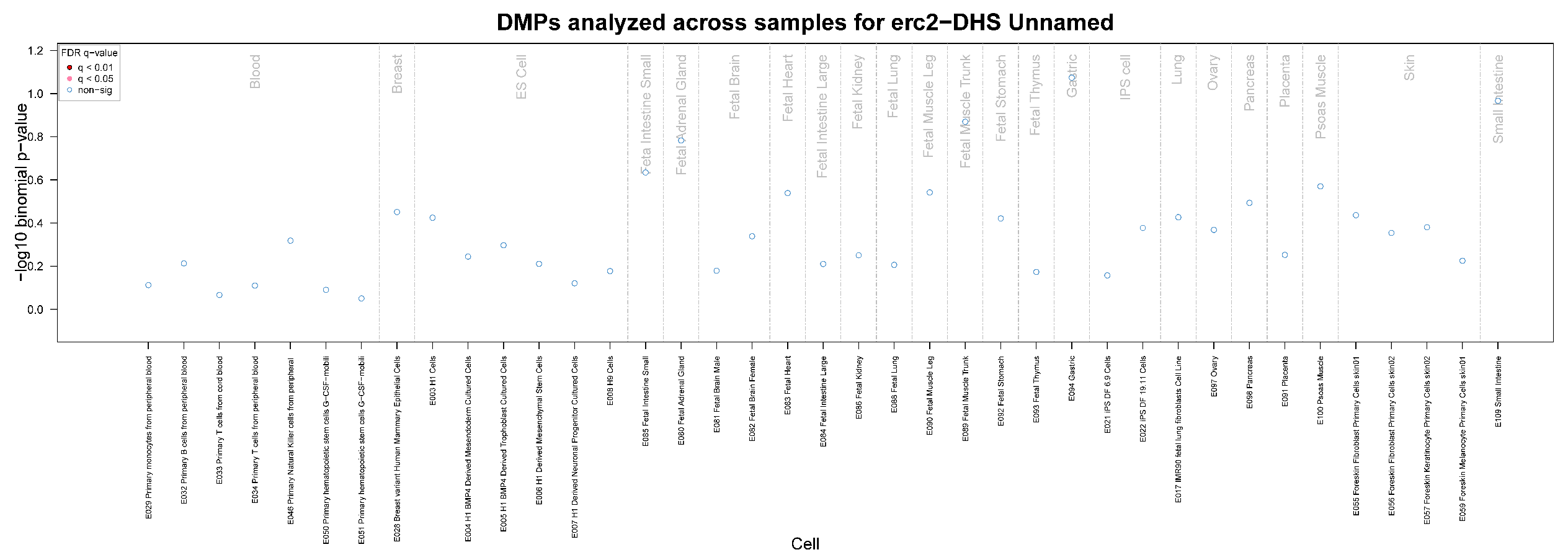

**Unhealthful plant-based diet index (uPDI)** | *CpGs in top DMRs with FDR-adjusted p-value < 0.05*

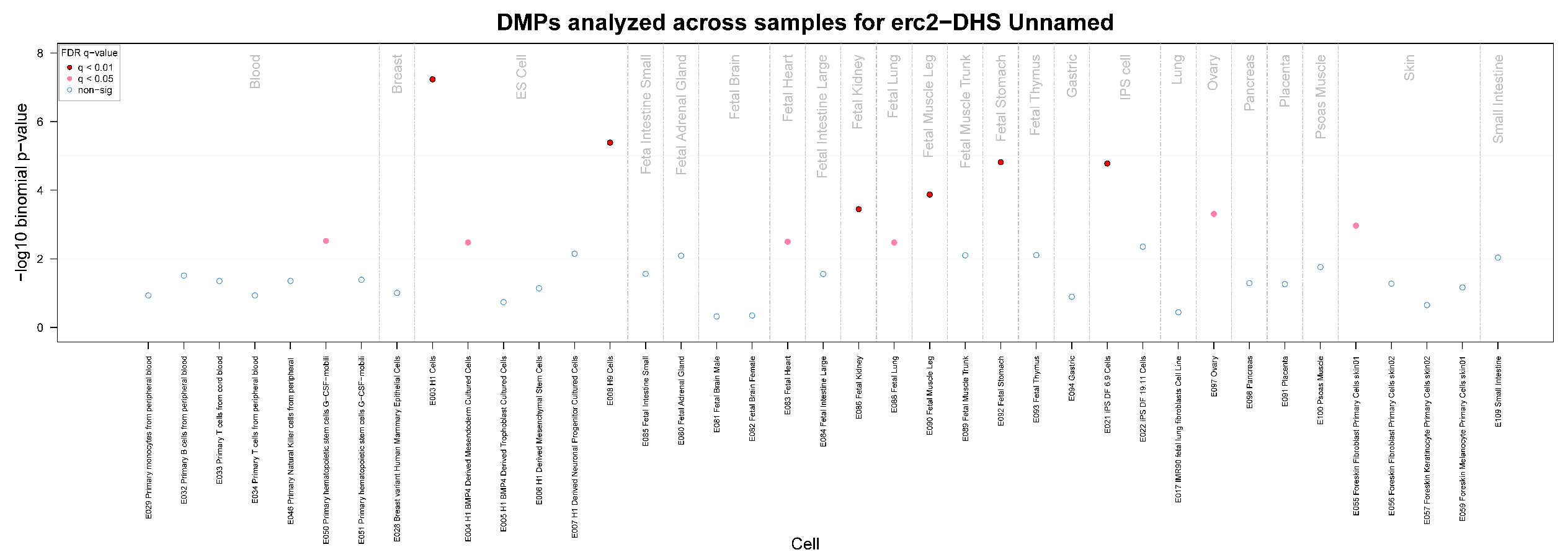

**Supplementary Figure 9. Cell- and tissue-specific DNase-I-hypersensitive-site enrichment for top CpGs and DMRs.**

Enrichment analyses were run on eFORGE 2.0 (<https://eforge.altiusinstitute.org/>), with default options (platform: Illumina 850k EPIC array; database: Consolidated Roadmap Epigenomics – DHS; proximity: 1kb window; background repetitions: 1000; significance threshold: 0.01 (strict) and 0.05 (marginal)).

Dots represent the -log10 binomial p-value for overlap between the input CpGs and DHS peaks in a given Roadmap Epigenomics biosample; colours denote FDR-adjusted significance (red q < 0.01, pink q < 0.05, blue = non-significant).

Grey dashed lines separate broad tissue groups annotated by eFORGE.

**From left to right on x-axis:** (1) E029 Primary monocytes from peripheral blood, (2) E032 Primary B cells from peripheral blood, (3) E033 Primary T cells from cord blood, (4) E034 Primary T cells from peripheral blood, (5) E046 Primary Natural Killer cells from peripheral, (6) E050 Primary hematopoietic stem cells G-CSF-mobili, (7) E051 Primary hematopoietic stem cells G-CSF-mobili, (8) E028 Breast variant Human Mammary Epithelial Cells, (9) E003 H1 Cells, (10) E004 H1 BMP4 Derived Mesendoderm Cultured Cells, (11) E005 H1 BMP4 Derived Trophoblast Cultured Cells, (12) E006 H1 Derived Mesenchymal Stem Cells, (13) E007 H1 Derived Neuronal Progenitor Cultured Cells, (14) E008 H9 Cells, (15) E085 Fetal Intestine Small, (16) E080 Fetal Adrenal Gland, (17) E081 Fetal Brain Male, (18) E082 Fetal Brain Female, (19) E083 Fetal Heart, (20) E084 Fetal Intestine Large, (21) E086 Fetal Kidney, (22) E088 Fetal Lung, (23) E090 Fetal Muscle Leg, (24) E089 Fetal Muscle Trunk, (25) E092 Fetal Stomach, (26) E093 Fetal Thymus, (27) E094 Gastric, (28) E021 iPS DF 6.9 Cells, (29) E022 iPS DF 19.11 Cells, (30) E017 IMR90 fetal lung fibroblasts Cell Line, (31) E097 Ovary, (32) E098 Pancreas, (33) E091 Placenta, (34) E100 Psoas Muscle, (35) E055 Foreskin Fibroblast Primary Cells skin01, (36) E056 Foreskin Fibroblast Primary Cells skin02, (37) E057 Foreskin Keratinocyte Primary Cells skin02, (38) E059 Foreskin Melanocyte Primary Cells skin01, (39) E109 Small Intestine.

CpG, cytosine-phosphate-guanine. DMR, differentially methylated region. FDR, false discovery rate. ES, embryonic stem (cell). IPS, induced pluripotent stem (cell). PDI, plant-based diet index. hPDI, healthful plant-based diet index. uPDI, unhealthful plant-based diet index. eFORGE, experimentally-derived Functional element Overlap analysis of ReGions from EWAS. DHS, DNase-I-hypersensitive-site.
